# Disease-modifying therapy and gynecologic outcomes in women with multiple sclerosis: A reproduction and target trial emulation in TriNetX

**DOI:** 10.64898/2026.12.25.26371483

**Authors:** Anton Schmick, Ferdinand Otto, Ralf J. Ludwig, Philip Curman

## Abstract

**Background:** A previous TriNetX study, indexed irrespective of treatment start, reported higher risks of seven gynecologic outcomes in women with multiple sclerosis (MS) ever receiving disease-modifying therapies (DMTs).

**Objective:** To test whether these associations persist with aligned time zero and revised outcome definitions.

**Methods:** We reproduced the published analysis, revised it stepwise, compared new users of DMT classes and emulated a target trial of DMT initiation within 180 days of first recorded MS diagnosis. Hazard ratios (HRs) were pooled across calendar eras.

**Results:** The reproduction (89,213 women per group) yielded risk ratios of 1.22–1.61 (published, 1.23–1.52) and HRs of 0.90–1.16; negative controls showed the same pattern. After revision of design and codes, HRs were 0.72–1.23, and no confidence interval (CI) excluded 1. In the emulated trial (6,005 per group), the HR for any cervical abnormality was 1.18 (95% CI, 0.93–1.51). After multiplicity correction, no published class comparison was reproduced. Higher-efficacy, mainly anti-CD20, therapies were associated with more frequent vulvovaginitis than other DMTs (HR 1.41; 95% CI, 1.18–1.70).

**Conclusion:** The published excess risks largely reflected unequal follow-up, time zero and outcome coding. After revision, estimates for any cervical abnormality were close to 1 (upper CI limits near 1.5). The vulvovaginitis association is exploratory and needs confirmation.

## Introduction

Multiple sclerosis (MS) affects an estimated 2.8 million people worldwide. Women are twice as likely as men to live with MS, and the mean age at diagnosis is 32 years.^1^ Many women receive disease-modifying therapies (DMTs) that deplete B cells or alter lymphocyte trafficking during the years in which cervical screening is recommended. Gynecologic infections have received less attention in DMT safety monitoring than other infections.^2^ A registry cohort, pharmacovigilance data and case reports have raised signals for abnormal cervical screening, human papillomavirus (HPV)-related disease and inflammatory vaginitis,^3–5^ whereas a single-center comparison found similar rates of inflammatory vaginitis with B-cell depleting and other DMTs.^6^

Balshi et al. reported from a retrospective TriNetX cohort that women with MS who had ever received a DMT had higher risks of seven gynecologic outcomes, including cervical dysplasia, HPV positivity, genital herpes and vulvovaginitis, than matched women who had not (57,761 per group; risk ratios 1.23–1.52).^7^ Risks were higher with moderate- or high-category than with low-category drugs, and the authors advised cervical screening according to guidelines for immunocompromised women.^7,8^ As noted elsewhere (Schmick et al., letter submitted), both groups were indexed at a visit after MS diagnosis, irrespective of when treatment started, and exposure was assigned using information from the whole record. Treated women thus contributed their untreated years and events to the DMT group, whereas women with short records had less opportunity to start treatment and were counted as untreated.^9^ This introduces immortal time bias toward harm with DMT, and risk ratios, unlike a time-to-event analysis, do not capture the resulting difference in follow-up (6.84 vs 5.45 years). Several outcome definitions included codes generated by testing itself, and the propensity model contained no measure of MS activity or healthcare use.

Whether starting a DMT, or the choice of DMT class, changes the risk of recorded gynecologic disease remains unclear. Because TriNetX supports new-user cohorts, landmark follow-up and Kaplan–Meier analysis,^10^ the question can be reexamined with the same data source. Here, we reproduced the published analysis and revised its design and outcome codes in steps (Part A), tested each published class comparison in new users of a first DMT class (Part B), and emulated a target trial of DMT initiation within 180 days of a first recorded MS diagnosis versus no initiation (Part C).^11^ We hypothesized that the published excess risks reflect unequal follow-up and outcome coding. Part C is the primary analysis; the drug-level comparisons are exploratory.

## Methods

### Data source and study oversight

TriNetX is a federated network of electronic health records from healthcare organizations (HCOs) that returns aggregate results.^10,12^ Part A used the Global Collaborative Network (185–188 of 198 HCOs, about 228 million patients), because the published analysis included HCOs outside the United States.^7^ Parts B and C used the US Collaborative Network (75 of 78 HCOs, about 148.7 million patients), because several outcome codes are US-specific. Main analyses ran in October 2026, post hoc analyses in November, and the remaining sensitivity analyses and a repeat of the main Part C analysis in December. The study protocol with dated amendments and the analysis scripts are deposited at https://doi.org/10.5281/zenodo.25609864. The report follows the STROBE, RECORD-PE and TARGET statements.^13–15^

### Part A: reproduction and stepwise revision

The reproduction followed the published methods (Figure 1):^7^ women aged 21–65 years with an MS code (ICD-10-CM G35) in 2010–2025 and at least three healthcare visits, any of the 34 published DMT codes (Supplementary Table S1) ever versus never, and index at the first MS code recorded at age 21–65 years, the query equivalent of the published first post-diagnosis visit in this age range. Human immunodeficiency virus (HIV) infection, organ transplantation and family history of genital cancer were excluded, matching used the published covariates over the whole prior record, and the published outcome codes were counted from day 1 to day 5844, with prior events excluded for cervical cancer only. Risk ratios and hazard ratios (HRs) came from the same matched cohorts. The visit requirement and marital status were added after all other results had been seen.

**Figure 1.**
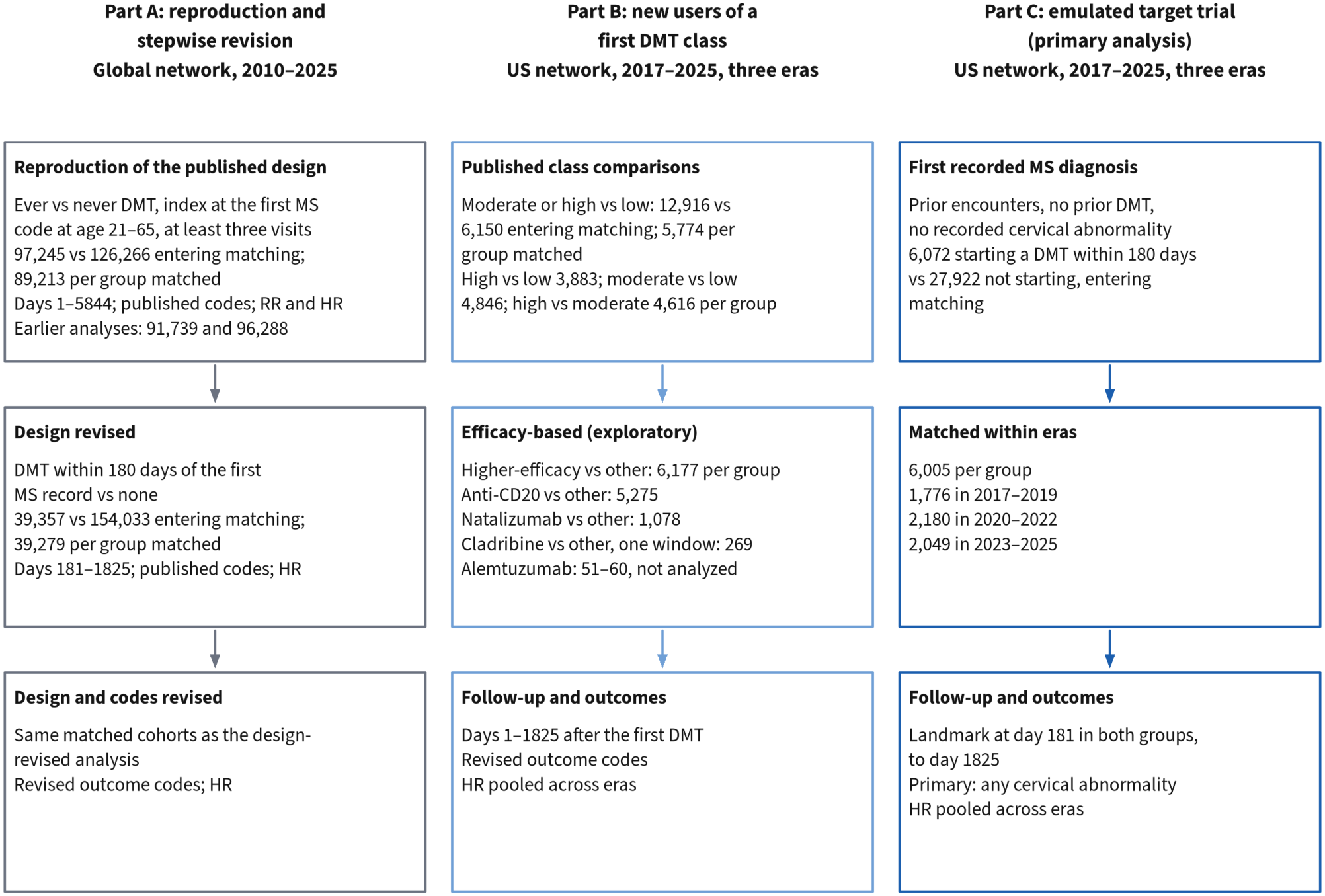
Design and cohorts of the three parts of the study. Counts are women entering propensity score matching and women matched per group, from the TriNetX analyses of record. Earlier analyses (Part A): the reproduction without marital status in the matching (91,739 per group) and, in addition, without the visit requirement (96,288 per group; Supplementary Table S5). DMT, disease-modifying therapy; HR, hazard ratio; MS, multiple sclerosis; RR, risk ratio.

The design-revised analysis (A1) applied the Part C design (Supplementary Table S2) to women with a first MS record in 2010–2025, in one window, with 83 matching characteristics (Supplementary Table S3). To stay close to the published population, we did not require prior encounters or exclude women with a cervical history. A1 used the published outcome codes and A2 the revised codes in the same matched cohorts, with prior events excluded for every gynecologic outcome.

### Eligibility in Parts B and C

Women aged 21–65 years at index with a recorded MS diagnosis (G35, including its October 2025 subcodes) were eligible if they had an encounter 365–1,095 days and one 1–364 days before index; no future visit was required. Exclusions were any earlier study DMT, mitoxantrone or immunomodulatory-therapy marker, HIV infection, organ transplantation, family history of genital cancer, acquired absence of the cervix, alternative indications for the study drugs and their oncology formulations through index, and other immunosuppressants in the year before index. Index dates fell in three calendar eras (2017–2019, from 1 April 2017; 2020–2022; and 2023–2025), which were analyzed separately. Women with a recorded cervical abnormality through index were excluded before matching: any abnormality in Part C, and high-grade dysplasia or cytology, carcinoma in situ, cervical cancer or a history of dysplasia in Part B (Supplementary Table S1). For gynecologic outcomes and herpes zoster, women with a record before the outcome window were removed from that outcome’s analysis after matching.

### Part B: new users of a first DMT class

Part B compared new users of DMT classes, indexed at the first recorded study DMT (day 0) and followed from day 1 to day 1825.^16^ Each woman was classified by her first DMT; women starting drugs from both compared groups on the same day were excluded, and later switches were not considered. The classes were the categories of Balshi et al.:^7^ low (glatiramer acetate, interferons beta, teriflunomide), moderate (natalizumab, sphingosine-1-phosphate receptor modulators, fumarates, cladribine, alemtuzumab) and high (anti-CD20 therapies). We also compared higher-efficacy drugs (anti-CD20 therapies, natalizumab, cladribine, alemtuzumab), pooled and individually, with all other DMTs. Drug-level cohorts required at least 200 women, so alemtuzumab was not analyzed and cladribine was compared in one 2017–2025 window; era-specific cladribine runs, released after other results had been seen, are in the supplement.

### Part C: DMT initiation versus no initiation

Part C emulated a target trial of DMT initiation after a first MS diagnosis (Supplementary Table S2).^11^ Index (day 0) was the first recorded G35 code in the network. The DMT group comprised women with a study DMT recorded within 180 days after day 0 (the classification period), and the comparison group women without. Follow-up began at a landmark on day 181 in both groups and ended at the first outcome, the last record or day 1825.

Because treatment was classified from information up to day 180 only, neither group contributed event-free time the other did not.^9^ Later initiators stayed in the comparison group, so the contrast is between initial treatment strategies. The prior-encounter requirement ensured at least 1 year of earlier network contact without an MS record.

### Covariates and matching

Covariates were chosen before outcome analyses as presumed causes of treatment choice, gynecologic risk or outcome detection. They were measured from 365 to 1 day before index and covered demographics, body mass index (BMI), smoking, social, sexual and reproductive history, HPV findings and vaccination, cervical screening, gynecological examination, hospital encounters and markers of MS activity (gait abnormality, relapse treatment, systemic corticosteroids). Because healthcare use affects both DMT receipt and detection, Part C added preventive-care contacts, vaccinations, optic neuritis and brain magnetic resonance imaging (MRI) (79 characteristics vs 61 in Part B; Supplementary Table S3).

Propensity scores were estimated by logistic regression, and women were matched 1:1 by greedy nearest-neighbor matching with a caliper of 0.1 pooled standard deviations, separately for each comparison and era.^10,12^ Balance was considered adequate at an absolute standardized mean difference (SMD) below 0.10.

### Outcomes

Outcomes were newly recorded diagnoses, with code lists that revised the published definitions (Supplementary Table S1).^7^ The Part C primary outcome was any cervical abnormality (dysplasia, abnormal cytology, carcinoma in situ or cancer). Secondary outcomes were cervical intraepithelial neoplasia grade 2 or higher (CIN2+), CIN2+ or high-grade cytology, cervical cancer, HPV positivity, anogenital warts, genital herpes, cervicitis, vulvovaginitis and Bartholin cyst or abscess. A broad definition of vulvovaginitis added candidal and trichomonal codes. Unsatisfactory smears, test records without results and benign uterine neoplasms were removed, and carcinoma in situ moved to cervical abnormality. Part B used the seven published outcomes in this revised form. CIN2+ was planned as the Part C primary outcome but, by a protocol rule set before outcome data were seen, was replaced because the DMT group alone had fewer than 96 events (14–32; half of the 191 needed to detect an HR of 1.5 with 80% power); the switch preceded any comparison between groups.

Herpes zoster served as a positive control outcome. Ankle sprain, impacted cerumen and uterine leiomyoma (not in the reproduction) served as negative control outcomes sensitive to disability, healthcare contact and gynecologic care, respectively.^17^ Care and detection were measured as the first recorded cervical screening, gynecological examination, colposcopy, screening mammogram, pregnancy and preventive visit during follow-up and, in Part C, on days 1–180.

### Statistical analysis

TriNetX gave the HR with 95% confidence interval (CI) from a Cox model, Kaplan–Meier estimates with censoring after the last record, and a proportionality test. Era-specific log HRs were pooled by fixed-effect inverse-variance weighting, and heterogeneity between eras was described by I^2^.^18^ TriNetX suppresses estimates with 10 or fewer events in a group; such eras were not pooled.

The primary test was the pooled Part C comparison for any cervical abnormality, at a two-sided significance level of 0.05. Benjamini–Hochberg-adjusted P values (q) were computed within four prespecified families: the nine Part C secondary outcomes, the published pooled class comparison (7 tests), the three published subgroup comparisons (21 tests) and the five efficacy-based comparisons (35 tests; Supplementary Table S4).^19^ Tests without an estimate, including all seven for alemtuzumab, entered with P=1. Part A, care, detection and control outcomes, sensitivity analyses and post hoc secondary analyses (later DMT initiation, second MS code, broad vulvovaginitis definition in Part B and ocrelizumab versus ofatumumab) were descriptive or exploratory and uncorrected. Pooling and correction used R 4.6.1 and 4.5.3 (meta 8.5-0).

## Results

### Part A: reproduction and stepwise revision

The reproduction included 97,245 women with and 126,266 without a recorded DMT; 89,213 per group were matched (largest SMD 0.030), more than published (57,761), consistent with more contributing HCOs (185 vs 105). Risk ratios for the seven published outcomes were 1.22–1.61 (published, 1.23–1.52), whereas HRs in the same cohorts were 1.16 (95% CI, 1.11–1.22) for HPV positivity, 1.10 (1.05–1.16) for cervical dysplasia and 0.90–1.00 for the other five outcomes (Figure 2; Supplementary Table S5). For the negative control outcomes, risk ratios were 1.24 (1.17–1.32) for ankle sprain and 1.44 (1.37–1.52) for impacted cerumen, and HRs were 0.89 (0.84–0.94) and 1.00 (0.95–1.05).

**Figure 2.**
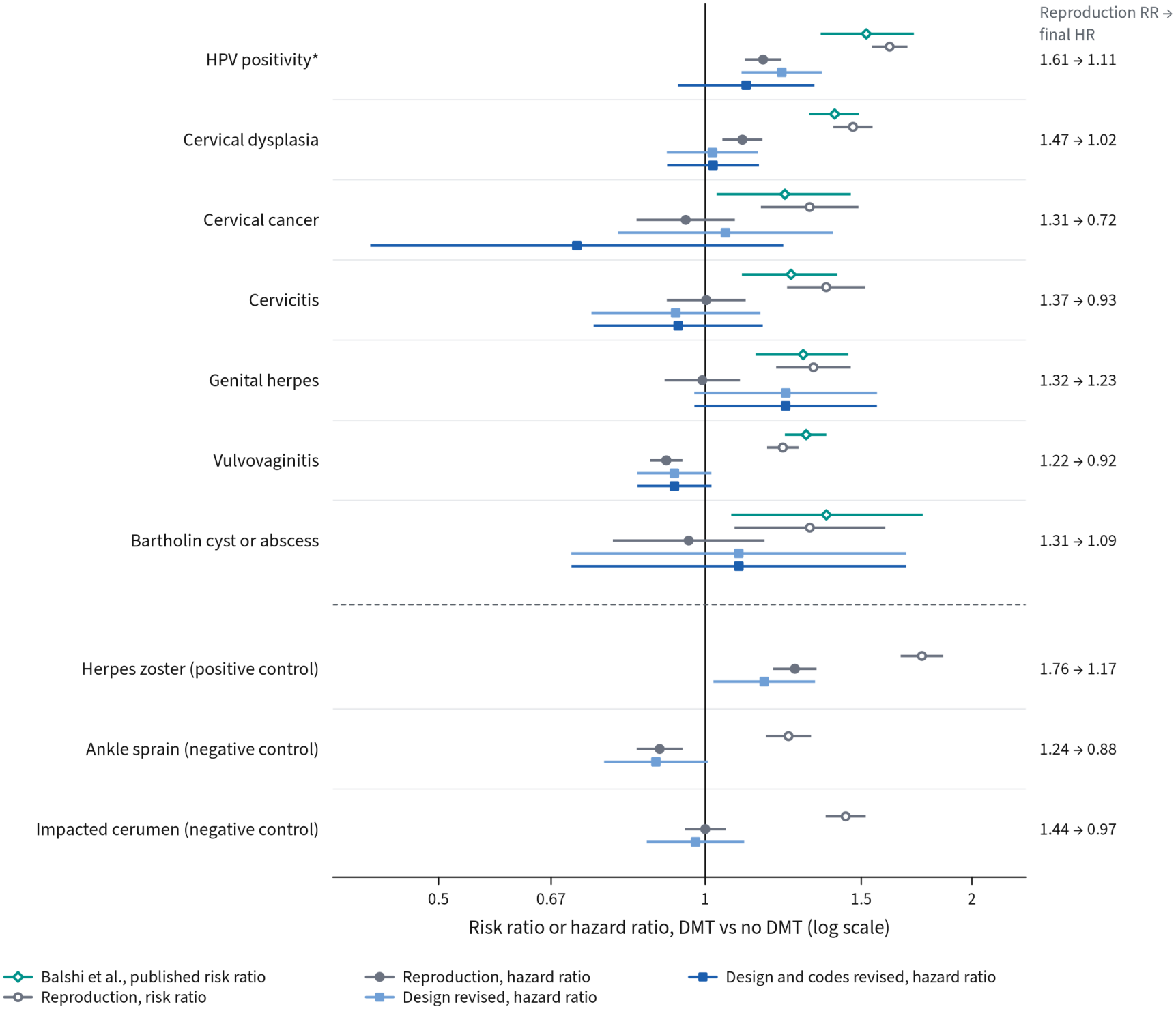
Part A: from the published risk ratios to design- and code-revised hazard ratios. For each outcome, markers show the published risk ratio of Balshi et al.,^7^ the risk ratio and the hazard ratio of the reproduction (women with at least three healthcare visits, matched on the published covariates; 89,213 per group, days 1–5844), the hazard ratio after revision of the design (A1; DMT initiation within 180 days of the first MS record versus none, 39,279 per group, days 181–1825, published codes) and after revision of the outcome codes (A2; same cohorts). Lines show 95% confidence intervals. The right column gives the reproduction risk ratio and the final hazard ratio (A2, or A1 for the control outcomes). Uterine leiomyoma was not an outcome of the reproduction; its A1 estimate is in Supplementary Table S6. Global Collaborative Network, 2010–2025. Values, including two earlier analyses without marital status and without the visit requirement, are listed in Supplementary Table S5. ^*^ HPV positivity: only the estimate after revision of design and codes (A2) is restricted to diagnosis codes for a positive HPV test or HPV infection. The other four estimates also count HPV test records regardless of the result (Supplementary Table S1). DMT, disease-modifying therapy; HPV, human papillomavirus; HR, hazard ratio; MS, multiple sclerosis; RR, risk ratio.

With the design revised, 39,279 women per group were matched (largest SMD 0.102, for BMI). With the published codes, HRs were 1.22 (1.10–1.35) for HPV positivity, 1.23 (0.97–1.56) for genital herpes and 0.92–1.09 for the other five outcomes. With revised codes, the HR was 1.11 (0.93–1.33) for HPV positivity and 0.72 (0.42–1.22) for cervical cancer (24 vs 30 events), and none of the seven CIs excluded 1 (Figure 2; Supplementary Table S5). Cervical screening was similar in both groups (HR 1.04; 95% CI, 0.99–1.09), and herpes zoster was more frequent after DMT initiation (1.17; 1.02–1.33).

### Part B: new users of a first DMT class

For moderate- or high-category versus low-category drugs, 5,774 women per group were matched (16,328 in the published analysis; Table 1; Figure 3a). The five estimable outcomes had HRs of 0.97–1.32 (all q≥0.65; all CIs included 1). Of the 21 published subgroup comparisons, 15 were estimable, and only vulvovaginitis with anti-CD20 therapies versus low-category drugs had a CI above 1 (HR 1.30; 95% CI, 1.03–1.64; q=0.58; published risk ratio, 1.27).

**Figure 3.**
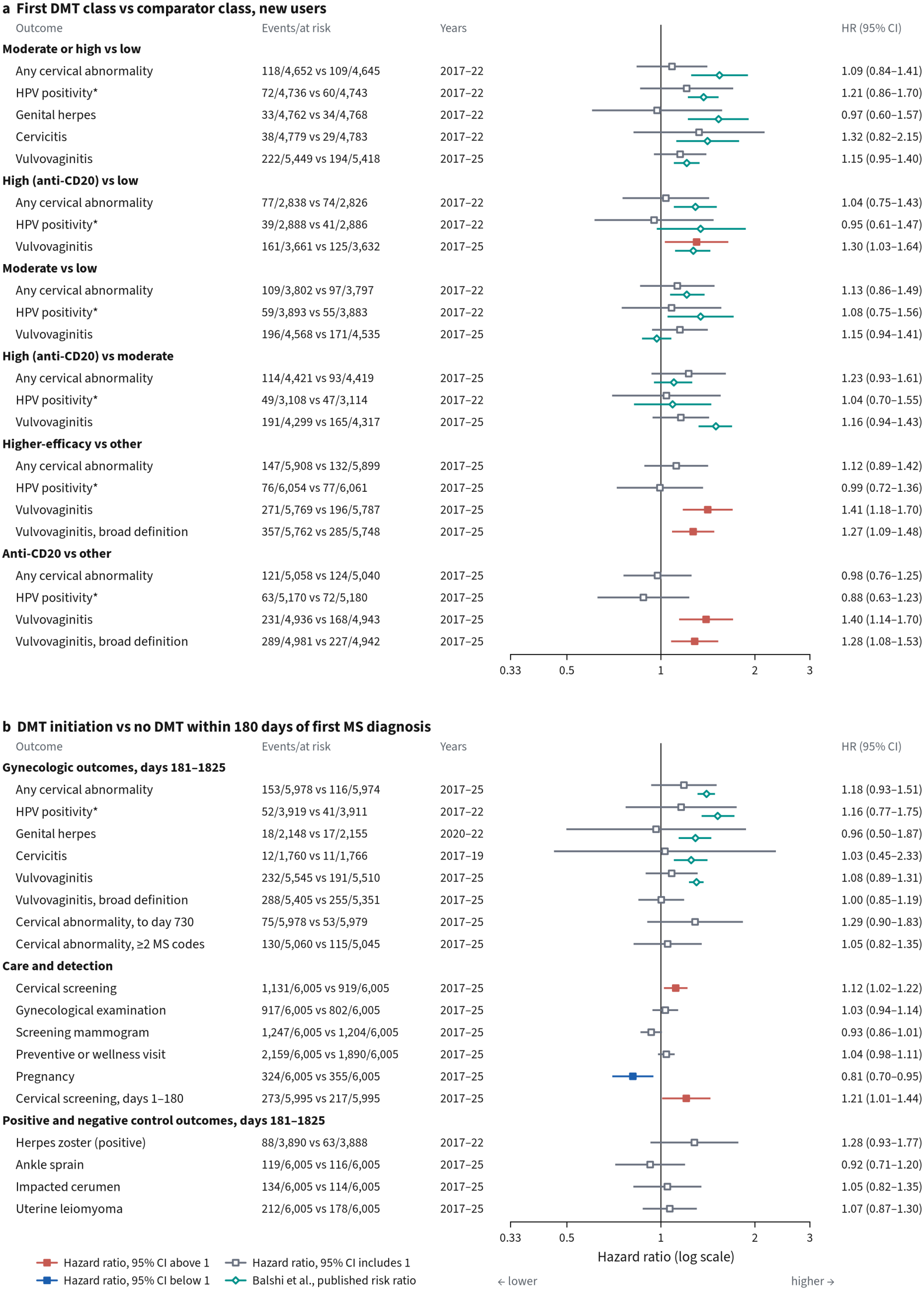
Hazard ratios by first DMT class (a, Part B) and for gynecologic, care and control outcomes after DMT initiation (b, Part C), with the published risk ratios. Squares and lines show the era-pooled hazard ratio of this study with its 95% confidence interval (filled red, interval above 1; filled blue, interval below 1; open gray, interval includes 1); open diamonds show the risk ratio of Balshi et al.^7^ for the corresponding comparison and outcome. Events/at risk are summed over the years shown. The published estimates come from category comparisons in prevalent users (a) and from an ever-versus-never comparison (b), and differ from this study in design, outcome codes and effect measure. Cervical cancer, CIN2+, CIN2+ or high-grade cytology, anogenital warts and Bartholin cyst or abscess had 10 or fewer events, or none, in a group in every era and are not shown. Cervicitis and genital herpes are drawn only for moderate- or high- versus low-category drugs (a) and for Part C (b); the other estimates are in Table 1 and Supplementary Table S4. The comparisons of natalizumab and of cladribine with other DMTs are in Supplementary Tables S4 and S7. The comparisons of higher-efficacy drugs and anti-CD20 therapies with other DMTs are exploratory. Vulvovaginitis, broad definition, adds candidal (B37.3) and trichomonal (A59.01) vulvovaginitis; ≥2 MS codes, a second MS code was required within 180 days of the first in both groups (Table 3). ^*^ HPV positivity: the hazard ratios of this study count only diagnosis codes for a positive HPV test or HPV infection. The published risk ratios also counted HPV test records regardless of the result (Supplementary Table S1). CI, confidence interval; CIN2+, cervical intraepithelial neoplasia grade 2 or higher; DMT, disease-modifying therapy; HPV, human papillomavirus; HR, hazard ratio; MS, multiple sclerosis.

**Table 1.** Published risk ratios of Balshi et al.^7^ and hazard ratios of this study for each published comparison.

| **Comparison** | **Outcome** | **Balshi et al., RR (95% CI)** | **Balshi et al., women per group** | **This study, HR (95% CI)** | **Years pooled** | **Events, group 1/group 2** | **q<sup>a</sup>** |
|---|---|---|---|---|---|---|---|
| Any DMT vs none<sup>b</sup> | HPV positivity | 1.52 (1.35–1.72) | 57,761 | 1.16 (0.77–1.75) | 2017–2022 | 52/41 | 1.00 |
|  | Any cervical abnormality<sup>c</sup> | 1.40 (1.31–1.49) | 57,761 | 1.18 (0.93–1.51) | 2017–2025 | 153/116 | primary |
|  | Cervical cancer | 1.23 (1.03–1.46) | 57,761 | not estimable |  |  |  |
|  | Cervicitis | 1.25 (1.10–1.41) | 57,761 | 1.03 (0.45–2.33) | 2017–2019 | 12/11 | 1.00 |
|  | Genital herpes | 1.29 (1.14–1.45) | 57,761 | 0.96 (0.50–1.87) | 2020–2022 | 18/17 | 1.00 |
|  | Vulvovaginitis | 1.30 (1.23–1.37) | 57,761 | 1.08 (0.89–1.31) | 2017–2025 | 232/191 | 1.00 |
|  | Bartholin cyst or abscess | 1.37 (1.07–1.76) | 57,761 | not estimable |  |  |  |
| Moderate or high vs low | HPV positivity | 1.37 (1.22–1.53) | 16,328 | 1.21 (0.86–1.70) | 2017–2022 | 72/60 | 0.65 |
|  | Any cervical abnormality<sup>c</sup> | 1.54 (1.25–1.90) | 16,328 | 1.09 (0.84–1.41) | 2017–2022 | 118/109 | 0.94 |
|  | Cervical cancer | 1.64 (1.20–2.24) | 16,328 | not estimable |  |  |  |
|  | Cervicitis | 1.41 (1.12–1.78) | 16,328 | 1.32 (0.82–2.15) | 2017–2022 | 38/29 | 0.65 |
|  | Genital herpes | 1.53 (1.22–1.91) | 16,328 | 0.97 (0.60–1.57) | 2017–2022 | 33/34 | 1.00 |
|  | Vulvovaginitis | 1.21 (1.10–1.33) | 16,328 | 1.15 (0.95–1.40) | 2017–2025 | 222/194 | 0.65 |
|  | Bartholin cyst or abscess | 1.66 (1.04–2.62) | 16,328 | not estimable |  |  |  |
| High (anti-CD20) vs low | HPV positivity | 1.34 (0.97–1.87) | 8,231 | 0.95 (0.61–1.47) | 2017–2022 | 39/41 | 1.00 |
|  | Any cervical abnormality<sup>c</sup> | 1.29 (1.10–1.51) | 8,231 | 1.04 (0.75–1.43) | 2017–2022 | 77/74 | 1.00 |
|  | Cervical cancer | 1.29 (0.81–2.06) | 8,231 | not estimable |  |  |  |
|  | Cervicitis | 1.77 (1.25–2.49) | 8,231 | 0.91 (0.40–2.07) | 2017–2019 | 11/12 | 1.00 |
|  | Genital herpes | 1.73 (1.25–2.40) | 8,231 | 1.00 (0.48–2.10) | 2020–2022 | 14/14 | 1.00 |
|  | Vulvovaginitis | 1.27 (1.11–1.44) | 8,231 | 1.30 (1.03–1.64) | 2017–2025 | 161/125 | 0.58 |
|  | Bartholin cyst or abscess | 1.73 (0.92–3.27) | 8,231 | not estimable |  |  |  |
| Moderate vs low | HPV positivity | 1.34 (1.05–1.71) | 13,126 | 1.08 (0.75–1.56) | 2017–2022 | 59/55 | 1.00 |
|  | Any cervical abnormality<sup>c</sup> | 1.21 (1.07–1.38) | 13,126 | 1.13 (0.86–1.49) | 2017–2022 | 109/97 | 1.00 |
|  | Cervical cancer | 1.56 (1.09–2.22) | 13,126 | not estimable |  |  |  |
|  | Cervicitis | 1.20 (0.92–1.57) | 13,126 | 1.20 (0.62–2.33) | 2017–2019 | 19/16 | 1.00 |
|  | Genital herpes | 1.22 (0.94–1.58) | 13,126 | 1.08 (0.65–1.79) | 2017–2022 | 31/29 | 1.00 |
|  | Vulvovaginitis | 0.97 (0.87–1.08) | 13,126 | 1.15 (0.94–1.41) | 2017–2025 | 196/171 | 0.95 |
|  | Bartholin cyst or abscess | 1.26 (0.76–2.09) | 13,126 | not estimable |  |  |  |
| High (anti-CD20) vs moderate | HPV positivity | 1.09 (0.82–1.45) | 9,737 | 1.04 (0.70–1.55) | 2017–2022 | 49/47 | 1.00 |
|  | Any cervical abnormality<sup>c</sup> | 1.10 (0.95–1.26) | 9,737 | 1.23 (0.93–1.61) | 2017–2025 | 114/93 | 0.95 |
|  | Cervical cancer | 0.96 (0.62–1.46) | 9,737 | not estimable |  |  |  |
|  | Cervicitis | 1.18 (0.88–1.59) | 9,737 | 1.42 (0.68–2.97) | 2020–2022 | 17/12 | 1.00 |
|  | Genital herpes | 1.45 (1.08–1.94) | 9,737 | 0.92 (0.47–1.83) | 2020–2022 | 16/17 | 1.00 |
|  | Vulvovaginitis | 1.50 (1.32–1.69) | 9,737 | 1.16 (0.94–1.43) | 2017–2025 | 191/165 | 0.95 |
|  | Bartholin cyst or abscess | 1.67 (0.93–2.99) | 9,737 | not estimable |  |  |  |

Balshi et al. compared women who had ever and never received a DMT and, in subgroup analyses, DMT categories by level of immunosuppression, with risk ratios over the whole record (Tables 2 and 3 of the published article; the upper HPV confidence limit in the any-DMT comparison is printed there as 172). This study compares new users of a first DMT class (Part B, days 1–1825) and, for the first group of rows, DMT initiation with no initiation within 180 days of a first recorded MS diagnosis (Part C, days 181–1825), with revised outcome codes (Supplementary Table S1). Group 1 is the first-named group. SMDs above 0.10 remained in some era-specific Part B matches, mostly for BMI (up to 0.19; Supplementary Table S3). <sup>a</sup> Benjamini–Hochberg-adjusted within the prespecified family; tests that could not be estimated entered with P=1. <sup>b</sup> This study: DMT initiation versus no initiation (Part C). <sup>c</sup> Balshi et al.: cervical dysplasia, defined as abnormal cytology (R87.6, including unsatisfactory smears) or dysplasia (N87); this study: dysplasia, abnormal cytology, carcinoma in situ or cancer. BMI, body mass index; CI, confidence interval; DMT, disease-modifying therapy; HPV, human papillomavirus; HR, hazard ratio; MS, multiple sclerosis; RR, risk ratio; SMD, absolute standardized mean difference.

In the efficacy-based comparisons, vulvovaginitis was more frequent with higher-efficacy drugs (1.41; 1.18–1.70; q=0.008) and with anti-CD20 therapies (1.40; 1.14–1.70; q=0.018) than with other DMTs (Figure 3a). Cervical screening and gynecological examination were not more frequent with higher-efficacy drugs (Supplementary Table S6). In 2020–2022, the proportionality test gave P<0.05 for vulvovaginitis in both comparisons (Supplementary Table S7). Any cervical abnormality and HPV positivity had HRs of 0.88–1.12 in these comparisons, and all cladribine outcomes were suppressed (Supplementary Table S7). With the broad definition, the HRs were 1.27 (1.09–1.48) and 1.28 (1.08–1.53; Supplementary Table S8). The HR for ocrelizumab versus ofatumumab was 0.66 (0.34–1.25) in 2020–2022 and 1.36 (0.86–2.13) in 2023–2025 (broad definition, 0.98 and 1.33).

### Part C: DMT initiation versus no initiation

Of 6,072 women starting a DMT within 180 days of a first recorded MS diagnosis and 27,922 not starting, 6,005 per group were matched within eras (Figure 1; Table 2). Any cervical abnormality was recorded in 153 of 5,978 women starting a DMT and 116 of 5,974 not starting (HR 1.18; 95% CI, 0.93–1.51; P=0.17; I^2^=0%), the HR with follow-up to day 730 was 1.29 (0.90–1.83), and in women with a second MS code within 180 days it was 1.05 (0.82–1.35; 5,082 per group; post hoc; Table 3). The other planned sensitivity analyses gave HRs of 0.89–1.17, and the December repeat of the main analysis gave 1.06 (0.84–1.34); all CIs included 1 (Supplementary Table S9; Supplementary Figure S1). Without the prior-encounter requirement (19,808 per group), the HR was 1.10 (0.94–1.30). In women with previous cervical screening, only 2020–2022 was estimable (13 vs 14 events). The four estimable secondary outcomes had HRs of 0.96–1.16 (all q=1.00); five had 10 or fewer events in a group in every era. In a separate run (5,984 per group), 857 comparison-group women (14.3%) started a study DMT during follow-up.

**Table 2.** Characteristics of women with a first recorded MS diagnosis who did or did not start a DMT within 180 days (Part C), before and after propensity score matching, summed over three calendar eras.

| **Characteristic** | **DMT initiation, before matching** | **No DMT, before matching** | **SMD** | **DMT initiation, matched** | **No DMT, matched** | **SMD** |
|---|---|---|---|---|---|---|
| Women, n | 6,072 | 27,922 |  | 6,005 | 6,005 |  |
| Age at index, mean (SD), y | 41.6 (11.5) | 45.4 (11.9) | 0.325 | 41.7 (11.5) | 41.7 (11.7) | 0.002 |
| White | 4,461 (73.5) | 20,442 (73.2) | 0.006 | 4,411 (73.5) | 4,429 (73.8) | 0.007 |
| Black or African American | 963 (15.9) | 4,496 (16.1) | 0.007 | 955 (15.9) | 949 (15.8) | 0.003 |
| Asian | 43–52 (0.7–0.9) | 394 (1.4) | — | 43–52 (0.7–0.9) | 40–49 (0.7–0.8) | — |
| Other race | 248 (4.1) | 1,044 (3.7) | 0.018 | 240 (4.0) | 231 (3.8) | 0.008 |
| Race not recorded | 312 (5.1) | 1,304 (4.7) | 0.022 | 311 (5.2) | 324 (5.4) | 0.010 |
| Hispanic or Latino | 466 (7.7) | 1,958 (7.0) | 0.025 | 459 (7.6) | 431 (7.2) | 0.018 |
| Ethnicity not recorded | 806 (13.3) | 3,757 (13.5) | 0.005 | 797 (13.3) | 793 (13.2) | 0.002 |
| BMI, mean (SD), kg/m<sup>2</sup> | 31.0 (8.3) | 30.2 (8.2) | 0.088 | 31.0 (8.3) | 30.2 (8.4) | 0.093 |
| BMI recorded | 3,586 (59.1) | 15,890 (56.9) | 0.044 | 3,536 (58.9) | 3,336 (55.6) | 0.067 |
| Overweight or obesity | 577 (9.5) | 2,881 (10.3) | 0.027 | 572 (9.5) | 509 (8.5) | 0.037 |
| Nicotine dependence | 368 (6.1) | 1,997 (7.2) | 0.044 | 363 (6.0) | 324 (5.4) | 0.028 |
| Tobacco use | 80 (1.3) | 490 (1.8) | 0.036 | 80 (1.3) | 60 (1.0) | 0.031 |
| Housing or economic problems | 24–42 (0.4–0.7) | 181 (0.6) | — | 24–42 (0.4–0.7) | 24–42 (0.4–0.7) | — |
| Contraceptive management | 229 (3.8) | 854 (3.1) | 0.039 | 217 (3.6) | 231 (3.8) | 0.012 |
| Systemic hormonal contraceptives | 634 (10.4) | 1,572 (5.6) | 0.178 | 601 (10.0) | 574 (9.6) | 0.015 |
| Weeks of gestation recorded | 116 (1.9) | 646 (2.3) | 0.028 | 113 (1.9) | 98 (1.6) | 0.019 |
| Routine gynecological examination | 363 (6.0) | 1,755 (6.3) | 0.013 | 360 (6.0) | 309 (5.1) | 0.037 |
| Cervical cancer screening encounter | 249 (4.1) | 1,048 (3.8) | 0.018 | 244 (4.1) | 203 (3.4) | 0.036 |
| Cervical cytology, liquid-based, automated (CPT 88175) | 116 (1.9) | 382 (1.4) | 0.043 | 114 (1.9) | 109 (1.8) | 0.006 |
| Cervical cytology, liquid-based (CPT 88142) | 67 (1.1) | 228 (0.8) | 0.029 | 64 (1.1) | 46–55 (0.8–0.9) | — |
| HPV nucleic acid test (CPT 87624) | 154 (2.5) | 536 (1.9) | 0.042 | 149 (2.5) | 131 (2.2) | 0.020 |
| HPV vaccine (CVX 137) | 3–30 (0.0–0.5) | 48–57 (0.2) | — | 3–30 (0.0–0.5) | 2–20 (0.0–0.3) | — |
| Screening mammogram encounter | 493 (8.1) | 3,261 (11.7) | 0.119 | 489 (8.1) | 374 (6.2) | 0.074 |
| General adult medical examination | 682 (11.2) | 3,043 (10.9) | 0.011 | 667 (11.1) | 541 (9.0) | 0.070 |
| Preventive visit, 18–39 y, established (CPT 99395) | 324 (5.3) | 779 (2.8) | 0.129 | 309 (5.1) | 294 (4.9) | 0.011 |
| Preventive visit, 40–64 y, established (CPT 99396) | 320 (5.3) | 1,198 (4.3) | 0.046 | 316 (5.3) | 246 (4.1) | 0.055 |
| Influenza vaccine (CVX 88) | 899 (14.8) | 3,076 (11.0) | 0.113 | 875 (14.6) | 842 (14.0) | 0.016 |
| Optic neuritis | 447 (7.4) | 844 (3.0) | 0.197 | 412 (6.9) | 385 (6.4) | 0.018 |
| Abnormalities of gait and mobility | 389 (6.4) | 1,293 (4.6) | 0.078 | 383 (6.4) | 347 (5.8) | 0.025 |
| Brain MRI without and with contrast (CPT 70553) | 1,812 (29.8) | 3,424 (12.3) | 0.442 | 1,748 (29.1) | 1,673 (27.9) | 0.028 |
| Brain MRI without contrast (CPT 70551) | 469 (7.7) | 1,342 (4.8) | 0.121 | 456 (7.6) | 413 (6.9) | 0.028 |
| Methylprednisolone (any route) | 858 (14.1) | 2,536 (9.1) | 0.158 | 819 (13.6) | 751 (12.5) | 0.034 |
| Emergency department visit | 1,183 (19.5) | 6,062 (21.7) | 0.055 | 1,170 (19.5) | 1,075 (17.9) | 0.041 |
| Inpatient encounter | 851 (14.0) | 5,095 (18.2) | 0.115 | 840 (14.0) | 685 (11.4) | 0.078 |

Values are n (%) unless stated otherwise, recorded from 365 to 1 day before the first recorded MS diagnosis. Matching was done within each era (2017–2019, 2020–2022, 2023–2025), and the counts of the three matched cohorts are summed. TriNetX displays counts of 1–10 as 10; summed counts that contain such a cell are shown as ranges, and their SMD is not given (—). BMI is the mean among women with a recorded value. Within eras, the largest SMD after matching was 0.123 for BMI (2023–2025) and 0.106 for screening mammogram encounters (2020–2022); all other characteristics with more than 10 women per group were below 0.10 (Supplementary Table S3, with the remaining 45 characteristics). BMI, body mass index; CPT, Current Procedural Terminology; CVX, vaccine administered code; DMT, disease-modifying therapy; HPV, human papillomavirus; MRI, magnetic resonance imaging; MS, multiple sclerosis; SD, standard deviation; SMD, absolute standardized mean difference.

**Table 3.** Gynecologic outcomes from day 181 to day 1825 after a first recorded MS diagnosis in women who did or did not start a DMT within 180 days (Part C), by calendar era and pooled.

| **Outcome** | **Analysis** | **2017–2019** | **2020–2022** | **2023–2025** | **Events/at risk, DMT initiation** | **Events/at risk, no DMT** | **Pooled HR (95% CI)** | **P** | **q<sup>a</sup>** |
|---|---|---|---|---|---|---|---|---|---|
| Any cervical abnormality (dysplasia, abnormal cytology, carcinoma in situ or cancer) | Primary | 1.23 (0.84–1.80) | 1.16 (0.81–1.68) | 1.14 (0.62–2.07) | 153/5,978 | 116/5,974 | 1.18 (0.93–1.51) | 0.17 |  |
| CIN2+ (diagnosis codes) | Secondary | suppressed<sup>b</sup> | suppressed<sup>b</sup> | suppressed<sup>b</sup> |  |  | not estimable |  |  |
| CIN2+ or high-grade cytology | Secondary | suppressed<sup>b</sup> | suppressed<sup>b</sup> | suppressed<sup>b</sup> |  |  | not estimable |  |  |
| Cervical cancer | Secondary | suppressed<sup>b</sup> | 0 events in a group | 0 events in a group |  |  | not estimable |  |  |
| HPV positivity | Secondary | 1.22 (0.68–2.19) | 1.10 (0.62–1.96) | suppressed<sup>b</sup> | 52/3,919 | 41/3,911 | 1.16 (0.77–1.75) [2017–2022] | 0.47 | 1.00 |
| Anogenital warts | Secondary | suppressed<sup>b</sup> | suppressed<sup>b</sup> | suppressed<sup>b</sup> |  |  | not estimable |  |  |
| Genital herpes | Secondary | suppressed<sup>b</sup> | 0.96 (0.50–1.87) | suppressed<sup>b</sup> | 18/2,148 | 17/2,155 | 0.96 (0.50–1.87) [2020–2022] | 0.92 | 1.00 |
| Cervicitis | Secondary | 1.03 (0.45–2.33) | suppressed<sup>b</sup> | suppressed<sup>b</sup> | 12/1,760 | 11/1,766 | 1.03 (0.45–2.33) [2017–2019] | 0.94 | 1.00 |
| Vulvovaginitis | Secondary | 1.02 (0.75–1.40) | 1.13 (0.85–1.51) | 1.10 (0.70–1.72) | 232/5,545 | 191/5,510 | 1.08 (0.89–1.31) | 0.42 | 1.00 |
| Bartholin cyst or abscess | Secondary | suppressed<sup>b</sup> | suppressed<sup>b</sup> | suppressed<sup>b</sup> |  |  | not estimable |  |  |
| Vulvovaginitis, broad definition<sup>c</sup> | Sensitivity | 1.04 (0.79–1.37) | 1.14 (0.88–1.47) | 0.70 (0.47–1.03) | 288/5,405 | 255/5,351 | 1.00 (0.85–1.19) | 0.98 |  |
| Any cervical abnormality (dysplasia, abnormal cytology, carcinoma in situ or cancer), days 181–730 | Sensitivity | 1.58 (0.87–2.89) | 1.38 (0.77–2.48) | 0.92 (0.48–1.77) | 75/5,978 | 53/5,979 | 1.29 (0.90–1.83) | 0.16 |  |
| Any cervical abnormality, second MS code within 180 days<sup>d</sup> | Post hoc | 1.06 (0.73–1.55) | 0.99 (0.66–1.47) | 1.20 (0.63–2.27) | 130/5,060 | 115/5,045 | 1.05 (0.82–1.35) | 0.70 |  |

Hazard ratios compare DMT initiation with no initiation in era-specific matched cohorts; pooled estimates are fixed-effect inverse-variance summaries of the eras in brackets (all three if no bracket), and events/at risk are summed over these eras. The sensitivity analyses were planned; the analysis with a second MS code was post hoc. The analysis to day 730 was a separate TriNetX analysis of the same cohorts with its own matching (1,777, 2,181 and 2,048 per group by era). <sup>a</sup> Benjamini–Hochberg-adjusted within the nine Part C secondary outcomes; outcomes that could not be estimated entered the correction with P=1. <sup>b</sup> Estimate suppressed because a group had 10 or fewer events. <sup>c</sup> Adds candidal (B37.3) and trichomonal (A59.01) vulvovaginitis. <sup>d</sup> Restricted to women with a second MS code (G35) on days 1–180; separate TriNetX analysis with its own matching (1,474, 1,813 and 1,795 per group by era). CI, confidence interval; CIN2+, cervical intraepithelial neoplasia grade 2 or higher; DMT, disease-modifying therapy; HPV, human papillomavirus; HR, hazard ratio; MS, multiple sclerosis.

Women starting a DMT were more often screened for cervical cancer during follow-up (HR 1.12; 95% CI, 1.02–1.22) and during the classification period (1.21; 1.01–1.44), and less often had a recorded pregnancy (0.81; 0.70–0.95; Figure 3b; Supplementary Table S6). Gynecological examination, colposcopy, mammography, preventive visits and the three negative control outcomes had HRs of 0.92–1.07. Herpes zoster was numerically more frequent (1.28; 0.93–1.77).

## Discussion

Risk ratios reproduced the published excess risks, but ankle sprain and impacted cerumen, negative control outcomes without an expected DMT effect, were also 24% and 44% more frequent. Hazard ratios, which account for event timing and censoring, indicated at most a 16% higher hazard and were 0.89 and 1.00 for the negative controls, whereas herpes zoster, the predefined positive control, remained more frequent after DMT initiation, consistent with the known zoster risk of several DMTs.^20^ The published risk ratios therefore most likely measured differences in observation time. Once follow-up, time zero and outcome codes were aligned, estimates for any cervical abnormality were close to 1; cervical cancer was too rare to judge.

Outcome definitions explained a smaller part of the excess. The published HPV definition combined positive codes with HPV test records regardless of result. When restricted to positive results, the excess fell from 22% to 11%, and its CI included 1. In the US emulation, women starting a DMT were screened more often, and any cervical abnormality was recorded in 2.6% versus 1.9% of women. Detection could account for this difference, although the CI also included increases of up to about 50%. A 3.8-fold hazard, as reported for moderate- or high-efficacy DMTs in an Australian registry cohort of 248 women,^3^ lies outside our CIs for any DMT and for higher-efficacy drugs.

In new users of DMT classes, estimates for any cervical abnormality and HPV positivity were close to the null, without the published gradient by level of immunosuppression. The published category analyses classified women by any exposure and again used risk ratios over unequal follow-up.^7^

Vulvovaginitis, the exception, was recorded about 1 percentage point more often after anti-CD20 therapies than after low-category drugs or other DMTs. These comparisons and that of higher-efficacy drugs with other DMTs share most anti-CD20 initiators and events, so their agreement is not independent replication. With the broad definition, the excess fell to 27–28%. Inflammatory vaginitis has been described during B-cell depletion, with improvement after B-cell reconstitution,^5^ although a single-center comparison found similar rates with other DMTs.^6^ Alternatively, antibiotics may favor candidiasis, and infusion visits add healthcare contact not captured by the screening and examination outcomes. Ocrelizumab and ofatumumab both deplete B cells, but only ocrelizumab is given with methylprednisolone premedication per label; their comparison was inconclusive, so a contribution of steroids cannot be judged.

### Strengths and limitations

Strengths are the reproduction in the same data source, aligned treatment assignment and start of follow-up, revised outcome definitions, and control outcomes. However, outcomes were recorded codes without histology or test results, and care outside the network is not seen. Misclassified untreated women would bias Part C toward the null, as would later DMT initiation in the comparison group; a simple correction for the latter moved the primary estimate to about 1.2–1.3, with wider CIs (Supplementary Table S8). A first G35 record in women not starting treatment may include rule-out diagnoses and progressive MS; matching on healthcare use may not remove this difference. Suppression of counts of 10 or fewer left cervical cancer and Bartholin cyst or abscess not estimable in Parts B and C, as were CIN2+, CIN2+ or high-grade cytology and anogenital warts in Part C; pooling only displayable eras could shift pooled estimates either way, although the primary outcome was displayable in all eras.

MS activity was measured only through relapse treatment, MRI and gait codes, so confounding by indication may persist, more in Part C than in the active-comparator Part B, and would most likely favor detection in women starting a DMT. BMI imbalance remained in some eras. The platform did not account for matched pairs or competing events such as hysterectomy. The plan was not registered.

### Conclusions

In this reanalysis, published associations between DMTs and gynecologic outcomes largely reflected unequal follow-up and outcome coding. Once both were aligned, estimates for any cervical abnormality were close to 1, and no gradient by DMT class was seen. These data do not by themselves support extending screening schedules for immunocompromised women to all women receiving DMTs. A cohort with histology-confirmed outcomes and recorded screening is needed. The vulvovaginitis association with anti-CD20 therapies should be read as a hypothesis for prospective study.

## Supporting information

Reporting checklists

## Data Availability

Aggregate results as presented in this article and its supplement, the cohort definitions and the study protocol with dated amendments are deposited at Zenodo (https://doi.org/10.5281/zenodo.25609864). Until the article is accepted, access to the files is given on request. Patient-level data are not available; access to the underlying network data is governed by TriNetX and the participating HCOs.

## Statements and declarations

## Acknowledgements

We thank all patients who contribute their data to the TriNetX network. We also thank Balshi et al., whose study prompted this analysis. Claude AI (Opus 5.5 and 5.6) was used to assist with language editing and with the analysis scripts.

## Ethical considerations

This study used only aggregate, de-identified data from the TriNetX US and Global Collaborative Networks. Data are de-identified according to the Health Insurance Portability and Accountability Act (HIPAA) Privacy Rule (45 CFR §164.514(a)), as attested by expert determination (§164.514(b)(1)); data from healthcare organizations outside the United States are processed in accordance with the General Data Protection Regulation and applicable local law. The Western Institutional Review Board (now WCG IRB) granted TriNetX a waiver of informed consent because only aggregate counts and statistical summaries of de-identified data are returned. Because no identifiable data were accessed, the study does not constitute human subjects research, and ethics committee approval was not required.

## Consent to participate

Not applicable.

## Consent for publication

Not applicable.

## Code availability

Matching and survival analyses were run within the TriNetX platform. The R scripts for pooling, multiplicity correction, tables and figures are deposited at https://doi.org/10.5281/zenodo.25609864.

