## Supplementary material: Tables S1 to S9 and Figure S1 for "Disease-modifying therapy and gynecologic outcomes in women with multiple sclerosis: A reproduction and target trial emulation in TriNetX"


#### Supplementary Table S1. Code lists

Codes as entered in TriNetX. Part A (published) lists the codes of Balshi et al., Supplementary Table 1, as reproduced; LOINC 935535-1 was not entered (invalid check digit). Parts B and C list the revised definitions. Outcome and exclusion codes listed under Part B also apply to Part C. HPV vaccination was matched through the vaccine group (CVX 137) and the CPT codes; the product codes CVX 62, 118 and 165 were planned but not available on the platform. DMT class means the low, moderate or high category of Balshi et al.; women were indexed at their first code, with no earlier code of any DMT. ATC, Anatomical Therapeutic Chemical classification; BMI, body mass index; CIN2+, cervical intraepithelial neoplasia grade 2 or higher; CPT, Current Procedural Terminology; CVX, vaccine administered code; DMT, disease-modifying therapy; HCPCS, Healthcare Common Procedure Coding System; HIV, human immunodeficiency virus; HPV, human papillomavirus; ICD-10-CM, International Classification of Diseases, Tenth Revision, Clinical Modification; LOINC, Logical Observation Identifiers Names and Codes; MS, multiple sclerosis.

| Part | Role | Codes (terminology code) |
| --- | --- | --- |
| A (published) | Inclusion | ICD-10-CM G35 |
| A (published) | Exclusion | ICD-10-CM B20; ICD-10-CM Z94; ICD-10-CM Z80.49 |
| A (published) | Exposure (DMT ever) | RxNorm 117055; RxNorm 354770; RxNorm 1876366; RxNorm 712566; RxNorm 121191; RxNorm 2626349; RxNorm 1012892; RxNorm 2288236; RxNorm 2121085; RxNorm 2532300; RxNorm 1373478; RxNorm 2261783; RxNorm 44157; RxNorm 214582; RxNorm 1310520; RxNorm 75917; RxNorm 72257; RxNorm 1546168; HCPCS J0202; HCPCS J9010; HCPCS Q9979; HCPCS J2323; HCPCS J2350; HCPCS C9494; HCPCS J9302; HCPCS J9310; HCPCS J9312; HCPCS Q5119; HCPCS J9311; HCPCS Q5123; HCPCS C9467; HCPCS J2329; HCPCS J9065; HCPCS J1595 |
| A (published) | Outcome: HPV positivity | ICD-10-CM R87.82; ICD-10-CM B97.7; LOINC 17399-7; LOINC 17401-1; LOINC 82354-2; LOINC 105077-2; LOINC 14499-8; LOINC 61373-7; LOINC 61372-9; LOINC 77399-4; LOINC 77400-0; LOINC 44550-2; LOINC 49891-5; LOINC 6516-9; LOINC 95536-9; LOINC 95539-3; LOINC 95538-5; LOINC 95537-7; LOINC 935535-1; LOINC 95534-4; LOINC 95533-6; LOINC 91852-4 |
| A (published) | Outcome: genital herpes | ICD-10-CM A60; LOINC 5851-1 |
| A (published) | Outcome: cervical dysplasia | ICD-10-CM R87.6; ICD-10-CM N87 |
| A (published) | Outcome: cervical cancer | ICD-10-CM C53; ICD-10-CM D06; ICD-10-CM D26; ICD-10-CM R87.614 |
| A (published) | Outcome: cervicitis | ICD-10-CM N72; LOINC 14475-8; LOINC 12281-2 |
| A (published) | Outcome: Bartholin cyst or abscess | ICD-10-CM N75.0; ICD-10-CM N75.1 |
| A (published) | Outcome: vulvovaginitis | ICD-10-CM N76 |
| A (published) | Matching covariate | ICD-10-CM Z72.0; ICD-10-CM F17; ICD-10-CM Z55; ICD-10-CM Z56; ICD-10-CM Z57; ICD-10-CM Z58; ICD-10-CM Z59; ICD-10-CM Z60; ICD-10-CM Z61; ICD-10-CM Z62; ICD-10-CM Z63; ICD-10-CM Z64; ICD-10-CM Z65; CVX 137; CPT 88142; ICD-10-CM Z12.4; ICD-10-CM Z01.4 |
| A (published) | Matching covariate (vulvovaginitis only) | LOINC 4548-4; LOINC 17855-8; LOINC 4549-2; LOINC 17856-6; ATC H02; ATC J01 |
| B (new-user) | Inclusion | ICD-10-CM G35 |
| B (new-user) | Exclusion: HIV infection, organ transplantation, family history of genital cancer, acquired absence of the cervix (Z90.710, Z90.712), cervical cancer or carcinoma in situ | ICD-10-CM B20; ICD-10-CM Z21; ICD-10-CM Z94; ICD-10-CM Z80.49; ICD-10-CM Z90.710; ICD-10-CM Z90.712; ICD-10-CM C53; ICD-10-CM Z85.41; ICD-10-CM Z86.001 |
| B (new-user) | Exclusion: earlier treatment (mitoxantrone, former alemtuzumab codes) | RxNorm 7005; HCPCS J9293; HCPCS J9010; HCPCS Q9979 |
| B (new-user) | Exclusion: other immunosuppressants in the year before index | RxNorm 3002; RxNorm 1256; RxNorm 68149; RxNorm 7145; RxNorm 6851; RxNorm 42316; RxNorm 3008; HCPCS J9070 |
| B (new-user) | DMT class, low category: drugs | RxNorm 214582; RxNorm 75917; RxNorm 72257; RxNorm 1546168; RxNorm 1310520 |

| Part | Role | Codes (terminology code) |
| --- | --- | --- |
| B (new-user) | DMT class, moderate category: drugs | RxNorm 354770; RxNorm 117055; RxNorm 1012892; RxNorm 2121085; RxNorm 2288236; RxNorm 2532300; RxNorm 1373478; RxNorm 2261783; RxNorm 1546433; RxNorm 44157 |
| B (new-user) | DMT class, high category (anti-CD20 therapies): drugs | RxNorm 1876366; RxNorm 712566; RxNorm 121191; RxNorm 2626349 |
| B (new-user) | DMT class, low category: administration codes | HCPCS J1595; HCPCS J1826; HCPCS J1830; HCPCS Q3027; HCPCS Q3028 |
| B (new-user) | DMT class, moderate category: administration codes | HCPCS J2323; HCPCS Q5134; HCPCS J0202 |
| B (new-user) | DMT class, high category (anti-CD20 therapies): administration codes | HCPCS J2350; HCPCS J2351; HCPCS C9494; HCPCS J2329; HCPCS J9312; HCPCS J9310; HCPCS Q5115; HCPCS Q5119; HCPCS Q5123 |
| B (new-user) | Higher-efficacy drugs: anti-CD20 therapies, natalizumab, cladribine, alemtuzumab | RxNorm 1876366; RxNorm 712566; RxNorm 121191; RxNorm 2626349; HCPCS J2350; HCPCS J2351; HCPCS C9494; HCPCS J2329; HCPCS J9312; HCPCS J9310; HCPCS Q5115; HCPCS Q5119; HCPCS Q5123; RxNorm 354770; RxNorm 44157; RxNorm 117055; HCPCS J2323; HCPCS Q5134; HCPCS J0202 |
| B (new-user) | Other DMTs (comparison group of the efficacy-based comparisons): low category, sphingosine-1-phosphate receptor modulators, fumarates | RxNorm 214582; RxNorm 75917; RxNorm 72257; RxNorm 1546168; RxNorm 1310520; HCPCS J1595; HCPCS J1826; HCPCS J1830; HCPCS Q3027; HCPCS Q3028; RxNorm 1012892; RxNorm 2121085; RxNorm 2288236; RxNorm 2532300; RxNorm 1373478; RxNorm 2261783; RxNorm 1546433 |
| B (new-user) | Exclusion: formulations for other indications (rituximab and hyaluronidase) | HCPCS J9311; HCPCS C9467 |
| B (new-user) | Outcome: CIN2+ (diagnosis codes) | ICD-10-CM N87.1; ICD-10-CM D06; ICD-10-CM C53 |
| B (new-user) | Outcome: CIN2+ or high-grade cytology | ICD-10-CM R87.613; ICD-10-CM R87.614; ICD-10-CM N87.1; ICD-10-CM D06; ICD-10-CM C53 |
| B (new-user) | Outcome: any cervical abnormality | ICD-10-CM N87; ICD-10-CM R87.610; ICD-10-CM R87.611; ICD-10-CM R87.612; ICD-10-CM R87.613; ICD-10-CM R87.614; ICD-10-CM R87.618; ICD-10-CM R87.619; ICD-10-CM D06; ICD-10-CM C53 |
| B (new-user) | Outcome: cervical cancer | ICD-10-CM C53 |
| B (new-user) | Outcome: HPV positivity | ICD-10-CM R87.810; ICD-10-CM R87.811; ICD-10-CM R87.820; ICD-10-CM R87.821; ICD-10-CM B97.7 |
| B (new-user) | Outcome: anogenital warts | ICD-10-CM A63.0 |
| B (new-user) | Outcome: genital herpes | ICD-10-CM A60 |
| B (new-user) | Outcome: cervicitis | ICD-10-CM N72; ICD-10-CM A60.03 |
| B (new-user) | Outcome: vulvovaginitis | ICD-10-CM N76 |
| B (new-user) | Outcome: vulvovaginitis, broad definition | ICD-10-CM N76; ICD-10-CM B37.3; ICD-10-CM A59.01 |
| B (new-user) | Outcome: Bartholin cyst or abscess | ICD-10-CM N75.0; ICD-10-CM N75.1 |
| B (new-user) | Positive control: herpes zoster | ICD-10-CM B02 |
| B (new-user) | Negative control: ankle sprain | ICD-10-CM S93.4 |
| B (new-user) | Negative control: impacted cerumen | ICD-10-CM H61.2 |
| B (new-user) | Care and detection: cervical screening | ICD-10-CM Z12.4; HCPCS Q0091; HCPCS G0101; HCPCS G0123; HCPCS G0124; HCPCS G0141; HCPCS G0143; HCPCS G0144; HCPCS G0145; HCPCS G0147; HCPCS G0148; HCPCS P3000; HCPCS P3001; HCPCS G0476; CPT 88141; CPT 88142; CPT 88143; CPT 88147; CPT 88148; CPT 88150; CPT 88152; CPT 88153; CPT 88164; CPT 88165; CPT 88166; CPT 88167; CPT 88174; CPT 88175; CPT 87624; CPT 87625 |
| B (new-user) | Care and detection: gynecological examination | ICD-10-CM Z01.41 |
| B (new-user) | Care and detection: colposcopy or cervical procedure | CPT 57452; CPT 57454; CPT 57455; CPT 57456; CPT 57460; CPT 57461; CPT 57500; CPT 57520; CPT 57522 |
| B (new-user) | Care and detection: screening mammogram | ICD-10-CM Z12.31 |

| Part | Role | Codes (terminology code) |
| --- | --- | --- |
| B (new-user) | Matching covariate (61 characteristics; also used in Part C) | TriNetX demographics AI; TriNetX demographics 2106-3; TriNetX demographics 2054-5; TriNetX demographics UN; TriNetX demographics 2135-2; TriNetX demographics UNK; TriNetX demographics 2131-1; TriNetX demographics 2028-9; TriNetX demographics 1002-5; TriNetX demographics 2076-8; ICD-10-CM Z72.0; ICD-10-CM F17.2; ICD-10-CM Z87.891; ICD-10-CM Z55; ICD-10-CM Z56; ICD-10-CM Z59; ICD-10-CM A51; ICD-10-CM A53; ICD-10-CM A54; ICD-10-CM A56; ICD-10-CM A59; ICD-10-CM A64; ICD-10-CM Z30; ATC G03A; ICD-10-CM Z33.1; ICD-10-CM Z34; ICD-10-CM Z3A; ICD-10-CM O09; ICD-10-CM E66; ICD-10-CM Z12.4; ICD-10-CM Z01.41; ICD-10-CM R87.61; ICD-10-CM R87.81; ICD-10-CM R87.82; ICD-10-CM Z00.0; CVX 137; CPT 90649; CPT 90650; CPT 90651; HCPCS J2930; HCPCS J0800; RxNorm 6902; RxNorm 376; ICD-10-CM R26; ICD-10-CM Z79.52; ICD-10-CM A60; ICD-10-CM A63.0; HCPCS Q0091; HCPCS G0101; HCPCS G0476; CPT 88142; CPT 88175; CPT 87624; CPT 87625; HCPCS J2920; HCPCS J2919; HCPCS J0801; HCPCS J0802; TriNetX curated laboratory code 9083 (BMI, value and recorded); TriNetX visit type EMER (emergency); TriNetX visit type IMP (inpatient) |
| B (new-user) | Exclusion: earlier high-grade cervical disease or history of dysplasia | ICD-10-CM Z87.410; ICD-10-CM N87.1; ICD-10-CM R87.613; ICD-10-CM R87.614 |
| B (new-user) | Exclusion: recorded use of immunomodulators or immunosuppressants | ICD-10-CM Z79.6; ICD-10-CM Z92.25 |
| B (new-user) | Exclusion: other indications for the study drugs | ICD-10-CM G36.0; ICD-10-CM M32; ICD-10-CM M05; ICD-10-CM M06; ICD-10-CM M31.3; ICD-10-CM M31.7; ICD-10-CM G70.0; ICD-10-CM K50; ICD-10-CM C81; ICD-10-CM C82; ICD-10-CM C83; ICD-10-CM C84; ICD-10-CM C85; ICD-10-CM C86; ICD-10-CM C88; ICD-10-CM C90; ICD-10-CM C91; ICD-10-CM C92; ICD-10-CM C93; ICD-10-CM C94; ICD-10-CM C95; ICD-10-CM C96; ICD-10-CM K51 |
| B (new-user) | Care and detection: pregnancy | ICD-10-CM Z33.1; ICD-10-CM Z34; ICD-10-CM Z3A; ICD-10-CM O09 |
| B (new-user) | Negative control: uterine leiomyoma | ICD-10-CM D25 |
| B (new-user) | Descriptive: recombinant zoster vaccine | CVX 187 |
| B (new-user) | Exclusion: oncology formulations (ofatumumab, cladribine) | HCPCS J9302; HCPCS J9065 |
| B (new-user) | Exclusion: carcinoma in situ of the cervix | ICD-10-CM D06 |
| C (DMT initiation vs none) | Index (day 0) | ICD-10-CM G35 |
| C (DMT initiation vs none) | No earlier MS code (first recorded MS diagnosis) | ICD-10-CM G35 |
| C (DMT initiation vs none) | Study DMT on days 0–180, the classification period (required in the DMT group, excluded in the comparison group) | RxNorm 1310520; HCPCS J1595; HCPCS J1826; HCPCS J1830; HCPCS Q3027; HCPCS Q3028; RxNorm 214582; RxNorm 75917; RxNorm 72257; RxNorm 1546168; RxNorm 354770; RxNorm 117055; RxNorm 1012892; RxNorm 2121085; RxNorm 2288236; RxNorm 2532300; RxNorm 1373478; RxNorm 2261783; RxNorm 1546433; RxNorm 44157; RxNorm 1876366; RxNorm 712566; RxNorm 121191; RxNorm 2626349; HCPCS J2323; HCPCS J0202; HCPCS J2350; HCPCS J2351; HCPCS C9494; HCPCS J2329; HCPCS J9312; HCPCS J9310; HCPCS Q5115; HCPCS Q5119; HCPCS Q5123; HCPCS Q5134 |
| C (DMT initiation vs none) | Exclusion: any DMT before day 0 | RxNorm 1310520; HCPCS J1595; HCPCS J1826; HCPCS J1830; HCPCS Q3027; HCPCS Q3028; RxNorm 214582; RxNorm 75917; RxNorm 72257; RxNorm 1546168; RxNorm 354770; RxNorm 117055; RxNorm 1012892; RxNorm 2121085; RxNorm 2288236; RxNorm 2532300; RxNorm 1373478; RxNorm 2261783; RxNorm 1546433; RxNorm 44157; RxNorm 1876366; RxNorm 712566; RxNorm 121191; RxNorm 2626349; HCPCS J2323; HCPCS J0202; HCPCS J2350; HCPCS J2351; HCPCS C9494; HCPCS J2329; HCPCS J9312; HCPCS J9310; HCPCS Q5115; HCPCS Q5119; HCPCS Q5123; HCPCS Q5134; RxNorm 7005; HCPCS J9293; HCPCS J9010; HCPCS Q9979; ICD-10-CM Z79.6; ICD-10-CM Z92.25 |
| C (DMT initiation vs none) | Exclusion: earlier cervical abnormality (in addition to the codes under Part B) | ICD-10-CM N87; ICD-10-CM R87.610; ICD-10-CM R87.611; ICD-10-CM R87.612; ICD-10-CM R87.618; ICD-10-CM R87.619 |
| C (DMT initiation vs none) | Matching covariate: healthcare use | ICD-10-CM Z12.11; ICD-10-CM Z12.31; CPT 77067; HCPCS G0008; CPT 99386; CPT 99396; HCPCS G0438; HCPCS G0439; CPT 82270; HCPCS G0121; CPT 99385; CPT 99395; CVX 88; CVX 152 |
| C (DMT initiation vs none) | Matching covariate: extended healthcare-use adjustment (27 further markers; sensitivity analysis in Supplementary Table S9a) | ICD-10-CM Z12.12; CPT 77063; CPT 90686; HCPCS G0202; CPT 90656; CPT 90682; CPT 90688; HCPCS G0328; CPT 90630; CPT 90653; CPT 90658; CPT 90661; CPT 90662; CPT 90673; CPT 90674; CPT 90689; CPT 90756; CPT 99387; CPT 99397; CPT 81528; CPT 00812; HCPCS G0402; HCPCS G0468; HCPCS G0104; HCPCS G0106; HCPCS G0105; HCPCS G0120 |
| C (DMT initiation vs none) | Matching covariate: MS activity | ICD-10-CM H46; CPT 70551; CPT 70552; CPT 70553 |

| Part | Role | Codes (terminology code) |
|---|---|---|
| C (DMT initiation vs none) | Care and detection: preventive or wellness visit | ICD-10-CM Z00.0; CPT 99385; CPT 99386; CPT 99395; CPT 99396; HCPCS G0438; HCPCS G0439 |

#### Supplementary Table S2. Target trial specification and emulation (Part C)

| Element | Target trial | Emulation in TriNetX |
|---|---|---|
| Eligibility | Women aged 21–65 years at MS diagnosis, no prior DMT, no recorded cervical abnormality or absence of the cervix, no HIV infection, transplantation or alternative indication for the study drugs | Same criteria through day 0, with the first recorded G35 code in the network as diagnosis; encounters 365–1,095 and 1–364 days before day 0 |
| Treatment strategies | Start any study DMT within 180 days vs no start within 180 days | DMT code 0–180 days after day 0 (must have) vs no DMT code 0–180 days after day 0 (cannot have) |
| Assignment | Randomized at diagnosis | 1:1 propensity score matching within each calendar era, including healthcare-use markers |
| Time zero | Diagnosis, with a 180-day grace period (the classification period) | First recorded G35 code (day 0); landmark at day 181 in both groups |
| Follow-up | From the landmark to outcome, loss to follow-up or 5 years after diagnosis | Days 181–1825; censoring after the last record |
| Outcome | Any cervical abnormality | Any cervical abnormality (N87, R87.610–R87.614, R87.618, R87.619, D06, C53), newly recorded |
| Causal contrast | Initial strategy (intention-to-treat type) with grace period | Same; later initiators remain in the comparison group |
| Analysis | Cox model and cumulative incidence | Kaplan–Meier and Cox HR per era; fixed-effect pooled log HR across eras |

Codes for all criteria except age and the prior-encounter requirement are listed in Supplementary Table S1. DMT, disease-modifying therapy; HIV, human immunodeficiency virus; HR, hazard ratio; MS, multiple sclerosis.

#### Supplementary Table S3a. All characteristics of the Part C cohorts

| Characteristic (code) | DMT, before | No DMT, before | SMD | DMT, matched | No DMT, matched | SMD |
|---|---|---|---|---|---|---|
| Age at Index (AI) | 41.6 (11.5) | 45.4 (11.9) | 0.325 | 41.7 (11.5) | 41.7 (11.7) | 0.002 |
| White (2106-3) | 4,461 (73.5) | 20,442 (73.2) | 0.006 | 4,411 (73.5) | 4,429 (73.8) | 0.007 |
| Black or African American (2054-5) | 963 (15.9) | 4,496 (16.1) | 0.007 | 955 (15.9) | 949 (15.8) | 0.003 |
| Unknown Ethnicity (UN) | 806 (13.3) | 3,757 (13.5) | 0.005 | 797 (13.3) | 793 (13.2) | 0.002 |
| Hispanic or Latino (2135-2) | 466 (7.7) | 1,958 (7.0) | 0.025 | 459 (7.6) | 431 (7.2) | 0.018 |
| Unknown Race (UNK) | 312 (5.1) | 1,304 (4.7) | 0.022 | 311 (5.2) | 324 (5.4) | 0.010 |
| Other Race (2131-1) | 248 (4.1) | 1,044 (3.7) | 0.018 | 240 (4.0) | 231 (3.8) | 0.008 |
| Asian (2028-9) | 43–52 (0.7–0.9) | 394 (1.4) | — | 43–52 (0.7–0.9) | 40–49 (0.7–0.8) | — |
| American Indian or Alaska Native (1002-5) | 15–33 (0.2–0.5) | 178 (0.6) | — | 15–33 (0.2–0.5) | 3–30 (0.0–0.5) | — |
| Native Hawaiian or Other Pacific Islander (2076-8) | 3–30 (0.0–0.5) | 64 (0.2) | — | 3–30 (0.0–0.5) | 3–30 (0.0–0.5) | — |
| Encounter for general adult medical examination (Z00.0) | 682 (11.2) | 3,043 (10.9) | 0.011 | 667 (11.1) | 541 (9.0) | 0.070 |
| Overweight and obesity (E66) | 577 (9.5) | 2,881 (10.3) | 0.027 | 572 (9.5) | 509 (8.5) | 0.037 |
| Encounter for screening mammogram for malignant neoplasm of breast (Z12.31) | 493 (8.1) | 3,261 (11.7) | 0.119 | 489 (8.1) | 374 (6.2) | 0.074 |
| Abnormalities of gait and mobility (R26) | 389 (6.4) | 1,293 (4.6) | 0.078 | 383 (6.4) | 347 (5.8) | 0.025 |
| Nicotine dependence (F17.2) | 368 (6.1) | 1,997 (7.2) | 0.044 | 363 (6.0) | 324 (5.4) | 0.028 |
| Encounter for routine gynecological examination (Z01.41) | 363 (6.0) | 1,755 (6.3) | 0.013 | 360 (6.0) | 309 (5.1) | 0.037 |
| Optic neuritis (H46) | 447 (7.4) | 844 (3.0) | 0.197 | 412 (6.9) | 385 (6.4) | 0.018 |
| Personal history of nicotine dependence (Z87.891) | 257 (4.2) | 1,420 (5.1) | 0.040 | 254 (4.2) | 218 (3.6) | 0.031 |
| Encounter for screening for malignant neoplasm of cervix (Z12.4) | 249 (4.1) | 1,048 (3.8) | 0.018 | 244 (4.1) | 203 (3.4) | 0.036 |
| Encounter for contraceptive management (Z30) | 229 (3.8) | 854 (3.1) | 0.039 | 217 (3.6) | 231 (3.8) | 0.012 |
| Tobacco use (Z72.0) | 80 (1.3) | 490 (1.8) | 0.036 | 80 (1.3) | 60 (1.0) | 0.031 |
| Weeks of gestation (Z3A) | 116 (1.9) | 646 (2.3) | 0.028 | 113 (1.9) | 98 (1.6) | 0.019 |
| Encounter for screening for malignant neoplasm of colon (Z12.11) | 127 (2.1) | 887 (3.2) | 0.068 | 127 (2.1) | 97 (1.6) | 0.037 |

| Characteristic (code) | DMT, before | No DMT, before | SMD | DMT, matched | No DMT, matched | SMD |
|---|---|---|---|---|---|---|
| Encounter for supervision of normal pregnancy (Z34) | 76 (1.3) | 396 (1.4) | 0.015 | 72 (1.2) | 58 (1.0) | 0.023 |
| Supervision of high risk pregnancy (O09) | 56 (0.9) | 332 (1.2) | 0.026 | 53 (0.9) | 61 (1.0) | 0.014 |
| Problems related to housing and economic circumstances (Z59) | 24–42 (0.4–0.7) | 181 (0.6) | — | 24–42 (0.4–0.7) | 24–42 (0.4–0.7) | — |
| Other and unspecified syphilis (A53) | 3–30 (0.0–0.5) | 3–30 (0.0–0.1) | — | 3–30 (0.0–0.5) | 2–20 (0.0–0.3) | — |
| Other sexually transmitted chlamydial diseases (A56) | 1–10 (0.0–0.2) | 0 (0.0) | — | 1–10 (0.0–0.2) | 0 (0.0) | — |
| Trichomoniasis (A59) | 3–30 (0.0–0.5) | 52 (0.2) | — | 3–30 (0.0–0.5) | 3–30 (0.0–0.5) | — |
| Unspecified sexually transmitted disease (A64) | 2–20 (0.0–0.3) | 3–30 (0.0–0.1) | — | 2–20 (0.0–0.3) | 2–20 (0.0–0.3) | — |
| Anogenital herpesviral [herpes simplex] infections (A60) | 3–30 (0.0–0.5) | 89 (0.3) | — | 3–30 (0.0–0.5) | 3–30 (0.0–0.5) | — |
| Anogenital (venereal) warts (A63.0) | 3–30 (0.0–0.5) | 3–30 (0.0–0.1) | — | 3–30 (0.0–0.5) | 1–10 (0.0–0.2) | — |
| Pregnant state, incidental (Z33.1) | 3–30 (0.0–0.5) | 74 (0.3) | — | 3–30 (0.0–0.5) | 3–30 (0.0–0.5) | — |
| High risk human papillomavirus (HPV) DNA test positive from female gen… (R87.81) | 3–30 (0.0–0.5) | 3–30 (0.0–0.1) | — | 3–30 (0.0–0.5) | 3–30 (0.0–0.5) | — |
| Long term (current) use of systemic steroids (Z79.52) | 3–30 (0.0–0.5) | 149 (0.5) | — | 3–30 (0.0–0.5) | 3–30 (0.0–0.5) | — |
| Problems related to education and literacy (Z55) | 1–10 (0.0–0.2) | 26–44 (0.1–0.2) | — | 1–10 (0.0–0.2) | 1–10 (0.0–0.2) | — |
| Problems related to employment and unemployment (Z56) | 2–20 (0.0–0.3) | 45–54 (0.2–0.2) | — | 2–20 (0.0–0.3) | 2–20 (0.0–0.3) | — |
| Early syphilis (A51) | 0 (0.0) | 0 (0.0) | — | 0 (0.0) | 0 (0.0) | — |
| Gonococcal infection (A54) | 0 (0.0) | 2–20 (0.0–0.1) | — | 0 (0.0) | 0 (0.0) | — |
| Abnormal cytological findings in specimens from cervix uteri (R87.61) | 1–10 (0.0–0.2) | 3–30 (0.0–0.1) | — | 1–10 (0.0–0.2) | 0 (0.0) | — |
| Low risk human papillomavirus (HPV) DNA test positive from female geni… (R87.82) | 2–20 (0.0–0.3) | 1–10 (0.0–0.0) | — | 0 (0.0) | 0 (0.0) | — |
| FLU (88) | 899 (14.8) | 3,076 (11.0) | 0.113 | 875 (14.6) | 842 (14.0) | 0.016 |
| methylprednisolone (6902) | 858 (14.1) | 2,536 (9.1) | 0.158 | 819 (13.6) | 751 (12.5) | 0.034 |
| HORMONAL CONTRACEPTIVES FOR SYSTEMIC USE (G03A) | 634 (10.4) | 1,572 (5.6) | 0.178 | 601 (10.0) | 574 (9.6) | 0.015 |
| PneumoPCV (152) | 67 (1.1) | 228 (0.8) | 0.029 | 63 (1.0) | 63 (1.0) | 0.000 |
| corticotropin (376) | 1–10 (0.0–0.2) | 1–10 (0.0–0.0) | — | 1–10 (0.0–0.2) | 1–10 (0.0–0.2) | — |
| HPV (137) | 3–30 (0.0–0.5) | 48–57 (0.2–0.2) | — | 3–30 (0.0–0.5) | 2–20 (0.0–0.3) | — |
| Magnetic resonance (eg, proton) imaging, brain (including brain stem);… (70553) | 1,812 (29.8) | 3,424 (12.3) | 0.442 | 1,748 (29.1) | 1,673 (27.9) | 0.028 |
| Screening mammography, bilateral (2-view study of each breast), includ… (77067) | 472 (7.8) | 2,314 (8.3) | 0.019 | 469 (7.8) | 380 (6.3) | 0.058 |
| Magnetic resonance (eg, proton) imaging, brain (including brain stem);… (70551) | 469 (7.7) | 1,342 (4.8) | 0.121 | 456 (7.6) | 413 (6.9) | 0.028 |
| Periodic comprehensive preventive medicine reevaluation and management… (99396) | 320 (5.3) | 1,198 (4.3) | 0.046 | 316 (5.3) | 246 (4.1) | 0.055 |
| Periodic comprehensive preventive medicine reevaluation and management… (99395) | 324 (5.3) | 779 (2.8) | 0.129 | 309 (5.1) | 294 (4.9) | 0.011 |
| Infectious agent detection by nucleic acid (DNA or RNA); Human Papillo… (87624) | 154 (2.5) | 536 (1.9) | 0.042 | 149 (2.5) | 131 (2.2) | 0.020 |
| Injection, methylprednisolone sodium succinate, up to 125 mg (deprecat… (J2930) | 109 (1.8) | 218 (0.8) | 0.090 | 94 (1.6) | 83 (1.4) | 0.015 |
| Cytopathology, cervical or vaginal (any reporting system), collected i… (88175) | 116 (1.9) | 382 (1.4) | 0.043 | 114 (1.9) | 109 (1.8) | 0.006 |
| Initial comprehensive preventive medicine evaluation and management of… (99385) | 79 (1.3) | 172 (0.6) | 0.070 | 75 (1.2) | 65 (1.1) | 0.016 |
| Magnetic resonance (eg, proton) imaging, brain (including brain stem);… (70552) | 47 (0.8) | 71 (0.3) | 0.073 | 44 (0.7) | 26–35 (0.4–0.6) | — |
| Cytopathology, cervical or vaginal (any reporting system), collected i… (88142) | 67 (1.1) | 228 (0.8) | 0.029 | 64 (1.1) | 46–55 (0.8–0.9) | — |
| Initial comprehensive preventive medicine evaluation and management of… (99386) | 39–48 (0.6–0.8) | 175 (0.6) | — | 37–46 (0.6–0.8) | 27–36 (0.4–0.6) | — |
| Administration of influenza virus vaccine (G0008) | 29–38 (0.5–0.6) | 249 (0.9) | — | 28–37 (0.5–0.6) | 19–37 (0.3–0.6) | — |
| Screening papanicolaou smear; obtaining, preparing and conveyance of c… (Q0091) | 13–31 (0.2–0.5) | 90 (0.3) | — | 3–30 (0.0–0.5) | 3–30 (0.0–0.5) | — |
| Cervical or vaginal cancer screening; pelvic and clinical breast exami… (G0101) | 3–30 (0.0–0.5) | 57 (0.2) | — | 3–30 (0.0–0.5) | 3–30 (0.0–0.5) | — |
| Infectious agent detection by nucleic acid (dna or rna); human papillo… (G0476) | 3–30 (0.0–0.5) | 105 (0.4) | — | 3–30 (0.0–0.5) | 3–30 (0.0–0.5) | — |
| Injection, methylprednisolone sodium succinate, up to 40 mg (deprecate… (J2920) | 1–10 (0.0–0.2) | 14–32 (0.1–0.1) | — | 1–10 (0.0–0.2) | 1–10 (0.0–0.2) | — |
| Infectious agent detection by nucleic acid (DNA or RNA); Human Papillo… (87625) | 1–10 (0.0–0.2) | 3–30 (0.0–0.1) | — | 1–10 (0.0–0.2) | 2–20 (0.0–0.3) | — |
| Annual wellness visit, includes a personalized prevention plan of serv… (G0439) | 3–30 (0.0–0.5) | 111 (0.4) | — | 3–30 (0.0–0.5) | 2–20 (0.0–0.3) | — |
| Blood, occult, by peroxidase activity (eg, guaiac), qualitative; feces… (82270) | 1–10 (0.0–0.2) | 19–37 (0.1–0.1) | — | 1–10 (0.0–0.2) | 1–10 (0.0–0.2) | — |
| Colorectal cancer screening; colonoscopy on individual not meeting cri… (G0121) | 2–20 (0.0–0.3) | 29–38 (0.1–0.1) | — | 2–20 (0.0–0.3) | 0 (0.0) | — |
| Injection, corticotropin, up to 40 units (deprecated 2024) (J0800) | 0 (0.0) | 0 (0.0) | — | 0 (0.0) | 0 (0.0) | — |
| Injection, methylprednisolone sodium succinate, 5 mg (J2919) | 23 (0.4) | 41 (0.1) | 0.045 | 20 (0.3) | 17 (0.3) | 0.009 |
| Injection, corticotropin (acthar gel), up to 40 units (J0801) | 0 (0.0) | 0 (0.0) | — | 0 (0.0) | 0 (0.0) | — |
| Injection, corticotropin (ani), up to 40 units (J0802) | 0 (0.0) | 0 (0.0) | — | 0 (0.0) | 0 (0.0) | — |
| Human Papillomavirus vaccine, types 16, 18, bivalent (2vHPV), 3 dose s… (90650) | 0 (0.0) | 0 (0.0) | — | 0 (0.0) | 0 (0.0) | — |
| Human Papillomavirus vaccine, types 6, 11, 16, 18, quadrivalent (4vHPV… (90649) | 0 (0.0) | 0 (0.0) | — | 0 (0.0) | 0 (0.0) | — |

| Characteristic (code) | DMT, before | No DMT, before | SMD | DMT, matched | No DMT, matched | SMD |
| --- | --- | --- | --- | --- | --- | --- |
| Human Papillomavirus vaccine types 6, 11, 16, 18, 31, 33, 45, 52, 58, … (90651) | 2–20 (0.0–0.3) | 16–34 (0.1–0.1) | — | 2–20 (0.0–0.3) | 2–20 (0.0–0.3) | — |
| Annual wellness visit; includes a personalized prevention plan of serv… (G0438) | 0 (0.0) | 3–30 (0.0–0.1) | — | 0 (0.0) | 0 (0.0) | — |
| BMI (9083) | 31.0 (8.3) | 30.2 (8.2) | 0.088 | 31.0 (8.3) | 30.2 (8.4) | 0.093 |
| BMI (9083) | 3,586 (59.1) | 15,890 (56.9) | 0.044 | 3,536 (58.9) | 3,336 (55.6) | 0.067 |
| Visit: Emergency (EMER) | 1,183 (19.5) | 6,062 (21.7) | 0.055 | 1,170 (19.5) | 1,075 (17.9) | 0.041 |
| Visit: Inpatient Encounter (IMP) | 851 (14.0) | 5,095 (18.2) | 0.115 | 840 (14.0) | 685 (11.4) | 0.078 |

Counts summed over the three era-specific matched cohorts; ranges where a displayed cell was 1–10 (SMD not given). The second BMI row gives the number of women with a recorded BMI, so the 80 rows are 79 characteristics. Part B used 61 of them, without optic neuritis (H46), brain MRI (CPT 70551, 70552, 70553), mammography (Z12.31, CPT 77067), colorectal screening (Z12.11, CPT 82270, HCPCS G0121), influenza vaccination (CVX 88, HCPCS G0008), pneumococcal vaccination (CVX 152) and preventive visits (CPT 99385, 99386, 99395, 99396, HCPCS G0438, G0439). Part A1 and A2 (defined in the note to Supplementary Table S5a) used the 79 and four more: current age, married, never married and socioeconomic and psychosocial circumstances (Z55–Z65). BMI, body mass index; CPT, Current Procedural Terminology; CVX, vaccine administered code; DMT, disease-modifying therapy; HCPCS, Healthcare Common Procedure Coding System; HPV, human papillomavirus; MRI, magnetic resonance imaging; SMD, absolute standardized mean difference.

#### Supplementary Table S3b. Balance of the Part C cohorts by era (characteristics with more than 10 women per group after matching)

| Era | Largest SMD after matching | Characteristic | SMD, BMI (mean) | SMD, BMI recorded | Characteristics with SMD >0.10 |
| --- | --- | --- | --- | --- | --- |
| 2017–2019 | 0.095 | BMI | 0.095 | 0.072 | 0 |
| 2020–2022 | 0.106 | Encounter for screening mammogram for malignant neoplasm of breast | 0.062 | 0.082 | 1 |
| 2023–2025 | 0.123 | BMI | 0.123 | 0.048 | 1 |

BMI, body mass index; SMD, absolute standardized mean difference.

#### Supplementary Table S3c. Balance after matching in Part A1 and in the class and efficacy-based comparisons of Part B

| Comparison | Years | Matched per group | Largest SMD after matching | Characteristic | SMD, BMI (mean) | SMD, BMI recorded | Characteristics with SMD >0.10 |
| --- | --- | --- | --- | --- | --- | --- | --- |
| Part A1: DMT initiation vs none | 2010–2025 | 39,279 | 0.102 | BMI | 0.102 | 0.078 | BMI 0.102 |
| Moderate or high vs low | 2017–2019 | 2,856 | 0.114 | BMI | 0.114 | 0.002 | BMI 0.114 |
| Moderate or high vs low | 2020–2022 | 1,961 | 0.081 | BMI | 0.081 | 0.030 | none |
| Moderate or high vs low | 2023–2025 | 957 | 0.065 | White | 0.035 | 0.019 | none |
| High (anti-CD20) vs low | 2017–2019 | 1,301 | 0.186 | BMI | 0.186 | 0.016 | BMI 0.186 |
| High (anti-CD20) vs low | 2020–2022 | 1,637 | 0.068 | BMI | 0.068 | 0.006 | none |
| High (anti-CD20) vs low | 2023–2025 | 945 | 0.074 | Overweight and obesity | 0.061 | 0.052 | none |
| Moderate vs low | 2017–2019 | 2,242 | 0.065 | BMI | 0.065 | 0.018 | none |
| Moderate vs low | 2020–2022 | 1,710 | 0.031 | BMI | 0.031 | 0.018 | none |
| Moderate vs low | 2023–2025 | 894 | 0.082 | BMI | 0.082 | 0.045 | none |

| Comparison | Years | Matched per group | Largest SMD after matching | Characteristic | SMD, BMI (mean) | SMD, BMI recorded | Characteristics with SMD >0.10 |
|---|---|---|---|---|---|---|---|
| High (anti-CD20) vs moderate | 2017–2019 | 1,266 | 0.085 | Nicotine dependence | 0.055 | 0.028 | none |
| High (anti-CD20) vs moderate | 2020–2022 | 1,902 | 0.036 | Supervision of high risk pregnancy | 0.023 | 0.000 | none |
| High (anti-CD20) vs moderate | 2023–2025 | 1,448 | 0.096 | BMI | 0.096 | 0.008 | none |
| Higher-efficacy (pooled) vs other | 2017–2019 | 1,807 | 0.125 | BMI | 0.125 | 0.009 | BMI 0.125 |
| Higher-efficacy (pooled) vs other | 2020–2022 | 2,519 | 0.039 | BMI | 0.039 | 0.007 | none |
| Higher-efficacy (pooled) vs other | 2023–2025 | 1,851 | 0.063 | BMI | 0.063 | 0.017 | none |
| Anti-CD20 vs other | 2017–2019 | 1,325 | 0.160 | BMI | 0.160 | 0.007 | BMI 0.160 |
| Anti-CD20 vs other | 2020–2022 | 2,181 | 0.049 | BMI | 0.049 | 0.021 | none |
| Anti-CD20 vs other | 2023–2025 | 1,769 | 0.049 | Emergency encounter | 0.045 | 0.008 | none |
| Natalizumab vs other | 2017–2019 | 440 | 0.093 | Race not recorded | 0.019 | 0.053 | none |
| Natalizumab vs other | 2020–2022 | 389 | 0.143 | Other Race | 0.065 | 0.101 | Other Race 0.143; White 0.137; Hormonal contraceptives 0.119; Inpatient encounter 0.107; BMI 0.101 |
| Natalizumab vs other | 2023–2025 | 249 | 0.163 | BMI | 0.061 | 0.163 | BMI 0.163; Inpatient encounter 0.160; General adult medical examination 0.136; Methylprednisolone 0.133; Emergency encounter 0.132; Overweight and obesity 0.124 |
| Cladribine vs other | 2017–2025, one window | 269 | 0.116 | Hormonal contraceptives | 0.027 | 0.090 | Hormonal contraceptives 0.116 |

Values are for characteristics with more than 10 women per group after matching. The Part B care and control outcomes in Supplementary Table S6 came from separate analyses with their own matching (largest SMD 0.134 for moderate or high vs low and 0.108 for higher-efficacy vs other, both for BMI in 2017–2019). Part A1 is defined in the note to Supplementary Table S5a. BMI, body mass index; DMT, disease-modifying therapy; SMD, absolute standardized mean difference.

#### Supplementary Table S4. Multiplicity families

| Family | Comparison | Outcome | Years pooled | HR (95% CI) | P | q | Reason not estimable |
|---|---|---|---|---|---|---|---|
| Part C primary | DMT initiation vs none | Any cervical abnormality | 2017–2025 | 1.18 (0.93–1.51) | 0.17 | | |
| Part C secondary | DMT initiation vs none | CIN2+ (diagnosis codes) | | | | | 2017–2019: suppressed; 2020–2022: suppressed; 2023–2025: suppressed |
| Part C secondary | DMT initiation vs none | CIN2+ or high-grade cytology | | | | | 2017–2019: suppressed; 2020–2022: suppressed; 2023–2025: suppressed |
| Part C secondary | DMT initiation vs none | Cervical cancer | | | | | 2017–2019: suppressed; 2020–2022: zero events; 2023–2025: zero events |
| Part C secondary | DMT initiation vs none | HPV positivity | 2017–2022 | 1.16 (0.77–1.75) | 0.47 | 1.00 | |
| Part C secondary | DMT initiation vs none | Anogenital warts | | | | | 2017–2019: suppressed; 2020–2022: suppressed; 2023–2025: suppressed |
| Part C secondary | DMT initiation vs none | Genital herpes | 2020–2022 | 0.96 (0.50–1.87) | 0.92 | 1.00 | |
| Part C secondary | DMT initiation vs none | Cervicitis | 2017–2019 | 1.03 (0.45–2.33) | 0.94 | 1.00 | |
| Part C secondary | DMT initiation vs none | Vulvovaginitis | 2017–2025 | 1.08 (0.89–1.31) | 0.42 | 1.00 | |

| Family | Comparison | Outcome | Years pooled | HR (95% CI) | P | q | Reason not estimable |
|---|---|---|---|---|---|---|---|
| Part C secondary | DMT initiation vs none | Bartholin cyst or abscess | | | | | 2017–2019: suppressed; 2020–2022: suppressed; 2023–2025: suppressed |
| Part B, published pooled class comparison | Moderate or high vs low | Any cervical abnormality | 2017–2022 | 1.09 (0.84–1.41) | 0.54 | 0.94 | |
| Part B, published pooled class comparison | Moderate or high vs low | Cervical cancer | | | | | 2017–2019: suppressed; 2020–2022: suppressed; 2023–2025: suppressed |
| Part B, published pooled class comparison | Moderate or high vs low | HPV positivity | 2017–2022 | 1.21 (0.86–1.70) | 0.28 | 0.65 | |
| Part B, published pooled class comparison | Moderate or high vs low | Genital herpes | 2017–2022 | 0.97 (0.60–1.57) | 0.91 | 1.00 | |
| Part B, published pooled class comparison | Moderate or high vs low | Cervicitis | 2017–2022 | 1.32 (0.82–2.15) | 0.25 | 0.65 | |
| Part B, published pooled class comparison | Moderate or high vs low | Vulvovaginitis | 2017–2025 | 1.15 (0.95–1.40) | 0.15 | 0.65 | |
| Part B, published pooled class comparison | Moderate or high vs low | Bartholin cyst or abscess | | | | | 2017–2019: suppressed; 2020–2022: suppressed; 2023–2025: suppressed |
| Part B, published subgroup comparisons | High (anti-CD20) vs low | Any cervical abnormality | 2017–2022 | 1.04 (0.75–1.43) | 0.82 | 1.00 | |
| Part B, published subgroup comparisons | High (anti-CD20) vs low | Cervical cancer | | | | | 2017–2019: suppressed; 2020–2022: suppressed; 2023–2025: suppressed |
| Part B, published subgroup comparisons | High (anti-CD20) vs low | HPV positivity | 2017–2022 | 0.95 (0.61–1.47) | 0.82 | 1.00 | |
| Part B, published subgroup comparisons | High (anti-CD20) vs low | Genital herpes | 2020–2022 | 1.00 (0.48–2.10) | 1.00 | 1.00 | |
| Part B, published subgroup comparisons | High (anti-CD20) vs low | Cervicitis | 2017–2019 | 0.91 (0.40–2.07) | 0.83 | 1.00 | |
| Part B, published subgroup comparisons | High (anti-CD20) vs low | Vulvovaginitis | 2017–2025 | 1.30 (1.03–1.64) | 0.03 | 0.58 | |
| Part B, published subgroup comparisons | High (anti-CD20) vs low | Bartholin cyst or abscess | | | | | 2017–2019: suppressed; 2020–2022: suppressed; 2023–2025: suppressed |
| Part B, published subgroup comparisons | Moderate vs low | Any cervical abnormality | 2017–2022 | 1.13 (0.86–1.49) | 0.39 | 1.00 | |
| Part B, published subgroup comparisons | Moderate vs low | Cervical cancer | | | | | 2017–2019: suppressed; 2020–2022: suppressed; 2023–2025: suppressed |
| Part B, published subgroup comparisons | Moderate vs low | HPV positivity | 2017–2022 | 1.08 (0.75–1.56) | 0.68 | 1.00 | |
| Part B, published subgroup comparisons | Moderate vs low | Genital herpes | 2017–2022 | 1.08 (0.65–1.79) | 0.78 | 1.00 | |
| Part B, published subgroup comparisons | Moderate vs low | Cervicitis | 2017–2019 | 1.20 (0.62–2.33) | 0.59 | 1.00 | |
| Part B, published subgroup comparisons | Moderate vs low | Vulvovaginitis | 2017–2025 | 1.15 (0.94–1.41) | 0.18 | 0.95 | |
| Part B, published subgroup comparisons | Moderate vs low | Bartholin cyst or abscess | | | | | 2017–2019: suppressed; 2020–2022: suppressed; 2023–2025: suppressed |
| Part B, published subgroup comparisons | High (anti-CD20) vs moderate | Any cervical abnormality | 2017–2025 | 1.23 (0.93–1.61) | 0.14 | 0.95 | |
| Part B, published subgroup comparisons | High (anti-CD20) vs moderate | Cervical cancer | | | | | 2017–2019: suppressed; 2020–2022: suppressed; 2023–2025: suppressed |
| Part B, published subgroup comparisons | High (anti-CD20) vs moderate | HPV positivity | 2017–2022 | 1.04 (0.70–1.55) | 0.84 | 1.00 | |
| Part B, published subgroup comparisons | High (anti-CD20) vs moderate | Genital herpes | 2020–2022 | 0.92 (0.47–1.83) | 0.82 | 1.00 | |
| Part B, published subgroup comparisons | High (anti-CD20) vs moderate | Cervicitis | 2020–2022 | 1.42 (0.68–2.97) | 0.36 | 1.00 | |

| Family | Comparison | Outcome | Years pooled | HR (95% CI) | P | q | Reason not estimable |
|---|---|---|---|---|---|---|---|
| Part B, published subgroup comparisons | High (anti-CD20) vs moderate | Vulvovaginitis | 2017–2025 | 1.16 (0.94–1.43) | 0.17 | 0.95 | |
| Part B, published subgroup comparisons | High (anti-CD20) vs moderate | Bartholin cyst or abscess | | | | | 2017–2019: suppressed; 2020–2022: suppressed; 2023–2025: suppressed |
| Part B, efficacy-based comparisons | Higher-efficacy (pooled) vs other | Any cervical abnormality | 2017–2025 | 1.12 (0.89–1.42) | 0.35 | 1.00 | |
| Part B, efficacy-based comparisons | Higher-efficacy (pooled) vs other | Cervical cancer | | | | | 2017–2019: suppressed; 2020–2022: suppressed; 2023–2025: suppressed |
| Part B, efficacy-based comparisons | Higher-efficacy (pooled) vs other | HPV positivity | 2017–2025 | 0.99 (0.72–1.36) | 0.96 | 1.00 | |
| Part B, efficacy-based comparisons | Higher-efficacy (pooled) vs other | Genital herpes | 2020–2022 | 1.00 (0.56–1.78) | 1.00 | 1.00 | |
| Part B, efficacy-based comparisons | Higher-efficacy (pooled) vs other | Cervicitis | 2017–2022 | 0.79 (0.49–1.25) | 0.31 | 1.00 | |
| Part B, efficacy-based comparisons | Higher-efficacy (pooled) vs other | Vulvovaginitis | 2017–2025 | 1.41 (1.18–1.70) | <0.001 | 0.008 | |
| Part B, efficacy-based comparisons | Higher-efficacy (pooled) vs other | Bartholin cyst or abscess | | | | | 2017–2019: suppressed; 2020–2022: suppressed; 2023–2025: suppressed |
| Part B, efficacy-based comparisons | Anti-CD20 vs other | Any cervical abnormality | 2017–2025 | 0.98 (0.76–1.25) | 0.85 | 1.00 | |
| Part B, efficacy-based comparisons | Anti-CD20 vs other | Cervical cancer | | | | | 2017–2019: suppressed; 2020–2022: suppressed; 2023–2025: suppressed |
| Part B, efficacy-based comparisons | Anti-CD20 vs other | HPV positivity | 2017–2025 | 0.88 (0.63–1.23) | 0.45 | 1.00 | |
| Part B, efficacy-based comparisons | Anti-CD20 vs other | Genital herpes | 2020–2022 | 0.85 (0.45–1.59) | 0.61 | 1.00 | |
| Part B, efficacy-based comparisons | Anti-CD20 vs other | Cervicitis | 2020–2022 | 0.96 (0.49–1.86) | 0.90 | 1.00 | |
| Part B, efficacy-based comparisons | Anti-CD20 vs other | Vulvovaginitis | 2017–2025 | 1.40 (1.14–1.70) | 0.001 | 0.02 | |
| Part B, efficacy-based comparisons | Anti-CD20 vs other | Bartholin cyst or abscess | | | | | 2017–2019: suppressed; 2020–2022: suppressed; 2023–2025: suppressed |
| Part B, efficacy-based comparisons | Natalizumab vs other | Any cervical abnormality | 2017–2019 | 0.93 (0.46–1.88) | 0.84 | 1.00 | |
| Part B, efficacy-based comparisons | Natalizumab vs other | Cervical cancer | | | | | 2017–2019: zero events; 2020–2022: suppressed; 2023–2025: zero events |
| Part B, efficacy-based comparisons | Natalizumab vs other | HPV positivity | | | | | 2017–2019: suppressed; 2020–2022: suppressed; 2023–2025: suppressed |
| Part B, efficacy-based comparisons | Natalizumab vs other | Genital herpes | | | | | 2017–2019: suppressed; 2020–2022: suppressed; 2023–2025: suppressed |
| Part B, efficacy-based comparisons | Natalizumab vs other | Cervicitis | | | | | 2017–2019: suppressed; 2020–2022: suppressed; 2023–2025: suppressed |
| Part B, efficacy-based comparisons | Natalizumab vs other | Vulvovaginitis | 2017–2019 | 1.82 (0.99–3.36) | 0.05 | 0.63 | |
| Part B, efficacy-based comparisons | Natalizumab vs other | Bartholin cyst or abscess | | | | | 2017–2019: suppressed; 2020–2022: suppressed; 2023–2025: suppressed |
| Part B, efficacy-based comparisons | Cladribine vs other | Any cervical abnormality | | | | | 2017–2025 window: suppressed |
| Part B, efficacy-based comparisons | Cladribine vs other | Cervical cancer | | | | | 2017–2025 window: suppressed |
| Part B, efficacy-based comparisons | Cladribine vs other | HPV positivity | | | | | 2017–2025 window: suppressed |
| Part B, efficacy-based comparisons | Cladribine vs other | Genital herpes | | | | | 2017–2025 window: zero events |

| Family | Comparison | Outcome | Years pooled | HR (95% CI) | P | q | Reason not estimable |
|---|---|---|---|---|---|---|---|
| Part B, efficacy-based comparisons | Cladribine vs other | Cervicitis | | | | | 2017–2025 window: suppressed |
| Part B, efficacy-based comparisons | Cladribine vs other | Vulvovaginitis | | | | | 2017–2025 window: suppressed |
| Part B, efficacy-based comparisons | Cladribine vs other | Bartholin cyst or abscess | | | | | 2017–2025 window: suppressed |
| Part B, efficacy-based comparisons | Alemtuzumab vs other | Any cervical abnormality | | | | | not run (fewer than 200 women) |
| Part B, efficacy-based comparisons | Alemtuzumab vs other | Cervical cancer | | | | | not run (fewer than 200 women) |
| Part B, efficacy-based comparisons | Alemtuzumab vs other | HPV positivity | | | | | not run (fewer than 200 women) |
| Part B, efficacy-based comparisons | Alemtuzumab vs other | Genital herpes | | | | | not run (fewer than 200 women) |
| Part B, efficacy-based comparisons | Alemtuzumab vs other | Cervicitis | | | | | not run (fewer than 200 women) |
| Part B, efficacy-based comparisons | Alemtuzumab vs other | Vulvovaginitis | | | | | not run (fewer than 200 women) |
| Part B, efficacy-based comparisons | Alemtuzumab vs other | Bartholin cyst or abscess | | | | | not run (fewer than 200 women) |

Benjamini–Hochberg correction within each family; tests that could not be estimated entered with P=1. Higher-efficacy: anti-CD20 therapies, natalizumab, cladribine and alemtuzumab; other: all study DMTs except these (Supplementary Table S1). CIN2+, cervical intraepithelial neoplasia grade 2 or higher; CI, confidence interval; DMT, disease-modifying therapy; HPV, human papillomavirus; HR, hazard ratio.

#### Supplementary Table S5a. Part A estimates

| Outcome | Balshi et al., RR | Reproduction events, ever/never | Reproduction RR (95% CI) | Reproduction HR (95% CI) | Without marital status, HR | Without marital status or visit rule, HR | A1 HR (95% CI) | A2 events | A2 HR (95% CI) |
|---|---|---|---|---|---|---|---|---|---|
| HPV positivity | 1.52 (1.35–1.72) | 4,496/2,784 | 1.61 (1.54–1.69) | 1.16 (1.11–1.22) | 1.21 (1.16–1.27) | 1.16 (1.11–1.22) | 1.22 (1.10–1.35) | 274/221 | 1.11 (0.93–1.33) |
| Cervical dysplasia | 1.40 (1.31–1.49) | 3,537/2,409 | 1.47 (1.40–1.54) | 1.10 (1.05–1.16) | 1.09 (1.03–1.14) | 1.06 (1.00–1.11) | 1.02 (0.91–1.15) | 577/507 | 1.02 (0.91–1.15) |
| Cervical cancer | 1.23 (1.03–1.46) | 550/419 | 1.31 (1.16–1.49) | 0.95 (0.84–1.08) | 0.93 (0.82–1.06) | 0.91 (0.80–1.03) | 1.05 (0.80–1.39) | 24/30 | 0.72 (0.42–1.22) |
| Cervicitis | 1.25 (1.10–1.41) | 875/639 | 1.37 (1.24–1.52) | 1.00 (0.91–1.11) | 0.99 (0.89–1.10) | 0.97 (0.87–1.07) | 0.93 (0.74–1.15) | 162/156 | 0.93 (0.75–1.16) |
| Genital herpes | 1.29 (1.14–1.45) | 942/711 | 1.32 (1.20–1.46) | 0.99 (0.90–1.09) | 1.00 (0.91–1.11) | 0.99 (0.90–1.09) | 1.23 (0.97–1.56) | 162/118 | 1.23 (0.97–1.56) |
| Vulvovaginitis | 1.30 (1.23–1.37) | 4,861/3,973 | 1.22 (1.17–1.27) | 0.90 (0.87–0.94) | 0.91 (0.87–0.95) | 0.89 (0.85–0.92) | 0.92 (0.84–1.02) | 844/817 | 0.92 (0.84–1.02) |
| Bartholin cyst or abscess | 1.37 (1.07–1.76) | 231/176 | 1.31 (1.08–1.60) | 0.96 (0.79–1.17) | 0.93 (0.77–1.13) | 0.96 (0.79–1.16) | 1.09 (0.71–1.69) | 45/37 | 1.09 (0.71–1.69) |
| Herpes zoster (positive control) | — | 3,379/1,924 | 1.76 (1.66–1.86) | 1.26 (1.19–1.34) | 1.28 (1.21–1.35) | 1.24 (1.17–1.31) | 1.17 (1.02–1.33) | | |
| Ankle sprain (negative control) | — | 2,450/1,973 | 1.24 (1.17–1.32) | 0.89 (0.84–0.94) | 0.88 (0.83–0.93) | 0.89 (0.84–0.94) | 0.88 (0.77–1.01) | | |
| Impacted cerumen (negative control) | — | 3,348/2,324 | 1.44 (1.37–1.52) | 1.00 (0.95–1.05) | 1.01 (0.95–1.06) | 1.00 (0.95–1.06) | 0.97 (0.86–1.11) | | |
| CIN2+ (diagnosis codes) | — | | | | | | | 121/101 | 1.07 (0.83–1.40) |

| Outcome | Balshi et al., RR | Reproduction events, ever/never | Reproduction RR (95% CI) | Reproduction HR (95% CI) | Without marital status, HR | Without marital status or visit rule, HR | A1 HR (95% CI) | A2 events | A2 HR (95% CI) |
|---|---|---|---|---|---|---|---|---|---|
| CIN2+ or high-grade cytology | — | | | | | | | 142/115 | 1.11 (0.87–1.42) |
| Anogenital warts | — | | | | | | | 72/65 | 0.99 (0.71–1.39) |
| Vulvovaginitis, broad definition | — | | | | | | | 1,127/1,079 | 0.93 (0.86–1.01) |

Reproduction: ever vs never DMT with at least three healthcare visits, matched on the published covariates including marital status, 89,213 per group, days 1–5844, published codes; prior events excluded for cervical cancer only. Without marital status: the same design without marital status in the propensity model (91,739 per group). Without marital status or visit rule: 96,288 per group. A1: DMT initiation within 180 days of the first MS record vs none, 39,279 per group, days 181–1825, published codes. A2: same cohorts, revised codes. In A1 and A2, prior events were excluded for every gynecologic outcome and for herpes zoster, but not for ankle sprain or impacted cerumen. A1 values for the gynecologic outcomes were taken from the TriNetX Word report (no data export available) and checked against the run log; the reproduction values were taken from the export of its fourth run (runs 1–3 were incomplete; Supplementary Table S5b) and checked against the Word report of that run. Global Collaborative Network. CIN2+, cervical intraepithelial neoplasia grade 2 or higher; CI, confidence interval; DMT, disease-modifying therapy; HPV, human papillomavirus; HR, hazard ratio; MS, multiple sclerosis; RR, risk ratio.

#### Supplementary Table S5b. Differences between the three reproduction analyses

| Item | Without marital status or visit rule | Without marital status | Reproduction |
|---|---|---|---|
| Inclusion | G35 at age 21–65 in 2010–2025; DMT ever (34 published codes) vs never; exclusion of B20, Z94, Z80.49 | Same, plus at least three healthcare visits at any time | Same queries as without marital status |
| Query counts, ever / never | 100,710 / 146,017 | 99,079 / 131,901 | 99,079 / 131,901 |
| Matched characteristics | 20 displayed rows; marital status not entered | Same as without marital status or visit rule | The same rows plus married and never married (22 rows; added after a run of the characteristics page) |
| Marital status after matching | not matched | not matched | Married 25.3% vs 25.8% (SMD 0.012); Never Married 13.6% vs 13.9% (SMD 0.009) |
| Entering matching, ever / never | 100,087 / 140,214 | 98,300 / 127,243 | 97,245 / 126,266 |
| Matched per group | 96,288 | 91,739 | 89,213 |
| Largest SMD after matching | 0.029 (BMI) | 0.030 (race not recorded) | 0.030 (race not recorded) |
| Characteristics window, outcome window, outcomes, prior-outcome settings | 36,500 to 1 day before index; days 1–5844; the seven published outcomes, herpes zoster, impacted cerumen, ankle sprain; prior events excluded for cervical cancer only | Identical | Identical |
| Run and data | 14 Oct 2026, 1:08 pm; refresh 11:45 am; 188 of 198 HCOs | 14 Oct 2026, 3:49 pm; refresh 11:45 am; 188 of 198 HCOs | 14 Oct 2026, 7:13 pm; refresh 6:04 pm; 185 of 198 HCOs; fourth outcome run (runs 1–3 reported as incomplete, not used) |
| Specification | Amendment 1 | Amendment 2, after all other results | Amendment 3, after all other results |
| Risk ratios / HRs, seven published outcomes | 1.27–1.71 / 0.89–1.16 | 1.23–1.69 / 0.91–1.21 | 1.22–1.61 / 0.90–1.16 |

The names are those of Supplementary Table S5a. BMI, body mass index; DMT, disease-modifying therapy; HCO, healthcare organization; HR, hazard ratio; SMD, absolute standardized mean difference.

#### Supplementary Table S6. Care, detection and control outcomes (exploratory)

| Outcome | Part A1, DMT initiation vs none, global, 2010–2025 | Part C, days 181–1825 | Part C, days 1–180 | Part B, moderate or high vs low | Part B, higher-efficacy vs other |
|---|---|---|---|---|---|
| Cervical screening | 1.04 (0.99–1.09) | 1.12 (1.02–1.22) | 1.21 (1.01–1.44) | 0.93 (0.86–1.01) | 0.99 (0.92–1.08) |
| Gynecological examination | 0.97 (0.92–1.02) | 1.03 (0.94–1.14) | 1.09 (0.90–1.31) | 0.89 (0.82–0.98) | 0.93 (0.85–1.01) |
| Colposcopy or cervical procedure | 0.98 (0.84–1.15) | 1.05 (0.72–1.52) [2017–2022] | suppressed | 1.21 (0.89–1.66) [2017–2022] | 1.15 (0.85–1.54) |
| Screening mammogram | 0.86 (0.82–0.90) | 0.93 (0.86–1.01) | — | 1.00 (0.93–1.07) | 0.98 (0.91–1.05) |
| Pregnancy | 0.85 (0.79–0.92) | 0.81 (0.70–0.95) | 0.46 (0.34–0.61) | 0.66 (0.55–0.80) | 0.96 (0.81–1.13) |
| Preventive or wellness visit | 0.99 (0.96–1.03) | 1.04 (0.98–1.11) | 1.12 (1.01–1.25) | — | — |
| Herpes zoster (positive control) | 1.17 (1.02–1.33) | 1.28 (0.93–1.77) [2017–2022] | — | 1.26 (0.96–1.65) [2017–2022] | 1.03 (0.78–1.35) |
| Ankle sprain (negative control) | 0.88 (0.77–1.01) | 0.92 (0.71–1.20) | — | 0.92 (0.71–1.18) [2017–2022] | 0.91 (0.71–1.15) |
| Impacted cerumen (negative control) | 0.97 (0.86–1.11) | 1.05 (0.82–1.35) | — | 0.90 (0.71–1.15) [2017–2022] | 1.07 (0.84–1.36) |
| Uterine leiomyoma (negative control) | 0.97 (0.88–1.08) | 1.07 (0.87–1.30) | — | — | — |

Pooled over all three eras unless the contributing years are given in brackets. Care and detection outcomes count the first recorded occurrence in the window, including women with earlier occurrences; of the control outcomes, only herpes zoster and, in Part B, impacted cerumen exclude women with a prior record. Suppressed: a group had 10 or fewer events in every era. —, not part of that analysis. CI, confidence interval; DMT, disease-modifying therapy; HR, hazard ratio. Values are HR (95% CI).

#### Supplementary Table S7. Era-specific estimates of Parts B and C

| Comparison | Window | Years | Outcome | Matched per group | Status | Events/at risk, group 1 | Events/at risk, group 2 | HR (95% CI) | Release |
|---|---|---|---|---|---|---|---|---|---|
| DMT initiation vs none | 181–1825 | 2017–2019 | CIN2+ (diagnosis codes) | 1,776 | suppressed | | | | V1.0 |
| DMT initiation vs none | 181–1825 | 2017–2019 | CIN2+ or high-grade cytology | 1,776 | suppressed | | | | V1.0 |
| DMT initiation vs none | 181–1825 | 2017–2019 | Cervical cancer | 1,776 | suppressed | | | | V1.0 |
| DMT initiation vs none | 181–1825 | 2017–2019 | Any cervical abnormality | 1,776 | reported | 61/1,767 | 47/1,767 | 1.23 (0.84–1.80) | V1.0 |
| DMT initiation vs none | 181–1825 | 2020–2022 | CIN2+ (diagnosis codes) | 2,180 | suppressed | | | | V1.0 |
| DMT initiation vs none | 181–1825 | 2020–2022 | CIN2+ or high-grade cytology | 2,180 | suppressed | | | | V1.0 |
| DMT initiation vs none | 181–1825 | 2020–2022 | Cervical cancer | 2,180 | zero events | 0/2,180 | 0/2,179 | | V1.0 |
| DMT initiation vs none | 181–1825 | 2020–2022 | Any cervical abnormality | 2,180 | reported | 66/2,171 | 51/2,168 | 1.16 (0.81–1.68) | V1.0 |
| DMT initiation vs none | 181–1825 | 2023–2025 | CIN2+ (diagnosis codes) | 2,049 | suppressed | | | | V1.0 |
| DMT initiation vs none | 181–1825 | 2023–2025 | CIN2+ or high-grade cytology | 2,049 | suppressed | | | | V1.0 |
| DMT initiation vs none | 181–1825 | 2023–2025 | Cervical cancer | 2,049 | zero events | | | | V1.0 |
| DMT initiation vs none | 181–1825 | 2023–2025 | Any cervical abnormality | 2,049 | reported | 26/2,040 | 18/2,039 | 1.14 (0.62–2.07) | V1.0 |
| DMT initiation vs none | 181–1825 | 2017–2019 | HPV positivity | 1,776 | reported | 26/1,757 | 20/1,759 | 1.22 (0.68–2.19) | V1.0 |
| DMT initiation vs none | 181–1825 | 2017–2019 | Anogenital warts | 1,776 | suppressed | | | | V1.0 |
| DMT initiation vs none | 181–1825 | 2017–2019 | Genital herpes | 1,776 | suppressed | | | | V1.0 |
| DMT initiation vs none | 181–1825 | 2017–2019 | Cervicitis | 1,776 | reported | 12/1,760 | 11/1,766 | 1.03 (0.45–2.33) | V1.0 |

| Comparison | Window | Years | Outcome | Matched per group | Status | Events/at risk, group 1 | Events/at risk, group 2 | HR (95% CI) | Release |
| --- | --- | --- | --- | --- | --- | --- | --- | --- | --- |
| DMT initiation vs none | 181–1825 | 2017–2019 | Vulvovaginitis | 1,776 | reported | 82/1,657 | 75/1,655 | 1.02 (0.75–1.40) | V1.0 |
| DMT initiation vs none | 181–1825 | 2017–2019 | Vulvovaginitis, broad definition | 1,776 | reported | 107/1,619 | 96/1,610 | 1.04 (0.79–1.37) | V1.0 |
| DMT initiation vs none | 181–1825 | 2017–2019 | Bartholin cyst or abscess | 1,776 | suppressed | | | | V1.0 |
| DMT initiation vs none | 181–1825 | 2020–2022 | HPV positivity | 2,180 | reported | 26/2,162 | 21/2,152 | 1.10 (0.62–1.96) | V1.0 |
| DMT initiation vs none | 181–1825 | 2020–2022 | Anogenital warts | 2,180 | suppressed | | | | V1.0 |
| DMT initiation vs none | 181–1825 | 2020–2022 | Genital herpes | 2,180 | reported | 18/2,148 | 17/2,155 | 0.96 (0.50–1.87) | V1.0 |
| DMT initiation vs none | 181–1825 | 2020–2022 | Cervicitis | 2,180 | suppressed | | | | V1.0 |
| DMT initiation vs none | 181–1825 | 2020–2022 | Vulvovaginitis | 2,180 | reported | 104/2,009 | 83/2,018 | 1.13 (0.85–1.51) | V1.0 |
| DMT initiation vs none | 181–1825 | 2020–2022 | Vulvovaginitis, broad definition | 2,180 | reported | 133/1,953 | 106/1,971 | 1.14 (0.88–1.47) | V1.0 |
| DMT initiation vs none | 181–1825 | 2020–2022 | Bartholin cyst or abscess | 2,180 | suppressed | | | | V1.0 |
| DMT initiation vs none | 181–1825 | 2023–2025 | HPV positivity | 2,049 | suppressed | | | | V1.0 |
| DMT initiation vs none | 181–1825 | 2023–2025 | Anogenital warts | 2,049 | suppressed | | | | V1.0 |
| DMT initiation vs none | 181–1825 | 2023–2025 | Genital herpes | 2,049 | suppressed | | | | V1.0 |
| DMT initiation vs none | 181–1825 | 2023–2025 | Cervicitis | 2,049 | suppressed | | | | V1.0 |
| DMT initiation vs none | 181–1825 | 2023–2025 | Vulvovaginitis | 2,049 | reported | 46/1,879 | 33/1,837 | 1.10 (0.70–1.72) | V1.0 |
| DMT initiation vs none | 181–1825 | 2023–2025 | Vulvovaginitis, broad definition | 2,049 | reported | 48/1,833 | 53/1,770 | 0.70 (0.47–1.03) | V1.0 |
| DMT initiation vs none | 181–1825 | 2023–2025 | Bartholin cyst or abscess | 2,049 | suppressed | | | | V1.0 |
| DMT initiation vs none | 181–1825 | 2017–2019 | Cervical screening | 1,776 | reported | 393/1,776 | 320/1,776 | 1.17 (1.01–1.36) | V1.0 |
| DMT initiation vs none | 181–1825 | 2017–2019 | Gynecological examination | 1,776 | reported | 328/1,776 | 291/1,776 | 1.07 (0.91–1.25) | V1.0 |
| DMT initiation vs none | 181–1825 | 2017–2019 | Colposcopy or cervical procedure | 1,776 | reported | 22/1,776 | 28/1,776 | 0.74 (0.42–1.28) | V1.0 |
| DMT initiation vs none | 181–1825 | 2017–2019 | Screening mammogram | 1,776 | reported | 424/1,776 | 414/1,776 | 0.97 (0.85–1.11) | V1.0 |
| DMT initiation vs none | 181–1825 | 2017–2019 | Pregnancy | 1,776 | reported | 78/1,776 | 117/1,776 | 0.62 (0.47–0.83) | V1.0 |
| DMT initiation vs none | 181–1825 | 2017–2019 | Preventive or wellness visit | 1,776 | reported | 675/1,776 | 601/1,776 | 1.08 (0.97–1.21) | V1.0 |
| DMT initiation vs none | 181–1825 | 2017–2019 | Ankle sprain (negative control) | 1,776 | reported | 49/1,776 | 46/1,776 | 1.00 (0.67–1.50) | V1.0 |
| DMT initiation vs none | 181–1825 | 2017–2019 | Impacted cerumen (negative control) | 1,776 | reported | 55/1,776 | 38/1,776 | 1.36 (0.90–2.06) | V1.0 |
| DMT initiation vs none | 181–1825 | 2017–2019 | Uterine leiomyoma (negative control) | 1,776 | reported | 74/1,776 | 54/1,776 | 1.29 (0.91–1.84) | V1.0 |
| DMT initiation vs none | 181–1825 | 2017–2019 | Herpes zoster (positive control) | 1,776 | reported | 39/1,749 | 32/1,747 | 1.14 (0.72–1.83) | V1.0 |
| DMT initiation vs none | 181–1825 | 2020–2022 | Cervical screening | 2,180 | reported | 487/2,180 | 402/2,180 | 1.12 (0.98–1.27) | V1.0 |
| DMT initiation vs none | 181–1825 | 2020–2022 | Gynecological examination | 2,180 | reported | 376/2,180 | 332/2,180 | 1.04 (0.90–1.20) | V1.0 |
| DMT initiation vs none | 181–1825 | 2020–2022 | Colposcopy or cervical procedure | 2,180 | reported | 39/2,180 | 25/2,180 | 1.40 (0.85–2.31) | V1.0 |
| DMT initiation vs none | 181–1825 | 2020–2022 | Screening mammogram | 2,180 | reported | 511/2,180 | 519/2,180 | 0.90 (0.79–1.01) | V1.0 |
| DMT initiation vs none | 181–1825 | 2020–2022 | Pregnancy | 2,180 | reported | 157/2,180 | 160/2,180 | 0.88 (0.71–1.10) | V1.0 |
| DMT initiation vs none | 181–1825 | 2020–2022 | Preventive or wellness visit | 2,180 | reported | 916/2,180 | 792/2,180 | 1.09 (0.99–1.20) | V1.0 |
| DMT initiation vs none | 181–1825 | 2020–2022 | Ankle sprain (negative control) | 2,180 | reported | 58/2,180 | 49/2,180 | 1.06 (0.72–1.55) | V1.0 |

| Comparison | Window | Years | Outcome | Matched per group | Status | Events/at risk, group 1 | Events/at risk, group 2 | HR (95% CI) | Release |
|---|---|---|---|---|---|---|---|---|---|
| DMT initiation vs none | 181–1825 | 2020–2022 | Impacted cerumen (negative control) | 2,180 | reported | 55/2,180 | 57/2,180 | 0.86 (0.60–1.25) | V1.0 |
| DMT initiation vs none | 181–1825 | 2020–2022 | Uterine leiomyoma (negative control) | 2,180 | reported | 96/2,180 | 88/2,180 | 0.98 (0.74–1.32) | V1.0 |
| DMT initiation vs none | 181–1825 | 2020–2022 | Herpes zoster (positive control) | 2,180 | reported | 49/2,141 | 31/2,141 | 1.42 (0.91–2.23) | V1.0 |
| DMT initiation vs none | 181–1825 | 2023–2025 | Cervical screening | 2,049 | reported | 251/2,049 | 197/2,049 | 1.03 (0.85–1.24) | V1.0 |
| DMT initiation vs none | 181–1825 | 2023–2025 | Gynecological examination | 2,049 | reported | 213/2,049 | 179/2,049 | 0.97 (0.79–1.18) | V1.0 |
| DMT initiation vs none | 181–1825 | 2023–2025 | Colposcopy or cervical procedure | 2,049 | suppressed | | | | V1.0 |
| DMT initiation vs none | 181–1825 | 2023–2025 | Screening mammogram | 2,049 | reported | 312/2,049 | 271/2,049 | 0.94 (0.80–1.11) | V1.0 |
| DMT initiation vs none | 181–1825 | 2023–2025 | Pregnancy | 2,049 | reported | 89/2,049 | 78/2,049 | 0.94 (0.69–1.27) | V1.0 |
| DMT initiation vs none | 181–1825 | 2023–2025 | Preventive or wellness visit | 2,049 | reported | 568/2,049 | 497/2,049 | 0.93 (0.82–1.04) | V1.0 |
| DMT initiation vs none | 181–1825 | 2023–2025 | Ankle sprain (negative control) | 2,049 | reported | 12/2,049 | 21/2,049 | 0.45 (0.22–0.92) | V1.0 |
| DMT initiation vs none | 181–1825 | 2023–2025 | Impacted cerumen (negative control) | 2,049 | reported | 24/2,049 | 19/2,049 | 1.00 (0.55–1.83) | V1.0 |
| DMT initiation vs none | 181–1825 | 2023–2025 | Uterine leiomyoma (negative control) | 2,049 | reported | 42/2,049 | 36/2,049 | 0.95 (0.61–1.48) | V1.0 |
| DMT initiation vs none | 181–1825 | 2023–2025 | Herpes zoster (positive control) | 2,049 | suppressed | | | | V1.0 |
| Moderate or high vs low | 1–1825 | 2017–2019 | CIN2+ (diagnosis codes) | 2,856 | suppressed | | | | V1.0 |
| Moderate or high vs low | 1–1825 | 2017–2019 | Cervical cancer | 2,856 | suppressed | | | | V1.0 |
| Moderate or high vs low | 1–1825 | 2017–2019 | Bartholin cyst or abscess | 2,856 | suppressed | | | | V1.0 |
| Moderate or high vs low | 1–1825 | 2017–2019 | Any cervical abnormality | 2,856 | reported | 73/2,763 | 60/2,754 | 1.22 (0.86–1.71) | V1.0 |
| Moderate or high vs low | 1–1825 | 2017–2019 | HPV positivity | 2,856 | reported | 46/2,814 | 35/2,818 | 1.32 (0.85–2.05) | V1.0 |
| Moderate or high vs low | 1–1825 | 2017–2019 | Genital herpes | 2,856 | reported | 19/2,829 | 18/2,830 | 1.06 (0.56–2.02) | V1.0 |
| Moderate or high vs low | 1–1825 | 2017–2019 | Cervicitis | 2,856 | reported | 22/2,839 | 17/2,836 | 1.30 (0.69–2.45) | V1.0 |
| Moderate or high vs low | 1–1825 | 2017–2019 | Vulvovaginitis | 2,856 | reported | 129/2,710 | 96/2,691 | 1.35 (1.03–1.75) | V1.0 |
| Moderate or high vs low | 1–1825 | 2017–2019 | Herpes zoster (positive control) | 2,856 | reported | 77/2,796 | 56/2,806 | 1.39 (0.99–1.97) | V1.0 |
| Moderate or high vs low | 1–1825 | 2017–2019 | Impacted cerumen (negative control) | 2,856 | reported | 72/2,789 | 75/2,798 | 0.97 (0.70–1.34) | V1.0 |
| Moderate or high vs low | 1–1825 | 2017–2019 | Cervical screening | 2,857 | reported | 572/2,857 | 610/2,857 | 0.93 (0.83–1.05) | V1.0 |
| Moderate or high vs low | 1–1825 | 2017–2019 | Gynecological examination | 2,857 | reported | 448/2,857 | 507/2,857 | 0.87 (0.77–0.99) | V1.0 |
| Moderate or high vs low | 1–1825 | 2017–2019 | Colposcopy or cervical procedure | 2,857 | reported | 55/2,857 | 38/2,857 | 1.46 (0.97–2.21) | V1.0 |
| Moderate or high vs low | 1–1825 | 2017–2019 | Screening mammogram | 2,857 | reported | 799/2,857 | 790/2,857 | 1.02 (0.92–1.13) | V1.0 |
| Moderate or high vs low | 1–1825 | 2017–2019 | Pregnancy | 2,857 | reported | 79/2,857 | 145/2,857 | 0.54 (0.41–0.71) | V1.0 |
| Moderate or high vs low | 1–1825 | 2017–2019 | Ankle sprain (negative control) | 2,857 | reported | 73/2,857 | 80/2,857 | 0.91 (0.67–1.26) | V1.0 |
| Moderate or high vs low | 1–1825 | 2020–2022 | CIN2+ (diagnosis codes) | 1,961 | suppressed | | | | V1.0 |
| Moderate or high vs low | 1–1825 | 2020–2022 | Cervical cancer | 1,961 | suppressed | | | | V1.0 |
| Moderate or high vs low | 1–1825 | 2020–2022 | Bartholin cyst or abscess | 1,961 | suppressed | | | | V1.0 |
| Moderate or high vs low | 1–1825 | 2020–2022 | Any cervical abnormality | 1,961 | reported | 45/1,889 | 49/1,891 | 0.92 (0.62–1.39) | V1.0 |
| Moderate or high vs low | 1–1825 | 2020–2022 | HPV positivity | 1,961 | reported | 26/1,922 | 25/1,925 | 1.05 (0.61–1.82) | V1.0 |
| Moderate or high vs low | 1–1825 | 2020–2022 | Genital herpes | 1,961 | reported | 14/1,933 | 16/1,938 | 0.87 (0.43–1.79) | V1.0 |

| Comparison | Window | Years | Outcome | Matched per group | Status | Events/at risk, group 1 | Events/at risk, group 2 | HR (95% CI) | Release |
|---|---|---|---|---|---|---|---|---|---|
| Moderate or high vs low | 1–1825 | 2020–2022 | Cervicitis | 1,961 | reported | 16/1,940 | 12/1,947 | 1.36 (0.64–2.88) | V1.0 |
| Moderate or high vs low | 1–1825 | 2020–2022 | Vulvovaginitis | 1,961 | reported | 81/1,835 | 85/1,834 | 0.97 (0.71–1.31) | V1.0 |
| Moderate or high vs low | 1–1825 | 2020–2022 | Herpes zoster (positive control) | 1,961 | reported | 40/1,923 | 38/1,922 | 1.06 (0.68–1.65) | V1.0 |
| Moderate or high vs low | 1–1825 | 2020–2022 | Impacted cerumen (negative control) | 1,961 | reported | 50/1,918 | 61/1,912 | 0.83 (0.57–1.20) | V1.0 |
| Moderate or high vs low | 1–1825 | 2020–2022 | Cervical screening | 1,959 | reported | 424/1,959 | 454/1,959 | 0.93 (0.81–1.06) | V1.0 |
| Moderate or high vs low | 1–1825 | 2020–2022 | Gynecological examination | 1,959 | reported | 340/1,959 | 377/1,959 | 0.89 (0.77–1.03) | V1.0 |
| Moderate or high vs low | 1–1825 | 2020–2022 | Colposcopy or cervical procedure | 1,959 | reported | 32/1,959 | 34/1,959 | 0.94 (0.58–1.53) | V1.0 |
| Moderate or high vs low | 1–1825 | 2020–2022 | Screening mammogram | 1,959 | reported | 619/1,959 | 617/1,959 | 1.00 (0.90–1.12) | V1.0 |
| Moderate or high vs low | 1–1825 | 2020–2022 | Pregnancy | 1,959 | reported | 85/1,959 | 101/1,959 | 0.84 (0.63–1.12) | V1.0 |
| Moderate or high vs low | 1–1825 | 2020–2022 | Ankle sprain (negative control) | 1,959 | reported | 41/1,959 | 45/1,959 | 0.92 (0.60–1.40) | V1.0 |
| Moderate or high vs low | 1–1825 | 2023–2025 | CIN2+ (diagnosis codes) | 957 | suppressed | | | | V1.0 |
| Moderate or high vs low | 1–1825 | 2023–2025 | Cervical cancer | 957 | suppressed | | | | V1.0 |
| Moderate or high vs low | 1–1825 | 2023–2025 | Any cervical abnormality | 957 | suppressed | | | | V1.0 |
| Moderate or high vs low | 1–1825 | 2023–2025 | HPV positivity | 957 | suppressed | | | | V1.0 |
| Moderate or high vs low | 1–1825 | 2023–2025 | Genital herpes | 957 | suppressed | | | | V1.0 |
| Moderate or high vs low | 1–1825 | 2023–2025 | Cervicitis | 957 | suppressed | | | | V1.0 |
| Moderate or high vs low | 1–1825 | 2023–2025 | Bartholin cyst or abscess | 957 | suppressed | | | | V1.0 |
| Moderate or high vs low | 1–1825 | 2023–2025 | Herpes zoster (positive control) | 957 | suppressed | | | | V1.0 |
| Moderate or high vs low | 1–1825 | 2023–2025 | Impacted cerumen (negative control) | 957 | suppressed | | | | V1.0 |
| Moderate or high vs low | 1–1825 | 2023–2025 | Vulvovaginitis | 957 | reported | 12/904 | 13/893 | 0.94 (0.43–2.05) | V1.0 |
| Moderate or high vs low | 1–1825 | 2023–2025 | Cervical screening | 957 | reported | 117/957 | 121/957 | 0.97 (0.75–1.25) | V1.0 |
| Moderate or high vs low | 1–1825 | 2023–2025 | Gynecological examination | 957 | reported | 105/957 | 103/957 | 1.02 (0.78–1.34) | V1.0 |
| Moderate or high vs low | 1–1825 | 2023–2025 | Colposcopy or cervical procedure | 957 | suppressed | | | | V1.0 |
| Moderate or high vs low | 1–1825 | 2023–2025 | Screening mammogram | 957 | reported | 244/957 | 257/957 | 0.90 (0.76–1.07) | V1.0 |
| Moderate or high vs low | 1–1825 | 2023–2025 | Pregnancy | 957 | reported | 20/957 | 31/957 | 0.64 (0.37–1.13) | V1.0 |
| Moderate or high vs low | 1–1825 | 2023–2025 | Ankle sprain (negative control) | 957 | suppressed | | | | V1.0 |
| High (anti-CD20) vs low | 1–1825 | 2017–2019 | CIN2+ (diagnosis codes) | 1,301 | suppressed | | | | V1.0 |
| High (anti-CD20) vs low | 1–1825 | 2017–2019 | Cervical cancer | 1,301 | suppressed | | | | V1.0 |
| High (anti-CD20) vs low | 1–1825 | 2017–2019 | Genital herpes | 1,301 | suppressed | | | | V1.0 |
| High (anti-CD20) vs low | 1–1825 | 2017–2019 | Bartholin cyst or abscess | 1,301 | suppressed | | | | V1.0 |
| High (anti-CD20) vs low | 1–1825 | 2017–2019 | Any cervical abnormality | 1,301 | reported | 35/1,265 | 31/1,250 | 1.11 (0.69–1.81) | V1.0 |
| High (anti-CD20) vs low | 1–1825 | 2017–2019 | HPV positivity | 1,301 | reported | 19/1,287 | 18/1,283 | 1.05 (0.55–2.00) | V1.0 |
| High (anti-CD20) vs low | 1–1825 | 2017–2019 | Cervicitis | 1,301 | reported | 11/1,294 | 12/1,292 | 0.91 (0.40–2.07) | V1.0 |
| High (anti-CD20) vs low | 1–1825 | 2017–2019 | Vulvovaginitis | 1,301 | reported | 59/1,232 | 41/1,220 | 1.42 (0.96–2.12) | V1.0 |
| High (anti-CD20) vs low | 1–1825 | 2017–2019 | Herpes zoster (positive control) | 1,301 | reported | 32/1,277 | 26/1,282 | 1.24 (0.74–2.08) | V1.0 |

| Comparison | Window | Years | Outcome | Matched per group | Status | Events/at risk, group 1 | Events/at risk, group 2 | HR (95% CI) | Release |
|---|---|---|---|---|---|---|---|---|---|
| High (anti-CD20) vs low | 1–1825 | 2017–2019 | Impacted cerumen (negative control) | 1,301 | reported | 34/1,271 | 42/1,278 | 0.81 (0.51–1.27) | V1.0 |
| High (anti-CD20) vs low | 1–1825 | 2020–2022 | CIN2+ (diagnosis codes) | 1,637 | suppressed | | | | V1.0 |
| High (anti-CD20) vs low | 1–1825 | 2020–2022 | Cervical cancer | 1,637 | suppressed | | | | V1.0 |
| High (anti-CD20) vs low | 1–1825 | 2020–2022 | Cervicitis | 1,637 | suppressed | | | | V1.0 |
| High (anti-CD20) vs low | 1–1825 | 2020–2022 | Bartholin cyst or abscess | 1,637 | suppressed | | | | V1.0 |
| High (anti-CD20) vs low | 1–1825 | 2020–2022 | Any cervical abnormality | 1,637 | reported | 42/1,573 | 43/1,576 | 0.98 (0.64–1.50) | V1.0 |
| High (anti-CD20) vs low | 1–1825 | 2020–2022 | HPV positivity | 1,637 | reported | 20/1,601 | 23/1,603 | 0.87 (0.48–1.59) | V1.0 |
| High (anti-CD20) vs low | 1–1825 | 2020–2022 | Genital herpes | 1,637 | reported | 14/1,615 | 14/1,616 | 1.00 (0.48–2.10) | V1.0 |
| High (anti-CD20) vs low | 1–1825 | 2020–2022 | Vulvovaginitis | 1,637 | reported | 83/1,544 | 71/1,530 | 1.19 (0.86–1.63) | V1.0 |
| High (anti-CD20) vs low | 1–1825 | 2020–2022 | Herpes zoster (positive control) | 1,637 | reported | 35/1,597 | 31/1,610 | 1.15 (0.71–1.86) | V1.0 |
| High (anti-CD20) vs low | 1–1825 | 2020–2022 | Impacted cerumen (negative control) | 1,637 | reported | 44/1,600 | 48/1,597 | 0.92 (0.61–1.38) | V1.0 |
| High (anti-CD20) vs low | 1–1825 | 2023–2025 | CIN2+ (diagnosis codes) | 945 | suppressed | | | | V1.0 |
| High (anti-CD20) vs low | 1–1825 | 2023–2025 | Cervical cancer | 945 | suppressed | | | | V1.0 |
| High (anti-CD20) vs low | 1–1825 | 2023–2025 | Any cervical abnormality | 945 | suppressed | | | | V1.0 |
| High (anti-CD20) vs low | 1–1825 | 2023–2025 | HPV positivity | 945 | suppressed | | | | V1.0 |
| High (anti-CD20) vs low | 1–1825 | 2023–2025 | Genital herpes | 945 | suppressed | | | | V1.0 |
| High (anti-CD20) vs low | 1–1825 | 2023–2025 | Cervicitis | 945 | suppressed | | | | V1.0 |
| High (anti-CD20) vs low | 1–1825 | 2023–2025 | Bartholin cyst or abscess | 945 | suppressed | | | | V1.0 |
| High (anti-CD20) vs low | 1–1825 | 2023–2025 | Herpes zoster (positive control) | 945 | suppressed | | | | V1.0 |
| High (anti-CD20) vs low | 1–1825 | 2023–2025 | Impacted cerumen (negative control) | 945 | suppressed | | | | V1.0 |
| High (anti-CD20) vs low | 1–1825 | 2023–2025 | Vulvovaginitis | 945 | reported | 19/885 | 13/882 | 1.54 (0.76–3.12) | V1.0 |
| Moderate vs low | 1–1825 | 2017–2019 | CIN2+ (diagnosis codes) | 2,242 | suppressed | | | | V1.0 |
| Moderate vs low | 1–1825 | 2017–2019 | Cervical cancer | 2,242 | suppressed | | | | V1.0 |
| Moderate vs low | 1–1825 | 2017–2019 | Bartholin cyst or abscess | 2,242 | suppressed | | | | V1.0 |
| Moderate vs low | 1–1825 | 2017–2019 | Any cervical abnormality | 2,242 | reported | 66/2,152 | 51/2,152 | 1.30 (0.90–1.88) | V1.0 |
| Moderate vs low | 1–1825 | 2017–2019 | HPV positivity | 2,242 | reported | 35/2,208 | 32/2,208 | 1.10 (0.68–1.78) | V1.0 |
| Moderate vs low | 1–1825 | 2017–2019 | Genital herpes | 2,242 | reported | 15/2,219 | 14/2,217 | 1.08 (0.52–2.24) | V1.0 |
| Moderate vs low | 1–1825 | 2017–2019 | Cervicitis | 2,242 | reported | 19/2,224 | 16/2,225 | 1.20 (0.62–2.33) | V1.0 |
| Moderate vs low | 1–1825 | 2017–2019 | Vulvovaginitis | 2,242 | reported | 106/2,114 | 83/2,105 | 1.29 (0.96–1.71) | V1.0 |
| Moderate vs low | 1–1825 | 2017–2019 | Herpes zoster (positive control) | 2,242 | reported | 65/2,195 | 47/2,210 | 1.41 (0.97–2.06) | V1.0 |
| Moderate vs low | 1–1825 | 2017–2019 | Impacted cerumen (negative control) | 2,242 | reported | 48/2,184 | 58/2,198 | 0.84 (0.57–1.23) | V1.0 |
| Moderate vs low | 1–1825 | 2020–2022 | CIN2+ (diagnosis codes) | 1,710 | suppressed | | | | V1.0 |
| Moderate vs low | 1–1825 | 2020–2022 | Cervical cancer | 1,710 | suppressed | | | | V1.0 |
| Moderate vs low | 1–1825 | 2020–2022 | Cervicitis | 1,710 | suppressed | | | | V1.0 |
| Moderate vs low | 1–1825 | 2020–2022 | Bartholin cyst or abscess | 1,710 | suppressed | | | | V1.0 |
| Moderate vs low | 1–1825 | 2020–2022 | Any cervical abnormality | 1,710 | reported | 43/1,650 | 46/1,645 | 0.94 (0.62–1.42) | V1.0 |

| Comparison | Window | Years | Outcome | Matched per group | Status | Events/at risk, group 1 | Events/at risk, group 2 | HR (95% CI) | Release |
|---|---|---|---|---|---|---|---|---|---|
| Moderate vs low | 1–1825 | 2020–2022 | HPV positivity | 1,710 | reported | 24/1,685 | 23/1,675 | 1.05 (0.59–1.86) | V1.0 |
| Moderate vs low | 1–1825 | 2020–2022 | Genital herpes | 1,710 | reported | 16/1,683 | 15/1,687 | 1.07 (0.53–2.17) | V1.0 |
| Moderate vs low | 1–1825 | 2020–2022 | Vulvovaginitis | 1,710 | reported | 73/1,611 | 76/1,593 | 0.96 (0.69–1.32) | V1.0 |
| Moderate vs low | 1–1825 | 2020–2022 | Herpes zoster (positive control) | 1,710 | reported | 45/1,668 | 35/1,678 | 1.31 (0.84–2.03) | V1.0 |
| Moderate vs low | 1–1825 | 2020–2022 | Impacted cerumen (negative control) | 1,710 | reported | 33/1,661 | 51/1,666 | 0.65 (0.42–1.01) | V1.0 |
| Moderate vs low | 1–1825 | 2023–2025 | CIN2+ (diagnosis codes) | 894 | suppressed | | | | V1.0 |
| Moderate vs low | 1–1825 | 2023–2025 | Cervical cancer | 894 | suppressed | | | | V1.0 |
| Moderate vs low | 1–1825 | 2023–2025 | Any cervical abnormality | 894 | suppressed | | | | V1.0 |
| Moderate vs low | 1–1825 | 2023–2025 | HPV positivity | 894 | suppressed | | | | V1.0 |
| Moderate vs low | 1–1825 | 2023–2025 | Genital herpes | 894 | suppressed | | | | V1.0 |
| Moderate vs low | 1–1825 | 2023–2025 | Cervicitis | 894 | suppressed | | | | V1.0 |
| Moderate vs low | 1–1825 | 2023–2025 | Bartholin cyst or abscess | 894 | suppressed | | | | V1.0 |
| Moderate vs low | 1–1825 | 2023–2025 | Herpes zoster (positive control) | 894 | suppressed | | | | V1.0 |
| Moderate vs low | 1–1825 | 2023–2025 | Impacted cerumen (negative control) | 894 | suppressed | | | | V1.0 |
| Moderate vs low | 1–1825 | 2023–2025 | Vulvovaginitis | 894 | reported | 17/843 | 12/837 | 1.44 (0.69–3.02) | V1.0 |
| High (anti-CD20) vs moderate | 1–1825 | 2017–2019 | CIN2+ (diagnosis codes) | 1,266 | suppressed | | | | V1.0 |
| High (anti-CD20) vs moderate | 1–1825 | 2017–2019 | Cervical cancer | 1,266 | suppressed | | | | V1.0 |
| High (anti-CD20) vs moderate | 1–1825 | 2017–2019 | Genital herpes | 1,266 | suppressed | | | | V1.0 |
| High (anti-CD20) vs moderate | 1–1825 | 2017–2019 | Cervicitis | 1,266 | suppressed | | | | V1.0 |
| High (anti-CD20) vs moderate | 1–1825 | 2017–2019 | Bartholin cyst or abscess | 1,266 | suppressed | | | | V1.0 |
| High (anti-CD20) vs moderate | 1–1825 | 2017–2019 | Any cervical abnormality | 1,266 | reported | 36/1,227 | 31/1,213 | 1.15 (0.71–1.85) | V1.0 |
| High (anti-CD20) vs moderate | 1–1825 | 2017–2019 | HPV positivity | 1,266 | reported | 22/1,253 | 21/1,244 | 1.03 (0.57–1.88) | V1.0 |
| High (anti-CD20) vs moderate | 1–1825 | 2017–2019 | Vulvovaginitis | 1,266 | reported | 59/1,194 | 59/1,190 | 0.99 (0.69–1.41) | V1.0 |
| High (anti-CD20) vs moderate | 1–1825 | 2017–2019 | Herpes zoster (positive control) | 1,266 | reported | 32/1,241 | 35/1,238 | 0.90 (0.56–1.46) | V1.0 |
| High (anti-CD20) vs moderate | 1–1825 | 2017–2019 | Impacted cerumen (negative control) | 1,266 | reported | 34/1,235 | 24/1,232 | 1.40 (0.83–2.36) | V1.0 |
| High (anti-CD20) vs moderate | 1–1825 | 2020–2022 | CIN2+ (diagnosis codes) | 1,902 | suppressed | | | | V1.0 |
| High (anti-CD20) vs moderate | 1–1825 | 2020–2022 | Cervical cancer | 1,902 | suppressed | | | | V1.0 |
| High (anti-CD20) vs moderate | 1–1825 | 2020–2022 | Bartholin cyst or abscess | 1,902 | suppressed | | | | V1.0 |
| High (anti-CD20) vs moderate | 1–1825 | 2020–2022 | Any cervical abnormality | 1,902 | reported | 53/1,816 | 45/1,825 | 1.19 (0.80–1.76) | V1.0 |
| High (anti-CD20) vs moderate | 1–1825 | 2020–2022 | HPV positivity | 1,902 | reported | 27/1,855 | 26/1,870 | 1.05 (0.61–1.80) | V1.0 |

| Comparison | Window | Years | Outcome | Matched per group | Status | Events/at risk, group 1 | Events/at risk, group 2 | HR (95% CI) | Release |
|---|---|---|---|---|---|---|---|---|---|
| High (anti-CD20) vs moderate | 1–1825 | 2020–2022 | Genital herpes | 1,902 | reported | 16/1,880 | 17/1,870 | 0.92 (0.47–1.83) | V1.0 |
| High (anti-CD20) vs moderate | 1–1825 | 2020–2022 | Cervicitis | 1,902 | reported | 17/1,880 | 12/1,880 | 1.42 (0.68–2.97) | V1.0 |
| High (anti-CD20) vs moderate | 1–1825 | 2020–2022 | Vulvovaginitis | 1,902 | reported | 97/1,770 | 79/1,778 | 1.23 (0.92–1.66) | V1.0 |
| High (anti-CD20) vs moderate | 1–1825 | 2020–2022 | Herpes zoster (positive control) | 1,902 | reported | 32/1,863 | 46/1,866 | 0.69 (0.44–1.09) | V1.0 |
| High (anti-CD20) vs moderate | 1–1825 | 2020–2022 | Impacted cerumen (negative control) | 1,902 | reported | 48/1,853 | 36/1,851 | 1.32 (0.86–2.04) | V1.0 |
| High (anti-CD20) vs moderate | 1–1825 | 2023–2025 | CIN2+ (diagnosis codes) | 1,448 | suppressed | | | | V1.0 |
| High (anti-CD20) vs moderate | 1–1825 | 2023–2025 | Cervical cancer | 1,448 | suppressed | | | | V1.0 |
| High (anti-CD20) vs moderate | 1–1825 | 2023–2025 | HPV positivity | 1,448 | suppressed | | | | V1.0 |
| High (anti-CD20) vs moderate | 1–1825 | 2023–2025 | Genital herpes | 1,448 | suppressed | | | | V1.0 |
| High (anti-CD20) vs moderate | 1–1825 | 2023–2025 | Cervicitis | 1,448 | suppressed | | | | V1.0 |
| High (anti-CD20) vs moderate | 1–1825 | 2023–2025 | Bartholin cyst or abscess | 1,448 | suppressed | | | | V1.0 |
| High (anti-CD20) vs moderate | 1–1825 | 2023–2025 | Any cervical abnormality | 1,448 | reported | 25/1,378 | 17/1,381 | 1.50 (0.81–2.77) | V1.0 |
| High (anti-CD20) vs moderate | 1–1825 | 2023–2025 | Vulvovaginitis | 1,448 | reported | 35/1,335 | 27/1,349 | 1.32 (0.80–2.19) | V1.0 |
| High (anti-CD20) vs moderate | 1–1825 | 2023–2025 | Herpes zoster (positive control) | 1,448 | reported | 15/1,416 | 15/1,421 | 1.04 (0.51–2.12) | V1.0 |
| High (anti-CD20) vs moderate | 1–1825 | 2023–2025 | Impacted cerumen (negative control) | 1,448 | reported | 16/1,400 | 20/1,396 | 0.80 (0.42–1.55) | V1.0 |
| Higher-efficacy (pooled) vs other | 1–1825 | 2017–2019 | CIN2+ (diagnosis codes) | 1,807 | suppressed | | | | V1.0 |
| Higher-efficacy (pooled) vs other | 1–1825 | 2017–2019 | Cervical cancer | 1,807 | suppressed | | | | V1.0 |
| Higher-efficacy (pooled) vs other | 1–1825 | 2017–2019 | Genital herpes | 1,807 | suppressed | | | | V1.0 |
| Higher-efficacy (pooled) vs other | 1–1825 | 2017–2019 | Bartholin cyst or abscess | 1,807 | suppressed | | | | V1.0 |
| Higher-efficacy (pooled) vs other | 1–1825 | 2017–2019 | Any cervical abnormality | 1,807 | reported | 51/1,741 | 50/1,732 | 1.01 (0.68–1.49) | V1.0 |
| Higher-efficacy (pooled) vs other | 1–1825 | 2017–2019 | HPV positivity | 1,807 | reported | 30/1,785 | 24/1,779 | 1.24 (0.72–2.11) | V1.0 |
| Higher-efficacy (pooled) vs other | 1–1825 | 2017–2019 | Cervicitis | 1,807 | reported | 15/1,793 | 18/1,795 | 0.83 (0.42–1.64) | V1.0 |
| Higher-efficacy (pooled) vs other | 1–1825 | 2017–2019 | Vulvovaginitis | 1,807 | reported | 94/1,703 | 61/1,702 | 1.54 (1.11–2.12) | V1.0 |
| Higher-efficacy (pooled) vs other | 1–1825 | 2017–2019 | Herpes zoster (positive control) | 1,807 | reported | 44/1,771 | 38/1,779 | 1.16 (0.75–1.78) | V1.0 |
| Higher-efficacy (pooled) vs other | 1–1825 | 2017–2019 | Impacted cerumen (negative control) | 1,807 | reported | 48/1,763 | 46/1,772 | 1.04 (0.69–1.55) | V1.0 |
| Higher-efficacy (pooled) vs other | 1–1825 | 2017–2019 | Cervical screening | 1,770 | reported | 360/1,770 | 379/1,770 | 0.94 (0.81–1.08) | V1.0 |
| Higher-efficacy (pooled) vs other | 1–1825 | 2017–2019 | Gynecological examination | 1,770 | reported | 279/1,770 | 315/1,770 | 0.87 (0.74–1.02) | V1.0 |

| Comparison | Window | Years | Outcome | Matched per group | Status | Events/at risk, group 1 | Events/at risk, group 2 | HR (95% CI) | Release |
| --- | --- | --- | --- | --- | --- | --- | --- | --- | --- |
| Higher-efficacy (pooled) vs other | 1–1825 | 2017–2019 | Colposcopy or cervical procedure | 1,770 | reported | 33/1,770 | 22/1,770 | 1.50 (0.88–2.58) | V1.0 |
| Higher-efficacy (pooled) vs other | 1–1825 | 2017–2019 | Screening mammogram | 1,770 | reported | 443/1,770 | 461/1,770 | 0.94 (0.83–1.07) | V1.0 |
| Higher-efficacy (pooled) vs other | 1–1825 | 2017–2019 | Pregnancy | 1,770 | reported | 78/1,770 | 84/1,770 | 0.92 (0.68–1.26) | V1.0 |
| Higher-efficacy (pooled) vs other | 1–1825 | 2017–2019 | Ankle sprain (negative control) | 1,770 | reported | 40/1,770 | 59/1,770 | 0.67 (0.45–1.00) | V1.0 |
| Higher-efficacy (pooled) vs other | 1–1825 | 2020–2022 | CIN2+ (diagnosis codes) | 2,519 | suppressed | | | | V1.0 |
| Higher-efficacy (pooled) vs other | 1–1825 | 2020–2022 | Cervical cancer | 2,519 | suppressed | | | | V1.0 |
| Higher-efficacy (pooled) vs other | 1–1825 | 2020–2022 | Bartholin cyst or abscess | 2,519 | suppressed | | | | V1.0 |
| Higher-efficacy (pooled) vs other | 1–1825 | 2020–2022 | Any cervical abnormality | 2,519 | reported | 70/2,418 | 61/2,412 | 1.16 (0.82–1.63) | V1.0 |
| Higher-efficacy (pooled) vs other | 1–1825 | 2020–2022 | HPV positivity | 2,519 | reported | 31/2,468 | 37/2,466 | 0.84 (0.52–1.36) | V1.0 |
| Higher-efficacy (pooled) vs other | 1–1825 | 2020–2022 | Genital herpes | 2,519 | reported | 23/2,481 | 23/2,487 | 1.00 (0.56–1.78) | V1.0 |
| Higher-efficacy (pooled) vs other | 1–1825 | 2020–2022 | Cervicitis | 2,519 | reported | 17/2,491 | 23/2,493 | 0.75 (0.40–1.41) | V1.0 |
| Higher-efficacy (pooled) vs other | 1–1825 | 2020–2022 | Vulvovaginitis | 2,519 | reported | 137/2,344 | 105/2,367 | 1.35 (1.05–1.74) | V1.0 |
| Higher-efficacy (pooled) vs other | 1–1825 | 2020–2022 | Herpes zoster (positive control) | 2,519 | reported | 43/2,466 | 46/2,475 | 0.95 (0.62–1.44) | V1.0 |
| Higher-efficacy (pooled) vs other | 1–1825 | 2020–2022 | Impacted cerumen (negative control) | 2,519 | reported | 64/2,462 | 60/2,460 | 1.08 (0.76–1.53) | V1.0 |
| Higher-efficacy (pooled) vs other | 1–1825 | 2020–2022 | Cervical screening | 2,519 | reported | 578/2,519 | 564/2,519 | 1.03 (0.92–1.16) | V1.0 |
| Higher-efficacy (pooled) vs other | 1–1825 | 2020–2022 | Gynecological examination | 2,519 | reported | 458/2,519 | 449/2,519 | 1.02 (0.90–1.16) | V1.0 |
| Higher-efficacy (pooled) vs other | 1–1825 | 2020–2022 | Colposcopy or cervical procedure | 2,519 | reported | 46/2,519 | 43/2,519 | 1.07 (0.71–1.63) | V1.0 |
| Higher-efficacy (pooled) vs other | 1–1825 | 2020–2022 | Screening mammogram | 2,519 | reported | 692/2,519 | 675/2,519 | 1.04 (0.93–1.16) | V1.0 |
| Higher-efficacy (pooled) vs other | 1–1825 | 2020–2022 | Pregnancy | 2,519 | reported | 155/2,519 | 156/2,519 | 0.99 (0.80–1.24) | V1.0 |
| Higher-efficacy (pooled) vs other | 1–1825 | 2020–2022 | Ankle sprain (negative control) | 2,519 | reported | 68/2,519 | 73/2,519 | 0.94 (0.67–1.30) | V1.0 |
| Higher-efficacy (pooled) vs other | 1–1825 | 2023–2025 | CIN2+ (diagnosis codes) | 1,851 | suppressed | | | | V1.0 |
| Higher-efficacy (pooled) vs other | 1–1825 | 2023–2025 | Cervical cancer | 1,851 | suppressed | | | | V1.0 |
| Higher-efficacy (pooled) vs other | 1–1825 | 2023–2025 | Genital herpes | 1,851 | suppressed | | | | V1.0 |
| Higher-efficacy (pooled) vs other | 1–1825 | 2023–2025 | Cervicitis | 1,851 | suppressed | | | | V1.0 |
| Higher-efficacy (pooled) vs other | 1–1825 | 2023–2025 | Bartholin cyst or abscess | 1,851 | suppressed | | | | V1.0 |
| Higher-efficacy (pooled) vs other | 1–1825 | 2023–2025 | Any cervical abnormality | 1,851 | reported | 26/1,749 | 21/1,755 | 1.28 (0.72–2.28) | V1.0 |
| Higher-efficacy (pooled) vs other | 1–1825 | 2023–2025 | HPV positivity | 1,851 | reported | 15/1,801 | 16/1,816 | 0.97 (0.48–1.96) | V1.0 |

| Comparison | Window | Years | Outcome | Matched per group | Status | Events/at risk, group 1 | Events/at risk, group 2 | HR (95% CI) | Release |
|---|---|---|---|---|---|---|---|---|---|
| Higher-efficacy (pooled) vs other | 1–1825 | 2023–2025 | Vulvovaginitis | 1,851 | reported | 40/1,722 | 30/1,718 | 1.37 (0.85–2.20) | V1.0 |
| Higher-efficacy (pooled) vs other | 1–1825 | 2023–2025 | Herpes zoster (positive control) | 1,851 | reported | 17/1,816 | 18/1,819 | 0.97 (0.50–1.89) | V1.0 |
| Higher-efficacy (pooled) vs other | 1–1825 | 2023–2025 | Impacted cerumen (negative control) | 1,851 | reported | 22/1,793 | 20/1,785 | 1.12 (0.61–2.05) | V1.0 |
| Higher-efficacy (pooled) vs other | 1–1825 | 2023–2025 | Cervical screening | 1,851 | reported | 242/1,851 | 253/1,851 | 0.98 (0.82–1.17) | V1.0 |
| Higher-efficacy (pooled) vs other | 1–1825 | 2023–2025 | Gynecological examination | 1,851 | reported | 185/1,851 | 227/1,851 | 0.82 (0.67–0.99) | V1.0 |
| Higher-efficacy (pooled) vs other | 1–1825 | 2023–2025 | Colposcopy or cervical procedure | 1,851 | reported | 16/1,851 | 18/1,851 | 0.90 (0.46–1.76) | V1.0 |
| Higher-efficacy (pooled) vs other | 1–1825 | 2023–2025 | Screening mammogram | 1,851 | reported | 430/1,851 | 461/1,851 | 0.93 (0.81–1.05) | V1.0 |
| Higher-efficacy (pooled) vs other | 1–1825 | 2023–2025 | Pregnancy | 1,851 | reported | 44/1,851 | 49/1,851 | 0.91 (0.61–1.37) | V1.0 |
| Higher-efficacy (pooled) vs other | 1–1825 | 2023–2025 | Ankle sprain (negative control) | 1,851 | reported | 24/1,851 | 14/1,851 | 1.78 (0.92–3.45) | V1.0 |
| Anti-CD20 vs other | 1–1825 | 2017–2019 | CIN2+ (diagnosis codes) | 1,325 | suppressed | | | | V1.0 |
| Anti-CD20 vs other | 1–1825 | 2017–2019 | Cervical cancer | 1,325 | suppressed | | | | V1.0 |
| Anti-CD20 vs other | 1–1825 | 2017–2019 | Genital herpes | 1,325 | suppressed | | | | V1.0 |
| Anti-CD20 vs other | 1–1825 | 2017–2019 | Cervicitis | 1,325 | suppressed | | | | V1.0 |
| Anti-CD20 vs other | 1–1825 | 2017–2019 | Bartholin cyst or abscess | 1,325 | suppressed | | | | V1.0 |
| Anti-CD20 vs other | 1–1825 | 2017–2019 | Any cervical abnormality | 1,325 | reported | 35/1,285 | 43/1,282 | 0.81 (0.52–1.26) | V1.0 |
| Anti-CD20 vs other | 1–1825 | 2017–2019 | HPV positivity | 1,325 | reported | 21/1,311 | 22/1,306 | 0.94 (0.52–1.72) | V1.0 |
| Anti-CD20 vs other | 1–1825 | 2017–2019 | Vulvovaginitis | 1,325 | reported | 64/1,251 | 44/1,246 | 1.44 (0.98–2.12) | V1.0 |
| Anti-CD20 vs other | 1–1825 | 2017–2019 | Herpes zoster (positive control) | 1,325 | reported | 33/1,298 | 26/1,296 | 1.27 (0.76–2.12) | V1.0 |
| Anti-CD20 vs other | 1–1825 | 2017–2019 | Impacted cerumen (negative control) | 1,325 | reported | 35/1,295 | 42/1,292 | 0.82 (0.53–1.29) | V1.0 |
| Anti-CD20 vs other | 1–1825 | 2020–2022 | CIN2+ (diagnosis codes) | 2,181 | suppressed | | | | V1.0 |
| Anti-CD20 vs other | 1–1825 | 2020–2022 | Cervical cancer | 2,181 | suppressed | | | | V1.0 |
| Anti-CD20 vs other | 1–1825 | 2020–2022 | Bartholin cyst or abscess | 2,181 | suppressed | | | | V1.0 |
| Anti-CD20 vs other | 1–1825 | 2020–2022 | Any cervical abnormality | 2,181 | reported | 62/2,087 | 61/2,081 | 1.01 (0.71–1.44) | V1.0 |
| Anti-CD20 vs other | 1–1825 | 2020–2022 | HPV positivity | 2,181 | reported | 27/2,130 | 34/2,137 | 0.79 (0.48–1.32) | V1.0 |
| Anti-CD20 vs other | 1–1825 | 2020–2022 | Genital herpes | 2,181 | reported | 18/2,153 | 21/2,151 | 0.85 (0.45–1.59) | V1.0 |
| Anti-CD20 vs other | 1–1825 | 2020–2022 | Cervicitis | 2,181 | reported | 17/2,158 | 18/2,159 | 0.96 (0.49–1.86) | V1.0 |
| Anti-CD20 vs other | 1–1825 | 2020–2022 | Vulvovaginitis | 2,181 | reported | 118/2,031 | 93/2,053 | 1.30 (0.99–1.70) | V1.0 |
| Anti-CD20 vs other | 1–1825 | 2020–2022 | Herpes zoster (positive control) | 2,181 | reported | 38/2,139 | 38/2,149 | 1.01 (0.64–1.58) | V1.0 |
| Anti-CD20 vs other | 1–1825 | 2020–2022 | Impacted cerumen (negative control) | 2,181 | reported | 56/2,131 | 54/2,130 | 1.04 (0.71–1.51) | V1.0 |
| Anti-CD20 vs other | 1–1825 | 2023–2025 | CIN2+ (diagnosis codes) | 1,769 | suppressed | | | | V1.0 |
| Anti-CD20 vs other | 1–1825 | 2023–2025 | Cervical cancer | 1,769 | suppressed | | | | V1.0 |
| Anti-CD20 vs other | 1–1825 | 2023–2025 | Genital herpes | 1,769 | suppressed | | | | V1.0 |
| Anti-CD20 vs other | 1–1825 | 2023–2025 | Cervicitis | 1,769 | suppressed | | | | V1.0 |

| Comparison | Window | Years | Outcome | Matched per group | Status | Events/at risk, group 1 | Events/at risk, group 2 | HR (95% CI) | Release |
|---|---|---|---|---|---|---|---|---|---|
| Anti-CD20 vs other | 1–1825 | 2023–2025 | Bartholin cyst or abscess | 1,769 | suppressed | | | | V1.0 |
| Anti-CD20 vs other | 1–1825 | 2023–2025 | Any cervical abnormality | 1,769 | reported | 24/1,686 | 20/1,677 | 1.22 (0.68–2.21) | V1.0 |
| Anti-CD20 vs other | 1–1825 | 2023–2025 | HPV positivity | 1,769 | reported | 15/1,729 | 16/1,737 | 0.97 (0.48–1.96) | V1.0 |
| Anti-CD20 vs other | 1–1825 | 2023–2025 | Vulvovaginitis | 1,769 | reported | 49/1,654 | 31/1,644 | 1.63 (1.04–2.56) | V1.0 |
| Anti-CD20 vs other | 1–1825 | 2023–2025 | Herpes zoster (positive control) | 1,769 | reported | 18/1,738 | 19/1,736 | 0.97 (0.51–1.84) | V1.0 |
| Anti-CD20 vs other | 1–1825 | 2023–2025 | Impacted cerumen (negative control) | 1,769 | reported | 20/1,713 | 19/1,706 | 1.07 (0.57–2.00) | V1.0 |
| Natalizumab vs other | 1–1825 | 2017–2019 | CIN2+ (diagnosis codes) | 440 | suppressed | | | | V1.0 |
| Natalizumab vs other | 1–1825 | 2017–2019 | HPV positivity | 440 | suppressed | | | | V1.0 |
| Natalizumab vs other | 1–1825 | 2017–2019 | Genital herpes | 440 | suppressed | | | | V1.0 |
| Natalizumab vs other | 1–1825 | 2017–2019 | Cervicitis | 440 | suppressed | | | | V1.0 |
| Natalizumab vs other | 1–1825 | 2017–2019 | Bartholin cyst or abscess | 440 | suppressed | | | | V1.0 |
| Natalizumab vs other | 1–1825 | 2017–2019 | Herpes zoster (positive control) | 440 | suppressed | | | | V1.0 |
| Natalizumab vs other | 1–1825 | 2017–2019 | Impacted cerumen (negative control) | 440 | suppressed | | | | V1.0 |
| Natalizumab vs other | 1–1825 | 2017–2019 | Cervical cancer | 440 | zero events | 0/440 | 0/440 | | V1.0 |
| Natalizumab vs other | 1–1825 | 2017–2019 | Any cervical abnormality | 440 | reported | 15/416 | 16/420 | 0.93 (0.46–1.88) | V1.0 |
| Natalizumab vs other | 1–1825 | 2017–2019 | Vulvovaginitis | 440 | reported | 29/412 | 16/411 | 1.82 (0.99–3.36) | V1.0 |
| Natalizumab vs other | 1–1825 | 2020–2022 | CIN2+ (diagnosis codes) | 389 | suppressed | | | | V1.0 |
| Natalizumab vs other | 1–1825 | 2020–2022 | Cervical cancer | 389 | suppressed | | | | V1.0 |
| Natalizumab vs other | 1–1825 | 2020–2022 | Any cervical abnormality | 389 | suppressed | | | | V1.0 |
| Natalizumab vs other | 1–1825 | 2020–2022 | HPV positivity | 389 | suppressed | | | | V1.0 |
| Natalizumab vs other | 1–1825 | 2020–2022 | Genital herpes | 389 | suppressed | | | | V1.0 |
| Natalizumab vs other | 1–1825 | 2020–2022 | Cervicitis | 389 | suppressed | | | | V1.0 |
| Natalizumab vs other | 1–1825 | 2020–2022 | Vulvovaginitis | 389 | suppressed | | | | V1.0 |
| Natalizumab vs other | 1–1825 | 2020–2022 | Bartholin cyst or abscess | 389 | suppressed | | | | V1.0 |
| Natalizumab vs other | 1–1825 | 2020–2022 | Herpes zoster (positive control) | 389 | suppressed | | | | V1.0 |
| Natalizumab vs other | 1–1825 | 2020–2022 | Impacted cerumen (negative control) | 389 | suppressed | | | | V1.0 |
| Natalizumab vs other | 1–1825 | 2023–2025 | CIN2+ (diagnosis codes) | 249 | suppressed | | | | V1.0 |
| Natalizumab vs other | 1–1825 | 2023–2025 | Any cervical abnormality | 249 | suppressed | | | | V1.0 |
| Natalizumab vs other | 1–1825 | 2023–2025 | HPV positivity | 249 | suppressed | | | | V1.0 |
| Natalizumab vs other | 1–1825 | 2023–2025 | Genital herpes | 249 | suppressed | | | | V1.0 |
| Natalizumab vs other | 1–1825 | 2023–2025 | Cervicitis | 249 | suppressed | | | | V1.0 |
| Natalizumab vs other | 1–1825 | 2023–2025 | Vulvovaginitis | 249 | suppressed | | | | V1.0 |
| Natalizumab vs other | 1–1825 | 2023–2025 | Bartholin cyst or abscess | 249 | suppressed | | | | V1.0 |
| Natalizumab vs other | 1–1825 | 2023–2025 | Herpes zoster (positive control) | 249 | suppressed | | | | V1.0 |

| Comparison | Window | Years | Outcome | Matched per group | Status | Events/at risk, group 1 | Events/at risk, group 2 | HR (95% CI) | Release |
|---|---|---|---|---|---|---|---|---|---|
| Natalizumab vs other | 1–1825 | 2023–2025 | Impacted cerumen (negative control) | 249 | suppressed | | | | V1.0 |
| Natalizumab vs other | 1–1825 | 2023–2025 | Cervical cancer | 249 | zero events | 0/249 | 0/249 | | V1.0 |
| Cladribine vs other | 1–1825 | 2017–2025, one window | CIN2+ (diagnosis codes) | 269 | suppressed | | | | exploratory (V1.0) |
| Cladribine vs other | 1–1825 | 2017–2025, one window | Cervical cancer | 269 | suppressed | | | | exploratory (V1.0) |
| Cladribine vs other | 1–1825 | 2017–2025, one window | Any cervical abnormality | 269 | suppressed | | | | exploratory (V1.0) |
| Cladribine vs other | 1–1825 | 2017–2025, one window | HPV positivity | 269 | suppressed | | | | exploratory (V1.0) |
| Cladribine vs other | 1–1825 | 2017–2025, one window | Cervicitis | 269 | suppressed | | | | exploratory (V1.0) |
| Cladribine vs other | 1–1825 | 2017–2025, one window | Vulvovaginitis | 269 | suppressed | | | | exploratory (V1.0) |
| Cladribine vs other | 1–1825 | 2017–2025, one window | Bartholin cyst or abscess | 269 | suppressed | | | | exploratory (V1.0) |
| Cladribine vs other | 1–1825 | 2017–2025, one window | Herpes zoster (positive control) | 269 | suppressed | | | | exploratory (V1.0) |
| Cladribine vs other | 1–1825 | 2017–2025, one window | Impacted cerumen (negative control) | 269 | suppressed | | | | exploratory (V1.0) |
| Cladribine vs other | 1–1825 | 2017–2025, one window | Genital herpes | 269 | zero events | 0/265 | 0/267 | | exploratory (V1.0) |
| Cladribine vs other | 1–1825 | 2020–2022 | CIN2+ (diagnosis codes) | 110 | suppressed | | | | post-freeze release 14 Oct 2026 (exploratory) |
| Cladribine vs other | 1–1825 | 2020–2022 | Any cervical abnormality | 110 | suppressed | | | | post-freeze release 14 Oct 2026 (exploratory) |
| Cladribine vs other | 1–1825 | 2020–2022 | Cervicitis | 110 | suppressed | | | | post-freeze release 14 Oct 2026 (exploratory) |
| Cladribine vs other | 1–1825 | 2020–2022 | Vulvovaginitis | 110 | suppressed | | | | post-freeze release 14 Oct 2026 (exploratory) |
| Cladribine vs other | 1–1825 | 2020–2022 | Herpes zoster (positive control) | 110 | suppressed | | | | post-freeze release 14 Oct 2026 (exploratory) |
| Cladribine vs other | 1–1825 | 2020–2022 | Impacted cerumen (negative control) | 110 | suppressed | | | | post-freeze release 14 Oct 2026 (exploratory) |
| Cladribine vs other | 1–1825 | 2020–2022 | Cervical cancer | 110 | zero events | | | | post-freeze release 14 Oct 2026 (exploratory) |
| Cladribine vs other | 1–1825 | 2020–2022 | HPV positivity | 110 | zero events | | | | post-freeze release 14 Oct 2026 (exploratory) |
| Cladribine vs other | 1–1825 | 2020–2022 | Genital herpes | 110 | zero events | | | | post-freeze release 14 Oct 2026 (exploratory) |
| Cladribine vs other | 1–1825 | 2020–2022 | Bartholin cyst or abscess | 110 | zero events | | | | post-freeze release 14 Oct 2026 (exploratory) |
| Cladribine vs other | 1–1825 | 2023–2025 | CIN2+ (diagnosis codes) | 147 | suppressed | | | | post-freeze release 14 Oct 2026 (exploratory) |
| Cladribine vs other | 1–1825 | 2023–2025 | Any cervical abnormality | 147 | suppressed | | | | post-freeze release 14 Oct 2026 (exploratory) |
| Cladribine vs other | 1–1825 | 2023–2025 | Cervical cancer | 147 | suppressed | | | | post-freeze release 14 Oct 2026 (exploratory) |
| Cladribine vs other | 1–1825 | 2023–2025 | HPV positivity | 147 | suppressed | | | | post-freeze release 14 Oct 2026 (exploratory) |
| Cladribine vs other | 1–1825 | 2023–2025 | Cervicitis | 147 | suppressed | | | | post-freeze release 14 Oct 2026 (exploratory) |

| Comparison | Window | Years | Outcome | Matched per group | Status | Events/at risk, group 1 | Events/at risk, group 2 | HR (95% CI) | Release |
|---|---|---|---|---|---|---|---|---|---|
| Cladribine vs other | 1–1825 | 2023–2025 | Vulvovaginitis | 147 | suppressed | | | | post-freeze release 14 Oct 2026 (exploratory) |
| Cladribine vs other | 1–1825 | 2023–2025 | Herpes zoster (positive control) | 147 | suppressed | | | | post-freeze release 14 Oct 2026 (exploratory) |
| Cladribine vs other | 1–1825 | 2023–2025 | Impacted cerumen (negative control) | 147 | suppressed | | | | post-freeze release 14 Oct 2026 (exploratory) |
| Cladribine vs other | 1–1825 | 2023–2025 | Genital herpes | 147 | zero events | 0/146 | 0/145 | | post-freeze release 14 Oct 2026 (exploratory) |
| Cladribine vs other | 1–1825 | 2023–2025 | Bartholin cyst or abscess | 147 | zero events | 0/147 | 0/147 | | post-freeze release 14 Oct 2026 (exploratory) |
| DMT initiation vs none, days 181–730 | 181–730 | 2017–2019 | CIN2+ (diagnosis codes) | 1,777 | suppressed | | | | V1.0 |
| DMT initiation vs none, days 181–730 | 181–730 | 2017–2019 | CIN2+ or high-grade cytology | 1,777 | suppressed | | | | V1.0 |
| DMT initiation vs none, days 181–730 | 181–730 | 2017–2019 | Cervical cancer | 1,777 | suppressed | | | | V1.0 |
| DMT initiation vs none, days 181–730 | 181–730 | 2017–2019 | Any cervical abnormality | 1,777 | reported | 28/1,768 | 17/1,767 | 1.58 (0.87–2.89) | V1.0 |
| DMT initiation vs none, days 181–730 | 181–730 | 2020–2022 | CIN2+ (diagnosis codes) | 2,181 | suppressed | | | | V1.0 |
| DMT initiation vs none, days 181–730 | 181–730 | 2020–2022 | CIN2+ or high-grade cytology | 2,181 | suppressed | | | | V1.0 |
| DMT initiation vs none, days 181–730 | 181–730 | 2020–2022 | Cervical cancer | 2,181 | suppressed | | | | V1.0 |
| DMT initiation vs none, days 181–730 | 181–730 | 2020–2022 | Any cervical abnormality | 2,181 | reported | 28/2,172 | 19/2,170 | 1.38 (0.77–2.48) | V1.0 |
| DMT initiation vs none, days 181–730 | 181–730 | 2023–2025 | CIN2+ (diagnosis codes) | 2,048 | suppressed | | | | V1.0 |
| DMT initiation vs none, days 181–730 | 181–730 | 2023–2025 | CIN2+ or high-grade cytology | 2,048 | suppressed | | | | V1.0 |
| DMT initiation vs none, days 181–730 | 181–730 | 2023–2025 | Cervical cancer | 2,048 | zero events | 0/2,047 | 0/2,047 | | V1.0 |
| DMT initiation vs none, days 181–730 | 181–730 | 2023–2025 | Any cervical abnormality | 2,048 | reported | 19/2,038 | 17/2,042 | 0.92 (0.48–1.77) | V1.0 |
| DMT initiation vs none, days 1–180 | 1–180 | 2017–2019 | Cervical screening | 1,766 | reported | 60/1,766 | 49/1,766 | 1.21 (0.83–1.76) | V1.0 |
| DMT initiation vs none, days 1–180 | 1–180 | 2017–2019 | Gynecological examination | 1,766 | reported | 68/1,766 | 57/1,766 | 1.17 (0.82–1.67) | V1.0 |
| DMT initiation vs none, days 1–180 | 1–180 | 2017–2019 | Colposcopy or cervical procedure | 1,766 | suppressed | | | | V1.0 |
| DMT initiation vs none, days 1–180 | 1–180 | 2017–2019 | Pregnancy | 1,766 | reported | 16/1,766 | 32/1,766 | 0.49 (0.27–0.89) | V1.0 |
| DMT initiation vs none, days 1–180 | 1–180 | 2017–2019 | Preventive or wellness visit | 1,766 | reported | 167/1,766 | 132/1,766 | 1.26 (1.00–1.58) | V1.0 |
| DMT initiation vs none, days 1–180 | 1–180 | 2020–2022 | Cervical screening | 2,181 | reported | 109/2,181 | 89/2,181 | 1.19 (0.90–1.57) | V1.0 |
| DMT initiation vs none, days 1–180 | 1–180 | 2020–2022 | Gynecological examination | 2,181 | reported | 82/2,181 | 79/2,181 | 1.00 (0.73–1.36) | V1.0 |
| DMT initiation vs none, days 1–180 | 1–180 | 2020–2022 | Colposcopy or cervical procedure | 2,181 | suppressed | | | | V1.0 |
| DMT initiation vs none, days 1–180 | 1–180 | 2020–2022 | Pregnancy | 2,181 | reported | 29/2,181 | 51/2,181 | 0.55 (0.35–0.87) | V1.0 |
| DMT initiation vs none, days 1–180 | 1–180 | 2020–2022 | Preventive or wellness visit | 2,181 | reported | 272/2,181 | 224/2,181 | 1.19 (0.99–1.42) | V1.0 |

| Comparison | Window | Years | Outcome | Matched per group | Status | Events/at risk, group 1 | Events/at risk, group 2 | HR (95% CI) | Release |
| --- | --- | --- | --- | --- | --- | --- | --- | --- | --- |
| DMT initiation vs none, days 1–180 | 1–180 | 2023–2025 | Cervical screening | 2,048 | reported | 104/2,048 | 79/2,048 | 1.23 (0.92–1.64) | V1.0 |
| DMT initiation vs none, days 1–180 | 1–180 | 2023–2025 | Gynecological examination | 2,048 | reported | 84/2,048 | 70/2,048 | 1.11 (0.81–1.53) | V1.0 |
| DMT initiation vs none, days 1–180 | 1–180 | 2023–2025 | Colposcopy or cervical procedure | 2,048 | suppressed | | | | V1.0 |
| DMT initiation vs none, days 1–180 | 1–180 | 2023–2025 | Pregnancy | 2,048 | reported | 24/2,048 | 62/2,048 | 0.36 (0.22–0.58) | V1.0 |
| DMT initiation vs none, days 1–180 | 1–180 | 2023–2025 | Preventive or wellness visit | 2,048 | reported | 273/2,048 | 252/2,048 | 1.00 (0.84–1.19) | V1.0 |

Status "suppressed": a group had 10 or fewer events and TriNetX suppressed the estimate. The cladribine runs for 2020–2022 and 2023–2025 were released after other results had been seen. Release: V1.0, protocol frozen on 13 October 2026; post-freeze, released on 14 October 2026. Women with a record of the outcome before the outcome window were removed after matching for gynecologic outcomes, herpes zoster and, in Part B, impacted cerumen, so fewer women than matched can be at risk; all matched women stayed in the analyses of the other outcomes. The proportionality test gave $P<0.05$ for 14 of 129 Part B and 5 of 56 Part C estimates, among them vulvovaginitis in 2020–2022 for anti-CD20 vs other ($P=0.009$), higher-efficacy vs other ($P=0.021$) and high vs moderate ($P=0.008$). For any cervical abnormality in the primary analysis, P was 0.14, 0.59 and 0.31 by era. CIN2+, cervical intraepithelial neoplasia grade 2 or higher; CI, confidence interval; DMT, disease-modifying therapy; HPV, human papillomavirus; HR, hazard ratio.

#### Supplementary Table S8. Post hoc secondary analyses (exploratory)

| Comparison | Window | Years | Outcome | Matched per group | Status | Events/at risk, group 1 | Events/at risk, group 2 | HR (95% CI) | Release; P for pooled rows |
| --- | --- | --- | --- | --- | --- | --- | --- | --- | --- |
| Higher-efficacy (pooled) vs other | 1–1825 | 2017–2019 | Vulvovaginitis, broad definition | 1,767 | reported | 113/1,637 | 82/1,614 | 1.37 (1.03–1.82) | post hoc run, 25 Nov 2026 |
| Higher-efficacy (pooled) vs other | 1–1825 | 2020–2022 | Vulvovaginitis, broad definition | 2,584 | reported | 183/2,354 | 148/2,376 | 1.27 (1.02–1.57) | post hoc run, 25 Nov 2026 |
| Higher-efficacy (pooled) vs other | 1–1825 | 2023–2025 | Vulvovaginitis, broad definition | 1,944 | reported | 61/1,771 | 55/1,758 | 1.12 (0.78–1.62) | post hoc run, 25 Nov 2026 |
| Anti-CD20 vs other | 1–1825 | 2017–2019 | Vulvovaginitis, broad definition | 1,289 | reported | 77/1,198 | 57/1,182 | 1.33 (0.94–1.87) | post hoc run, 25 Nov 2026 |
| Anti-CD20 vs other | 1–1825 | 2020–2022 | Vulvovaginitis, broad definition | 2,218 | reported | 149/2,025 | 120/2,032 | 1.26 (0.99–1.61) | post hoc run, 25 Nov 2026 |
| Anti-CD20 vs other | 1–1825 | 2023–2025 | Vulvovaginitis, broad definition | 1,912 | reported | 63/1,758 | 50/1,728 | 1.28 (0.88–1.86) | post hoc run, 25 Nov 2026 |
| Ocrelizumab vs ofatumumab | 1–1825 | 2020–2022 | Vulvovaginitis | 428 | reported | 16/398 | 22/394 | 0.66 (0.34–1.25) | post hoc run, 25 Nov 2026 |
| Ocrelizumab vs ofatumumab | 1–1825 | 2020–2022 | Impacted cerumen (negative control) | 428 | suppressed | | | | post hoc run, 25 Nov 2026 |
| Ocrelizumab vs ofatumumab | 1–1825 | 2020–2022 | Vulvovaginitis, broad definition | 428 | reported | 25/385 | 24/388 | 0.98 (0.56–1.72) | post hoc run, 25 Nov 2026 |
| Ocrelizumab vs ofatumumab | 1–1825 | 2023–2025 | Vulvovaginitis | 1,356 | reported | 47/1,250 | 32/1,266 | 1.36 (0.86–2.13) | post hoc run, 25 Nov 2026 |
| Ocrelizumab vs ofatumumab | 1–1825 | 2023–2025 | Impacted cerumen (negative control) | 1,356 | suppressed | | | | post hoc run, 25 Nov 2026 |
| Ocrelizumab vs ofatumumab | 1–1825 | 2023–2025 | Vulvovaginitis, broad definition | 1,356 | reported | 58/1,222 | 40/1,236 | 1.33 (0.89–2.00) | post hoc run, 25 Nov 2026 |
| DMT initiation vs none, second MS code within 180 days | 181–1825 | 2017–2019 | CIN2+ (diagnosis codes) | 1,474 | suppressed | | | | post hoc run, 25 Nov 2026 |

| Comparison | Window | Years | Outcome | Matched per group | Status | Events/at risk, group 1 | Events/at risk, group 2 | HR (95% CI) | Release; P for pooled rows |
| --- | --- | --- | --- | --- | --- | --- | --- | --- | --- |
| DMT initiation vs none, second MS code within 180 days | 181–1825 | 2017–2019 | CIN2+ or high-grade cytology | 1,474 | suppressed | | | | post hoc run, 25 Nov 2026 |
| DMT initiation vs none, second MS code within 180 days | 181–1825 | 2017–2019 | Cervical cancer | 1,474 | suppressed | | | | post hoc run, 25 Nov 2026 |
| DMT initiation vs none, second MS code within 180 days | 181–1825 | 2017–2019 | Any cervical abnormality | 1,474 | reported | 57/1,465 | 51/1,461 | 1.06 (0.73–1.55) | post hoc run, 25 Nov 2026 |
| DMT initiation vs none, second MS code within 180 days | 181–1825 | 2020–2022 | CIN2+ (diagnosis codes) | 1,813 | suppressed | | | | post hoc run, 25 Nov 2026 |
| DMT initiation vs none, second MS code within 180 days | 181–1825 | 2020–2022 | CIN2+ or high-grade cytology | 1,813 | suppressed | | | | post hoc run, 25 Nov 2026 |
| DMT initiation vs none, second MS code within 180 days | 181–1825 | 2020–2022 | Cervical cancer | 1,813 | suppressed | | | | post hoc run, 25 Nov 2026 |
| DMT initiation vs none, second MS code within 180 days | 181–1825 | 2020–2022 | Any cervical abnormality | 1,813 | reported | 50/1,807 | 48/1,800 | 0.99 (0.66–1.47) | post hoc run, 25 Nov 2026 |
| DMT initiation vs none, second MS code within 180 days | 181–1825 | 2023–2025 | CIN2+ (diagnosis codes) | 1,795 | suppressed | | | | post hoc run, 25 Nov 2026 |
| DMT initiation vs none, second MS code within 180 days | 181–1825 | 2023–2025 | CIN2+ or high-grade cytology | 1,795 | suppressed | | | | post hoc run, 25 Nov 2026 |
| DMT initiation vs none, second MS code within 180 days | 181–1825 | 2023–2025 | Cervical cancer | 1,795 | suppressed | | | | post hoc run, 25 Nov 2026 |
| DMT initiation vs none, second MS code within 180 days | 181–1825 | 2023–2025 | Any cervical abnormality | 1,795 | reported | 23/1,788 | 16/1,784 | 1.20 (0.63–2.27) | post hoc run, 25 Nov 2026 |
| DMT initiation vs none | 181–1825 | 2017–2019 | Later DMT initiation | 1,758 | reported | 1,398/1,758 | 300/1,758 | | post hoc run, 25 Nov 2026 |
| DMT initiation vs none | 181–1825 | 2020–2022 | Later DMT initiation | 2,183 | reported | 1,678/2,183 | 352/2,183 | | post hoc run, 25 Nov 2026 |
| DMT initiation vs none | 181–1825 | 2023–2025 | Later DMT initiation | 2,043 | reported | 1,513/2,043 | 205/2,043 | | post hoc run, 25 Nov 2026 |
| **Pooled over eras** | | | | | | | | | |
| Anti-CD20 vs other | 1–1825 | 2017–2025 | Vulvovaginitis, broad definition | | pooled; $I^2$=0% | 289/4,981 | 227/4,942 | 1.28 (1.08–1.53) | P=0.005 |
| Higher-efficacy (pooled) vs other | 1–1825 | 2017–2025 | Vulvovaginitis, broad definition | | pooled; $I^2$=0% | 357/5,762 | 285/5,748 | 1.27 (1.09–1.48) | P=0.003 |
| Ocrelizumab vs ofatumumab | 1–1825 | 2020–2025 | Vulvovaginitis | | pooled; $I^2$=69% | 63/1,648 | 54/1,660 | 1.07 (0.74–1.55) | P=0.724 |
| Ocrelizumab vs ofatumumab | 1–1825 | 2020–2025 | Vulvovaginitis, broad definition | | pooled; $I^2$=0% | 83/1,607 | 64/1,624 | 1.20 (0.87–1.67) | P=0.271 |
| DMT initiation vs none, second MS code within 180 days | 181–1825 | 2017–2025 | Any cervical abnormality | | pooled; $I^2$=0% | 130/5,060 | 115/5,045 | 1.05 (0.82–1.35) | P=0.698 |

Group 1 is the first-named group. Each analysis was a separate TriNetX run with its own propensity score matching (61 characteristics in the Part B design, 79 in the Part C design), so matched numbers differ from Tables 1–3 of the main article. Women with the outcome before the outcome window were removed from that outcome's analysis after matching. Pooled estimates are fixed-effect inverse-variance summaries of the era-specific log HRs. Status "suppressed": a group had 10 or fewer events. Later DMT initiation: any study DMT recorded from day 181 to day 1825, without exclusion of earlier DMT records; in the DMT group this records continued treatment, so no HR is given. Kaplan–Meier cumulative incidence of later initiation in the comparison group by day 1825: 19.0% (2017–2019), 19.7% (2020–2022) and 24.0% (2023–2025). Ocrelizumab vs ofatumumab was restricted to 2020–2025 because ofatumumab was approved for MS in August 2020. SMDs above 0.10 after matching (characteristics with more than 10 women per group): BMI 0.121 (higher-efficacy, 2017–2019), 0.132 (anti-CD20, 2017–2019) and 0.116 (later initiation, 2023–2025). The proportionality test was P=0.004 for anti-CD20 vs other in 2020–2022 (broad vulvovaginitis) and P≥0.02 elsewhere for the reported HRs except later initiation. G35 check (query on 25 Nov 2026): selecting G35 retrieved 85,925 patients with an MS record since 1 October 2025, G35.A alone 34,969, and G35 without a subcode 1,509; the TriNetX code hierarchy places G35.A–G35.D under G35, so the G35 criteria of all parts include the October 2025 subcodes. All runs: US Collaborative Network, data refresh 25 Nov 2026, 77–78 of 79 HCOs. BMI, body mass index; CI, confidence interval; CIN2+, cervical intraepithelial neoplasia grade 2 or higher; DMT, disease-modifying therapy; HCO, healthcare organization; HR, hazard ratio; MS, multiple sclerosis; SMD, standardized mean difference.

Second MS code. A second G35 code within days 1–180 was recorded in 5,402 of 6,072 women starting a DMT (89.0%) and in 13,756 of 27,922 women not starting one (49.3%), counted before matching. Numerators come from the analyses of 25 November 2026 and denominators from the primary analyses, so the shares are approximate.

Correction for later DMT initiation. In the Part C comparison group, the Kaplan–Meier cumulative incidence of a first study DMT was 6% by day 365, 11–12% by day 730 and 19–24% by day 1825; ignoring censoring, 13–16% of follow-up time fell after a DMT start. In the DMT group, 4,589 of 5,984 women (76.7%) had a study DMT recorded after day 180. Assuming a constant hazard ratio $\theta$ for treated versus untreated time, the observed hazard ratio is approximately $[\theta(1 - d) + d] / [(1 - c) + c\theta]$, where $c$ is the treated share of comparison-group time and $d$ the untreated share of DMT-group time. Because only 76.7% of the DMT group had a study DMT recorded after day 180, $d$ may exceed 0.20. For $c$ = 0.05–0.15 and $d$ = 0–0.30, the primary estimate of 1.18 (95% CI, 0.93–1.51) corresponds to $\theta$ = 1.19–1.34, with lower limits of 0.88–0.93 and upper limits of 1.55–2.08. The analysis to day 730, in which fewer comparison-group women had started a DMT, gave 1.29 (0.90–1.83; Table 3 of the main article).

Timing after infusions. From the daily Kaplan–Meier exports, we estimated the share of the cumulative incidence of vulvovaginitis that fell in days 1–44 after index and in the 30 days after each 180-day interval, windows that cover 19% of follow-up days. The share was 11–14% in the ocrelizumab groups, 13–20% in the anti-CD20 groups and 11–25% in the comparator groups, so events did not cluster after expected infusions. The index is the first DMT record, actual infusion intervals vary, and the ocrelizumab groups had 16–58 events per era.

#### Supplementary Table S9a. Planned Part C sensitivity analyses

| Analysis | Change from the main analysis | Matched per group, all years | Years pooled | Events/at risk, DMT | Events/at risk, no DMT | Pooled HR (95% CI) | P | $I^2$ |
| --- | --- | --- | --- | --- | --- | --- | --- | --- |
| Main analysis (October 2026, for reference) | — | 6,005 | 2017–2025 | 153/5,978 | 116/5,974 | 1.18 (0.93–1.51) | 0.17 | 0% |
| Main analysis, repeated on 24 December 2026 | Unchanged copy, run with the sensitivity analyses | 6,001 | 2017–2025 | 156/5,976 | 134/5,970 | 1.06 (0.84–1.34) | 0.62 | 0% |
| No prior-encounter requirement | Encounters 365–1,095 and 1–364 days before index no longer required | 19,808 | 2017–2025 | 331/19,742 | 252/19,741 | 1.10 (0.94–1.30) | 0.24 | 0% |
| Preventive care before index | Both groups restricted to women with a preventive visit or influenza vaccination code in the year before index | 1,625 | 2017–2022 | 45/1,047 | 41/1,043 | 1.06 (0.69–1.62) | 0.79 | 0% |
| Cervical screening before index | Both groups restricted to women with a cervical screening code in the 3 years before index | 760 | 2020–2022 | 13/277 | 14/275 | 0.89 (0.42–1.89) | 0.76 | — |
| 90-day classification period | DMT start within 90 days of index; follow-up days 91–1825 | 4,851 | 2017–2025 | 134/4,843 | 106/4,841 | 1.17 (0.90–1.51) | 0.23 | 15% |
| Extended healthcare-use adjustment | 27 further preventive-care markers (Supplementary Table S1) added to the propensity model | 6,027 | 2017–2025 | 158/6,000 | 128/6,006 | 1.13 (0.90–1.43) | 0.30 | 0% |
| Moderate- or high-category DMT vs no DMT | DMT group limited to women starting only moderate- or high-category drugs within 180 days | 4,360 | 2017–2025 | 115/4,339 | 101/4,338 | 1.03 (0.79–1.35) | 0.81 | 0% |
| Low-category DMT vs no DMT | DMT group limited to women starting only low-category drugs within 180 days | 1,596 | 2017–2022 | 39/1,332 | 31/1,330 | 1.17 (0.73–1.89) | 0.50 | 0% |

### Supplementary Table S9b. Planned Part C sensitivity analyses by calendar era

| Analysis | Years | Women before matching, DMT / no DMT | Matched per group | Events/at risk, DMT | Events/at risk, no DMT | HR (95% CI) | HR (95% CI), run of 23 December | Largest SMD after matching |
| --- | --- | --- | --- | --- | --- | --- | --- | --- |
| Main analysis, repeated | 2017–2019 | 1,728 / 8,994 | 1,706 | 55/1,700 | 49/1,701 | 1.07 (0.73–1.57) | — | 0.109 (BMI) |
| Main analysis, repeated | 2020–2022 | 2,226 / 10,868 | 2,193 | 71/2,183 | 62/2,179 | 1.05 (0.75–1.47) | — | 0.091 (inpatient encounter) |
| Main analysis, repeated | 2023–2025 | 2,112 / 10,198 | 2,102 | 30/2,093 | 23/2,090 | 1.08 (0.63–1.86) | — | 0.161 (BMI) |
| No prior-encounter requirement | 2017–2019 | 7,389 / 27,742 | 7,353 | 148/7,332 | 117/7,331 | 1.12 (0.88–1.43) | 1.00 (0.78–1.29) | 0.105 (BMI) |
| No prior-encounter requirement | 2020–2022 | 6,733 / 27,455 | 6,667 | 132/6,641 | 91/6,637 | 1.20 (0.92–1.57) | 0.94 (0.72–1.23) | 0.075 (inpatient encounter) |
| No prior-encounter requirement | 2023–2025 | 5,803 / 25,151 | 5,788 | 51/5,769 | 44/5,773 | 0.87 (0.58–1.30) | 1.04 (0.67–1.60) | 0.107 (BMI) |
| Preventive care before index | 2017–2019 | 442 / 1,968 | 425 | 17/423 | 17/420 | 0.97 (0.50–1.91) | 0.93 (0.47–1.84) | 0.094 (BMI) |
| Preventive care before index | 2020–2022 | 660 / 2,549 | 628 | 28/624 | 24/623 | 1.12 (0.65–1.93) | 1.73 (0.93–3.19) | 0.083 (ethnicity not recorded) |
| Preventive care before index | 2023–2025 | 598 / 2,257 | 572 | suppressed | suppressed | not estimable | — | 0.102 (BMI) |
| Cervical screening before index | 2017–2019 | 191 / 773 | 178 | suppressed | suppressed | not estimable | not estimable | 0.159 (inpatient encounter) |
| Cervical screening before index | 2020–2022 | 320 / 1,224 | 279 | 13/277 | 14/275 | 0.89 (0.42–1.89) | not estimable | 0.117 (contraceptive management) |
| Cervical screening before index | 2023–2025 | 331 / 1,276 | 303 | suppressed | suppressed | not estimable | not estimable | 0.087 (cervical screening) |
| 90-day classification period | 2017–2019 | 1,456 / 9,909 | 1,439 | 44/1,436 | 46/1,438 | 0.91 (0.60–1.38) | 0.78 (0.50–1.22) | 0.094 (inpatient encounter) |
| 90-day classification period | 2020–2022 | 1,746 / 11,938 | 1,733 | 56/1,730 | 40/1,730 | 1.30 (0.87–1.95) | 1.05 (0.70–1.56) | 0.082 (medical examination) |
| 90-day classification period | 2023–2025 | 1,686 / 10,990 | 1,679 | 34/1,677 | 20/1,673 | 1.49 (0.86–2.58) | 1.36 (0.77–2.42) | 0.135 (BMI) |
| Extended healthcare-use adjustment | 2017–2019 | 1,852 / 9,513 | 1,827 | 62/1,819 | 54/1,821 | 1.08 (0.75–1.56) | 1.03 (0.70–1.53) | 0.101 (inpatient encounter) |
| Extended healthcare-use adjustment | 2020–2022 | 2,186 / 11,105 | 2,149 | 69/2,140 | 54/2,140 | 1.18 (0.82–1.68) | 1.19 (0.81–1.74) | 0.077 (emergency visit) |
| Extended healthcare-use adjustment | 2023–2025 | 2,067 / 10,122 | 2,051 | 27/2,041 | 20/2,045 | 1.14 (0.64–2.03) | 1.16 (0.66–2.05) | 0.173 (BMI) |
| Moderate- or high-category DMT vs no DMT | 2017–2019 | 977 / 9,513 | 967 | 40/961 | 36/964 | 1.05 (0.67–1.65) | 1.24 (0.71–2.16) | 0.099 (screening mammogram) |
| Moderate- or high-category DMT vs no DMT | 2020–2022 | 1,598 / 11,423 | 1,587 | 48/1,580 | 47/1,574 | 0.94 (0.63–1.40) | 1.01 (0.65–1.57) | 0.080 (BMI) |
| Moderate- or high-category DMT vs no DMT | 2023–2025 | 1,816 / 10,543 | 1,806 | 27/1,798 | 18/1,800 | 1.25 (0.69–2.27) | 1.51 (0.79–2.91) | 0.151 (BMI) |
| Low-category DMT vs no DMT | 2017–2019 | 796 / 9,328 | 787 | 21/785 | 19/785 | 1.06 (0.57–1.97) | 1.01 (0.53–1.93) | 0.104 (inpatient encounter) |
| Low-category DMT vs no DMT | 2020–2022 | 554 / 10,667 | 549 | 18/547 | 12/545 | 1.35 (0.65–2.81) | 1.35 (0.62–2.90) | 0.183 (BMI) |
| Low-category DMT vs no DMT | 2023–2025 | 262 / 10,543 | 260 | suppressed | suppressed | not estimable | not estimable | 0.129 (screening mammogram) |

Outcome in both tables and in Supplementary Figure S1: any cervical abnormality, days 181–1825 after index unless stated otherwise. These analyses were planned in protocol V0.4 (4 October 2026) and run on 23 and 24 December 2026, after the results of Parts A, B and C and of the post hoc analyses were known. The main analysis is the primary analysis of Part C (Supplementary Table S4). Outcome codes and matching method were those of the main analysis. The propensity model had 79 characteristics (80 rows in Supplementary Table S3a, because BMI is reported twice), and

106 in the extended adjustment. Pooled estimates are fixed-effect inverse-variance summaries of the era-specific log HRs. Suppressed: a group had 10 or fewer events; such eras were not pooled.

Runs. The runs reached 76–77 of 79 HCOs in the US Collaborative Network. TriNetX reported incomplete results for every run except the 2023–2025 analysis of women with preventive care before index. On 24 December, the 20 incomplete analyses were repeated once, together with a copy of the main analysis. By a rule set before the repeat, the tables show the run with more women before matching, whatever its result: the run of 24 December for these 20 analyses and the complete run of 23 December for the remaining one. The number of women not reached cannot be given, because cohort sizes differed between runs on the same day. The run of October 2026 remains the main analysis.

Differences between runs. The pooled HRs of 23 December were 0.98 (0.83–1.16) without the prior-encounter requirement, 1.31 (0.83–2.06) for preventive care before index, 1.00 (0.77–1.30) for the 90-day classification period, 1.12 (0.87–1.43) with the extended adjustment, 1.17 (0.87–1.59) for moderate- or high-category DMT and 1.14 (0.70–1.87) for low-category DMT; no era was estimable for cervical screening before index. Four analyses had already been repeated on 23 December, and Supplementary Table S9b gives the later run of that day. Without the prior-encounter requirement, the three successive HRs for 2023–2025 were 1.30 (0.78–2.15), 1.04 (0.67–1.60) and 0.87 (0.58–1.30). For cervical screening before index in 2017–2019, the first run gave 11 and 18 events (HR 0.60; 0.28–1.26), and both later runs were suppressed.

Other outcomes. Without the prior-encounter requirement, the pooled HR for 2017–2022 was 1.16 (0.76–1.79) for CIN2+ (diagnosis codes; 49 vs 36 events) and 1.21 (0.80–1.82) for CIN2+ or high-grade cytology (55 vs 39 events). These outcomes were suppressed or had no events in all other analyses and years, as was cervical cancer throughout.

Interpretation. In the 90-day analysis, women who started a DMT on days 91–180 belong to the comparison group. The two DMT class analyses share the comparison group and are not independent. SMDs are given for characteristics with more than 10 women per group. BMI, body mass index; CI, confidence interval; CIN2+, cervical intraepithelial neoplasia grade 2 or higher; DMT, disease-modifying therapy; HCO, healthcare organization; HR, hazard ratio; SMD, standardized mean difference.

### Supplementary Figure S1. Any cervical abnormality in the main analysis and the planned Part C sensitivity analyses

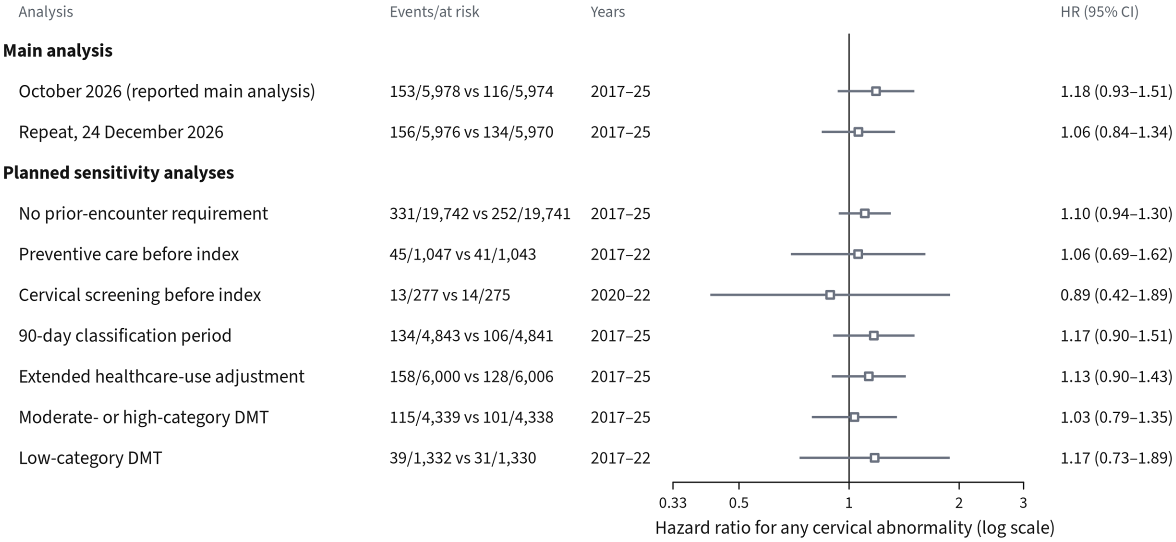



| Analysis | Events/at risk | Years | HR (95% CI) |
| --- | --- | --- | --- |
| **Main analysis** | | | |
| October 2026 (reported main analysis) | 153/5,978 vs 116/5,974 | 2017–25 | 1.18 (0.93–1.51) |
| Repeat, 24 December 2026 | 156/5,976 vs 134/5,970 | 2017–25 | 1.06 (0.84–1.34) |
| **Planned sensitivity analyses** | | | |
| No prior-encounter requirement | 331/19,742 vs 252/19,741 | 2017–25 | 1.10 (0.94–1.30) |
| Preventive care before index | 45/1,047 vs 41/1,043 | 2017–22 | 1.06 (0.69–1.62) |
| Cervical screening before index | 13/277 vs 14/275 | 2020–22 | 0.89 (0.42–1.89) |
| 90-day classification period | 134/4,843 vs 106/4,841 | 2017–25 | 1.17 (0.90–1.51) |
| Extended healthcare-use adjustment | 158/6,000 vs 128/6,006 | 2017–25 | 1.13 (0.90–1.43) |
| Moderate- or high-category DMT | 115/4,339 vs 101/4,338 | 2017–25 | 1.03 (0.79–1.35) |
| Low-category DMT | 39/1,332 vs 31/1,330 | 2017–22 | 1.17 (0.73–1.89) |

Squares and lines show pooled hazard ratios with 95% confidence intervals for women starting a DMT within 180 days (90 days in the 90-day analysis) versus not starting. Open squares: the interval includes 1. Events/at risk are given as DMT vs no DMT and are summed over the years shown. The main analysis is the primary analysis of Part C. Analyses are defined in Supplementary Table S9a; analyses in the same women are not independent. CI, confidence interval; DMT, disease-modifying therapy; HR, hazard ratio.
