## Supplementary material for "Disease-modifying therapy and gynecologic outcomes in women with multiple sclerosis: A reproduction and target trial emulation in TriNetX": Reporting checklists

**Reporting checklists: STROBE with RECORD and RECORD-PE, and TARGET**

Item wording is abbreviated; see von Elm et al., PLoS Med 2007;4:e296 (STROBE), Benchimol et al., PLoS Med 2015;12:e1001885 (RECORD), Langan et al., BMJ 2018;363:k3532 (RECORD-PE) and Cashin et al., JAMA 2025;334:1084–1093 (TARGET) for the full statements. Locations refer to the section headings of the manuscript and to the supplementary material (Tables S1 to S9, Figure S1). Completed for the manuscript of 24 December 2026. "Partly" means that some but not all elements of the item are reported where the item asks for them; "Not reported" means that none are. BMI, body mass index; CI, confidence interval; DMT, disease-modifying therapy; MS, multiple sclerosis; SMD, absolute standardized mean difference.

### 1. STROBE with the RECORD and RECORD-PE extensions

| **Item** | **Topic** | **Recommendation (abbreviated)** | **Where reported** | **Status** |
| --- | --- | --- | --- | --- |
| STROBE 1a | Title and abstract | Common design term in the title or abstract | Title ("reproduction and target trial emulation"); Abstract, Methods | Reported |
| STROBE 1b |  | Informative, balanced summary in the abstract | Abstract | Reported |
| RECORD 1.1 |  | Type of data and database named in title or abstract | Title and Abstract, Background (TriNetX). The type of data (electronic health records) is named only in Methods, Data source and study oversight. | **Partly** |
| RECORD 1.2 |  | Region and time frame in title or abstract, if applicable | Not in the title or abstract. Networks and index years are given in Methods and in Figure 1. | **Not reported** |
| RECORD 1.3 |  | Linkage stated in title or abstract | No databases were linked | Not applicable |
| STROBE 2 | Background and rationale | Scientific background and rationale | Introduction, paragraphs 1 and 2 | Reported |
| STROBE 3 | Objectives | Objectives and prespecified hypotheses | Introduction, paragraph 3 (three parts, hypothesis, primary and exploratory analyses) | Reported |
| STROBE 4 | Study design | Key elements of the design early in the paper | Introduction, paragraph 3; Methods, Parts A to C | Reported |
| RECORD-PE 4.a |  | Specific pharmacoepidemiological design and its features; any use of several designs | Methods, Part A (ever vs never, then revised design), Part B (new users, active comparator), Part C (target trial emulation with landmark); Table S2 | Reported |
| RECORD-PE 4.b |  | Consider a diagram of exposure, washout, lag, follow-up and covariate windows | Figure 1 shows index, landmark and follow-up and, for Part C, the exclusion of earlier DMTs. The covariate window is given in the text only. | **Partly** |
| STROBE 5 | Setting | Setting, locations and dates of recruitment, exposure, follow-up and data collection | Methods, Data source and study oversight (networks, organizations, run dates); Eligibility in Parts B and C (index dates); Parts A to C (follow-up windows). The care setting is not described. | **Partly** |
| STROBE 6a | Participants | Eligibility, sources and methods of selection; methods of follow-up | Methods, Part A; Eligibility in Parts B and C; Part B; Part C | Reported |
| STROBE 6b |  | Matching criteria and numbers of exposed and unexposed | Methods, Covariates and matching; Results, Parts A to C; Figure 1; Tables 2 and S3 | Reported |
| RECORD 6.1 |  | Codes and algorithms used to select the population | Table S1; complete cohort definitions in the Zenodo deposit | Reported |
| RECORD 6.2 |  | Validation of these codes, or methods and results of a validation done for the study | No validation studies are cited and no validation was done. Misclassification is discussed in Strengths and limitations (outcomes without histology; rule-out diagnoses among first MS records); a second MS code was required in a post hoc analysis (Table 3). | **Not reported** |
| RECORD 6.3 |  | Flow diagram of any linkage | No databases were linked | Not applicable |
| RECORD-PE 6.1.a |  | Entry criteria and their order; whether only users with an indication were included; whether patients could enter more than once | Methods, Eligibility in Parts B and C (MS diagnosis required, alternative indications excluded, first DMT or first MS record as index); order of the criteria in the cohort definitions in Zenodo | Reported |
| STROBE 7 | Variables | Outcomes, exposures, predictors, confounders and effect modifiers defined | Methods, Part B; Part C; Covariates and matching; Outcomes; Table S1 | Reported |
| RECORD 7.1 |  | Complete list of codes for exposures, outcomes, confounders and effect modifiers | Tables S1 and S3; matching characteristics and outcome definitions in Zenodo | Reported |
| RECORD-PE 7.1.a |  | How the drug exposure definition was developed | Methods, Part A (34 published codes) and Part B (categories of Balshi et al.; efficacy-based groups); Table S1 | Reported |
| RECORD-PE 7.1.b |  | Data sources of drug exposure | Methods, Data source and study oversight (health records); Table S1 (medication and administration codes). Whether a record is an order, a dispensing or an administration is not described. | **Partly** |
| RECORD-PE 7.1.c |  | Exposure time windows, their rationale, and left truncation or censoring | Methods, Eligibility in Parts B and C (exclusion of earlier study DMTs; earlier network contact) and Part C (days 0 to 180, landmark at day 181, with rationale) | Reported |
| RECORD-PE 7.1.d |  | How events are attributed to current, prior, ever or cumulative exposure | Methods, Part B (first DMT, later switches not considered) and Part C (initial strategy; later initiators stay in their group) | Reported |
| RECORD-PE 7.1.e |  | Dose and time on therapy in dose-response analyses | No dose or duration analysis | Not applicable |
| RECORD-PE 7.1.f |  | Comparator groups outlined and justified | Methods, Parts B and C | Reported |
| RECORD-PE 7.1.g |  | Handling of patients with more than one relevant drug | Methods, Part B (women starting drugs from both compared groups on the same day were excluded; switches not considered) | Reported |
| STROBE 8 | Data sources and measurement | Sources of data and methods of assessment for each variable | Methods, Data source and study oversight; Covariates and matching; Outcomes; Table S1 | Reported |
| RECORD-PE 8.a |  | Health care system, how drug records are generated, and the care setting of prescribing | Methods, Data source and study oversight (federated network; US and global organizations). Care setting and generation of drug records are not described. | **Partly** |
| STROBE 9 | Bias | Efforts to address potential sources of bias | Methods, Part C (landmark), Covariates and matching, Outcomes (control outcomes; care and detection outcomes) | Reported |
| STROBE 10 | Study size | How the study size was arrived at | Methods, Part B (at least 200 women per cohort) and Outcomes (rule of 96 events; 191 events for a hazard ratio of 1.5) | Reported |
| STROBE 11 | Quantitative variables | Handling of quantitative variables | Tables 2 and S3 (age and BMI as means). Their form in the propensity model is not described. | **Partly** |
| STROBE 12a | Statistical methods | Statistical methods, including control of confounding | Methods, Covariates and matching; Statistical analysis; Table S4 (multiplicity families) | Reported |
| STROBE 12b |  | Subgroups and interactions | Methods, Part B (drug classes) and Statistical analysis (heterogeneity between eras). No interaction tests. | Reported |
| STROBE 12c |  | Missing data | Table 2 gives BMI recorded, race not recorded and ethnicity not recorded. The Methods do not say how missing values were handled. | **Partly** |
| STROBE 12d |  | Loss to follow-up | Methods, Statistical analysis (censoring after the last record) | Reported |
| STROBE 12e |  | Sensitivity analyses | Methods, Statistical analysis; Table S9a (definitions) | Reported |
| RECORD 12.1 |  | Investigators' access to the database population | Methods, Data source and study oversight (aggregate results only); Data availability | Reported |
| RECORD 12.2 |  | Data cleaning methods | Not described. The authors did no cleaning; harmonization by the platform is not described. | **Not reported** |
| RECORD 12.3 |  | Linkage methods and quality | No databases were linked | Not applicable |
| RECORD-PE 12.1.a |  | Methods used to check assumptions | Methods, Statistical analysis (proportionality test); Covariates and matching (SMD); Outcomes (control outcomes) | Reported |
| RECORD-PE 12.1.b |  | Justification for several designs, design features or analyses | Introduction, paragraph 3; Methods, Parts A to C | Reported |
| STROBE 13a | Participants | Numbers at each stage | Results, Parts A to C; Figure 1; Tables S5b, S7 and S9b. The number assessed for eligibility is not given. | **Partly** |
| STROBE 13b |  | Reasons for non-participation at each stage | Numbers before and after matching are given. The number of women removed by each eligibility criterion is not. | **Partly** |
| STROBE 13c |  | Flow diagram | Figure 1 | Reported |
| RECORD 13.1 |  | Selection of the population in detail, including filtering for data quality and availability | Methods, Eligibility in Parts B and C; Figure 1; Table S1; cohort definitions in Zenodo | Reported |
| STROBE 14a | Descriptive data | Characteristics of participants and information on exposures and confounders | Tables 2 and S3a (Part C). For Parts A and B only the balance after matching is given (Tables S3c and S5b). | **Partly** |
| STROBE 14b |  | Number of participants with missing data for each variable | Table 2 (BMI, race, ethnicity) for Part C only; for diagnoses, procedures and drugs a missing record cannot be told from absence | **Partly** |
| STROBE 14c |  | Summary of follow-up time | Not given for this study. The result files of the platform contain no follow-up time by group. | **Not reported** |
| STROBE 15 | Outcome data | Numbers of outcome events or summary measures over time | Tables 1, 3, S5, S7, S8 and S9b | Reported |
| STROBE 16a | Main results | Unadjusted and confounder-adjusted estimates with precision; which confounders and why | Matched hazard ratios with 95% CIs: Results; Tables 1, 3 and S5a; Figures 2 and 3. Covariates and their selection: Methods. Unmatched estimates are not reported. | **Partly** |
| STROBE 16b |  | Category boundaries for categorized continuous variables | No continuous variable was categorized | Not applicable |
| STROBE 16c |  | Absolute risks for a meaningful time period | Events and women at risk in Tables 3 and S7; Discussion, paragraph 2 (2.6% vs 1.9% for any cervical abnormality). Kaplan–Meier risks at fixed times are not reported. | **Partly** |
| STROBE 17 | Other analyses | Subgroups, interactions, sensitivity analyses | Results, Parts B and C; Tables S6, S8 and S9; Figure S1 | Reported |
| STROBE 18 | Key results | Key results with reference to the objectives | Discussion, paragraph 1 | Reported |
| STROBE 19 | Limitations | Sources of bias or imprecision; direction and magnitude | Discussion, Strengths and limitations; Table S8 (correction for later DMT initiation) | Reported |
| RECORD 19.1 |  | Implications of using data not collected for the research question | Strengths and limitations (codes without histology, care outside the network, first MS record, confounding by indication, suppressed counts). Missing covariate data, such as BMI, and changes in eligibility over time are not discussed. | **Partly** |
| RECORD-PE 19.1.a |  | How well the database captures the drug exposures | Strengths and limitations (care outside the network not seen; misclassified untreated women) | Reported |
| STROBE 20 | Interpretation | Cautious overall interpretation | Discussion; Conclusions | Reported |
| RECORD-PE 20.a |  | Confounding by indication or severity and selection of drugs | Strengths and limitations, paragraph 2 | Reported |
| STROBE 21 | Generalizability | External validity | Not discussed. The data source and networks are given in Methods. | **Not reported** |
| STROBE 22 | Funding | Source of funding and role of funders | Funding statement (sources). The role of the funders is not stated. | **Partly** |
| RECORD 22.1 |  | Access to protocol, raw data and code | Data availability; Code availability (Zenodo) | Reported |

### 2. TARGET (Part C, primary analysis)

Items 6 and 7 describe the same components, first for the target trial and then for its emulation.

| **Item** | **Topic** | **Recommendation (abbreviated)** | **Where reported** | **Status** |
| --- | --- | --- | --- | --- |
| 1a | Abstract | Emulation of a target trial with observational data; objectives; summary of the target trial | Title; Abstract, Objective and Methods. Not named as observational data; the comparison group, eligibility criteria and end of follow-up are not summarized. | **Partly** |
| 1b |  | Data sources | Title and Abstract, Background (TriNetX). The networks are named in Methods. | Reported |
| 1c |  | Key assumptions, methods, findings, conclusions | Abstract. Assumptions and matching are not named. | **Partly** |
| 2 | Introduction | Background and gap in knowledge | Introduction, paragraphs 1 and 2 | Reported |
| 3 |  | Causal question | Introduction, paragraph 3; Table S2 (causal contrast) | Reported |
| 4 |  | Why a target trial was emulated; trials that informed the design | Introduction, paragraphs 2 and 3. No randomized trial informed the design. | Reported |
| 5 | Data sources | Original purpose, type, location, setting and period of each source; linkage or pooling | Methods, Data source and study oversight (type, networks, run dates). Setting and original purpose are not described. | **Partly** |
| 6a | Target trial: specification | Eligibility criteria | Table S2, column "Target trial" | Reported |
| 6b |  | Treatment strategies | Table S2 | Reported |
| 6c |  | Random assignment; awareness of allocation | Table S2 (randomized at diagnosis). Awareness of the assigned strategy is not stated. | **Partly** |
| 6d |  | Start and end of follow-up | Table S2 (time zero; follow-up from the landmark) | Reported |
| 6e |  | Outcomes | Table S2 | Reported |
| 6f |  | Causal contrasts and effect measures | Table S2 (initial strategy, intention-to-treat type; Cox model) | Reported |
| 6g |  | Assumptions needed to identify each estimand | Not stated for the target trial | **Not reported** |
| 6h |  | Data analysis plan, including missing data | Table S2 (analysis). Missing data are not mentioned. | **Partly** |
| 7a | Target trial: emulation | Eligibility criteria as applied to the data | Table S2, column "Emulation in TriNetX"; Methods, Eligibility in Parts B and C; Table S1 | Reported |
| 7b |  | Treatment strategies as applied | Methods, Part C; Tables S1 and S2 | Reported |
| 7c |  | Assignment as applied | Methods, Part C and Covariates and matching; Table S2 | Reported |
| 7d |  | Start of follow-up relative to assignment; end of follow-up | Methods, Part C (classification to day 180, landmark at day 181 in both groups); Table S2 | Reported |
| 7e |  | Outcomes as applied | Methods, Outcomes; Tables S1 and S2 | Reported |
| 7f |  | Causal contrasts and effect measures as applied | Methods, Part C and Statistical analysis; Table S2 | Reported |
| 7g (i) |  | Assumptions, including those on baseline confounding | Methods, Covariates and matching (presumed causes); Strengths and limitations (confounding by indication). The assumptions are not listed formally. | **Partly** |
| 7g (ii) |  | Variables related to the assumptions | Methods, Covariates and matching; Tables 2 and S3 | Reported |
| 7h (i) |  | Analysis procedures and modeling assumptions, including missing data | Methods, Statistical analysis. Handling of missing data is not described. | **Partly** |
| 7h (ii) |  | Sensitivity analyses | Methods, Statistical analysis; Tables S8 and S9 | Reported |
| 8 | Results | Numbers assessed, eligible and assigned; flow diagram | Results, Part C; Figure 1. The number assessed for eligibility is not given. | **Partly** |
| 9 |  | Baseline characteristics by strategy | Tables 2 and S3 | Reported |
| 10 |  | Length of follow-up and reasons for its end | Not given. The result files of the platform contain no follow-up time by group. | **Not reported** |
| 11 |  | Missing data for each variable | Table 2 (BMI, race, ethnicity); for diagnoses, procedures and drugs a missing record cannot be told from absence | Reported |
| 12 |  | Outcome frequency by strategy | Tables 3 and S7 | Reported |
| 13 |  | Effect estimates with precision; absolute and relative measures | Results, Part C; Table 3 (hazard ratios). Absolute measures only as events and women at risk. | **Partly** |
| 14 |  | Sensitivity and additional analyses | Results, Part C; Tables S6, S8 and S9; Figure S1 | Reported |
| 15 | Discussion | Interpretation of key findings | Discussion | Reported |
| 16 |  | Limitations, differences from the target trial, plausibility of assumptions | Strengths and limitations; Table S2 | Reported |
| 17 | Other information | Ethics approval | Ethical considerations | Reported |
| 18 |  | Registration of the protocol | Strengths and limitations (not registered); Data availability (protocol with dated amendments) | Reported |
| 19 |  | Access to data, code and materials | Data availability; Code availability | Reported |
| 20 |  | Funding and role of the funders | Funding statement (sources). The role of the funders is not stated. | **Partly** |
| 21 |  | Conflicts of interest | Declaration of conflicting interest | Reported |
